# MIT MAESTRO Study Protocol and Biobank Development: A High-Dimensional, Multimodal Observational Study of Long COVID and Lyme Disease with Cross-Sectional and Longitudinal Assessments

**DOI:** 10.64898/2026.12.24.26371191

**Authors:** Yuri Kim, Paige Hansen Colburn, Sangmita Singh, Grace Loeser, Francisco J. Carrillo-Salinas, Marina Dixon, Jade Kuan, Brandon T. Lee, Evan Linton, Jyotsna Nair, Aanya Subramaniam, Margaret Arthur, Victoria Cortes Bastos, Qingying Feng, Eric Kernfeld, Amie Kitjasateanphun, Emily Knapp, Vanessa Krémer, Maya M. Krishnan, Hannah Lambert, Alexandra Livingston, Duanduan Ma, Katarzyna Kaczmarek Michaels, Gesmira Molla, George R. Nahass, Rachel Nguyen, Guido Pisani, Emelia von Saltza, Libby Schultz, Taylor Stewart, Niharika Wangikar, Austin Prather, Gabriel Varga, Linda Griffith, Mady Hornig, Tatiana Urman, Melissa Hunfalvay, Brian A. Joughin, Douglas A. Lauffenburger, Nasa Sinnott-Armstrong, Jamie Heywood, Beth Pollack, Catherine Ricciardi, Michal Caspi Tal

**Author notes:** Corresponding Author: Michal Caspi Tal, PhD, Department of Biological Engineering, Massachusetts Institute of Technology, Cambridge, MA, USA. Authors sharing a symbol contributed equally and detailed author contributions are listed below (Sangmita Singh, Grace Loeser, Francisco J. Carrillo-Salinas). Authors sharing a symbol contributed equally and detailed author contributions are listed below (Marina Dixon, Jade Kuan, Brandon T. Lee, Evan Linton, Jyotsna Nair, Aanya Subramaniam). Authors sharing a symbol contributed equally and detailed author contributions are listed below (Margaret Arthur, Victoria Cortes Bastos, Qingying Feng, Eric Kernfeld, Amie Kitjasateanphun, Emily Knapp, Vanessa Krémer, Maya M. Krishnan, Hannah Lambert, Alexandra Livingston, Duanduan Ma, Katarzyna Kaczmarek Michaels, Gesmira Molla, George R. Nahass, Rachel Nguyen, Guido Pisani, Emelia von Saltza, Libby Schultz, Taylor Stewart, Niharika Wangikar). Authors sharing a symbol contributed equally and detailed author contributions are listed below (Austin Prather, Gabriel Varga). Authors sharing a symbol contributed equally and detailed author contributions are listed below (Linda Griffith, Mady Hornig, Tatiana Urman). Authors sharing a symbol contributed equally and detailed author contributions are listed below (Melissa Hunfalvay, Brian A. Joughin, Douglas A. Lauffenburger, Nasa Sinnott-Armstrong). Authors sharing a symbol contributed equally and detailed author contributions are listed below (Jamie Heywood, Beth Pollack).

## Abstract

**Introduction:** Infection-associated chronic illnesses (IACI), including Long COVID and Long Lyme disease, cause overlapping, debilitating multisystem symptoms yet lack validated diagnostic tests, objective biomarkers, or effective treatments. Across complex chronic illnesses, lack of diagnostics and clinical trial failure stems from limited understanding of disease mechanisms, patient heterogeneity, and what to measure objectively. Sparse data exist on whether shared mechanistic subtypes span viral and bacterial triggers, how biological sex and endocrine context relate to non-recovery, and which objective features distinguish persistent illness from recovery.

**Methods and analysis:** The MIT MAESTRO study is a high-dimensional, multimodal observational cohort study and modular biobank combining cross-sectional comparative analysis with longitudinal follow-up. Baseline enrollment started in March 2023, recruiting individuals living with Long COVID, Long Lyme, Acute Lyme, Suspected Lyme and controls. The study involves an initial in-person visit, with follow-up at approximately 6 and 12 months, and repeat, longitudinal, in-person visits in a matched subset. Data are collected using validated and study-developed patient-reported outcome (PRO) instruments to record the subjective participant-centered experience, paired with quantifiable objective biometrics from computerized cognitive testing, eye tracking, electroencephalography, nailfold capillaroscopy and earpiece-based cerebral blood flow proxies before and after an orthostatic challenge, skin electrical impedance spectroscopy, and a modular biobanked collection spanning seven body sites for multi-omic profiling. Multi-omic profiling includes proteomics, metabolomics, transcriptomics, genomics, epigenomics, glycomics, steroidomics, and both autoantibody and pathogen-antibody profiling. Designed as a transparent companion resource to forthcoming MAESTRO data releases, this protocol documents the full study workflow for data collection, biobank architecture, and operational caveats to consider.

Objective features are assigned to one of 16 pre-defined mechanistic biological domains, with PROs held out, to quantify domain-level dysregulation relative to controls and explore cross-domain co-occurrence within shared or trigger-specific subgroups, alongside parallel unsupervised data dimension reduction and comparison to external reference datasets.

**Ethics and dissemination:** Approved by the MIT Committee on the Use of Humans as Experimental Subjects (COUHES; Institutional Review Board protocol 2110000484). Written electronic informed consent was obtained from all participants.

## Background and Study Rationale

Infection-associated chronic illnesses (IACI) represent a major global health challenge characterized by persistent, debilitating symptoms that endure long after an initial infectious trigger [1–3]. Lyme disease is diagnosed and treated in approximately 476,000 people annually in the United States [4]. Despite standard antibiotic treatment, an estimated 10% to 20% of patients develop persistent symptoms [5,6] (referred to in this protocol as Long Lyme, as distinguished below from stricter post-treatment Lyme disease syndrome [PTLDS] research definitions), including profound fatigue, chronic widespread pain, cognitive dysfunction, and, in a subset, orthostatic or autonomic symptoms [1,2,7]. The COVID-19 pandemic brought unprecedented visibility to long-term infection-associated sequelae, as a substantial proportion of individuals infected with SARS-CoV-2 develop Long COVID [8,9], with persistent neurological, autonomic, and cognitive symptoms [10]. In Long COVID and related complex chronic conditions such as myalgic encephalomyelitis/chronic fatigue syndrome (ME/CFS), disease burden skews strongly female, with women accounting for the majority of affected individuals and frequently experiencing greater illness severity than men.[11–13] Despite the severe public health and economic toll of Long COVID and related IACI,[14] there remain no validated diagnostic tests, objective biomarkers, or broadly effective treatments for IACI.

A fundamental barrier to developing effective therapies for complex chronic illnesses lies in disease understanding: even across illnesses that have far more research and funding allocated to them, approximately 90% of therapeutic candidates entering clinical trials fail to reach approval [15,16]. Most often this stems from lack of clinical efficacy when the biological target isn’t driving the human disease[16–18]. When biologically heterogeneous patients are grouped under a single symptom label, subcategories that carry different weights with respect to distinct biological mechanisms within an interconnected network are obscured. Biomarker-stratified trials achieve substantially higher clinical success [18]. While focused biological hypotheses offer one route to overcoming this bottleneck, the complexity and interconnectedness of the underlying biological mechanisms motivate a biologically informed, data-driven approach. The acquisition and distillation of deeply phenotyped human data, while accounting for the statistical challenges associated with high-dimensional data, can help determine what to measure objectively in patients to resolve complex syndromes into actionable biological subcategories.

Although clinical presentations of Long COVID and Long Lyme are remarkably similar, they follow distinct infectious triggers: a virus (SARS-CoV-2) and a bacterium (*Borrelia burgdorferi*), respectively. Originally named ***M***ucosal ***A***nd syst***E***mic ***S***ignatures ***T***riggered by ***R***esponses to infectious ***O***rganisms, the MIT MAESTRO study was designed to compare and contrast biological signatures across these two conditions through a high-dimensional, multimodal observational cohort study with a nested, cross-sectional comparative analysis and longitudinal follow-up. By evaluating cohorts across a spectrum of recovery (including Acute Lyme, Long Lyme, Long COVID, and controls), MAESTRO probes why some individuals fail to "bounce back" after infection and instead develop persistent, often disabling IACI.

Central to MAESTRO is a "no stone left unturned" philosophy reflected in a second expansion of the acronym: ***M***easure ***A***bsolutely ***E***verything, ***S***o ***T***ests can be ***R***eliable and ***O***bjective. Generating deeply phenotyped, multi-compartment human data at this scale is extraordinarily resource-intensive and requires sustained collaboration across clinicians, immunoengineers, neuroimmunologists, neuroscientists, molecular biologists, biostatisticians, population geneticists, computational biologists, novel alternative methods developers, technologists, and external partners who are building emerging measurement tools. This study protocol preserves a comprehensive record of how the MAESTRO clinical dataset and modular seven-body site biospecimen bank was built, documenting collection procedures, device deployments, operational caveats, and limitations so that current and future multidisciplinary teams can rigorously leverage this resource for IACI and a broader framework for a systems medicine approach to observational clinical research.

To align the study design with an observationally grounded, statistically tractable framework to characterize shared vs distinct mechanistic subtypes across infectious triggers of chronic illness (Lyme vs COVID), the cross-sectional discovery cohort investigates three primary aims, paired with a nested longitudinal objective:

- **Aim 1 (Quantitative Characterization):** Quantitatively characterize participants across in-person and remote biometrics (physiological, neurocognitive, and physical) and dimensionality-reduced biomolecular (multi-omic) profiles, and examine these objective metrics in the context of 16 pre-defined, literature-grounded mechanistic biological domains (Table 1) as well as parallel unsupervised clustering approaches of the objective metrics.
- **Aim 2 (Domain Dysregulation):** Test whether Long COVID and/or Long Lyme participants carry a higher frequency of individual dysregulated domains and a greater overall per-participant burden of dysregulated domains than controls (using 16-predefined domains and results of unsupervised clustering).
- **Aim 3 (Co-Occurrence and Subtypes):** Explore whether subsets of dysregulated mechanistic domains co-occur more frequently than expected from their individual marginal prevalences within the chronic IACI cohorts, and compare shared versus infectious trigger-specific subtypes across Long COVID and Long Lyme.
- **Nested Longitudinal (Illness Trajectories):** Characterize approximately 6- and 12-month symptom and functional trajectories across cohorts, and investigate immune predictors of illness trajectories.

**Table 1.** Sixteen Pre-Defined Mechanistic Biological Domains for Curated Dimensionality Reduction. All listed primary scoring features are anchored strictly to modalities collected or biospecimens banked in MAESTRO and are assigned to a single domain to prevent artificial cross-domain co-occurrence in Aim 3. All Olink Explore HT plasma assays listed were verified programmatically against the vendor’s published assay manifest (Olink Doc 1562, v2026-12-03, 5,416 assays). Patient-reported outcomes (PROs, including validated and study-developed questionnaires) are held out of primary domain scoring and re-linked in downstream stages. Biological bridges across domains are documented in companion analytical specifications without double-counting variables. ^a^Modality introduced mid-study, temporarily paused, affected by hardware or sensor discontinuation, optional, or available on an incomplete follow-up subset (analyzed within the exploratory scope). ^b^Staged biobank assay banked in MAESTRO. **Abbreviation**: Gene and protein symbols follow the HUGO Gene Nomenclature Committee (HGNC). AMA, anti-mitochondrial antibodies; ANA, antinuclear antibodies; B19, parvovirus B19; BAPGM, Bartonella alphaproteobacteria growth medium; Bb, Borrelia burgdorferi; BBB, blood-brain barrier; Bb-FLIP, Borrelia burgdorferi Fc-linked functional profiling; BCR, B-cell receptor; BMI, body mass index; BP, blood pressure; CBC, complete blood count; CCP, cyclic citrullinated peptide; cGAS-STING, cyclic GMP-AMP synthase-stimulator of interferon genes; CHIP, clonal hematopoiesis of indeterminate potential; CITE-seq, cellular indexing of transcriptomes and epitopes by sequencing; CMP, comprehensive metabolic panel; CMV, cytomegalovirus; CPT, cell preparation tube; CyTOF, cytometry by time of flight; DBP, diastolic blood pressure; ddPCR, droplet digital polymerase chain reaction; EBV, Epstein-Barr virus; ECM, extracellular matrix; EEG, electroencephalography; EIS, electrical impedance spectroscopy; ELISPOT, enzyme-linked immunospot; ERP, event-related potential; GlycA, glycoprotein acetyls; GPCOG, General Practitioner Assessment of Cognition; GPCR, G protein-coupled receptor; HLA, human leukocyte antigen; HPA, hypothalamic-pituitary-adrenal; HR, heart rate; HRV, heart rate variability; HSPC, hematopoietic stem and progenitor cell; HSV, herpes simplex virus; IEI, inborn errors of immunity; Ig, immunoglobulin; LTE4, leukotriene E4; MLR, monocyte-to-lymphocyte ratio; MMSE, Mini-Mental State Examination; MPV, mean platelet volume; mtDNA, mitochondrial DNA; NK, natural killer; NLR, neutrophil-to-lymphocyte ratio; NLT, NASA Lean Test; NMR, nuclear magnetic resonance; P. gingivalis, Porphyromonas gingivalis; PBMC, peripheral blood mononuclear cell; PGF2alpha, prostaglandin F2-alpha; PPG, photoplethysmogram; qEEG, quantitative EEG; qPCR, quantitative PCR; RNA-seq, RNA sequencing; SBP, systolic blood pressure; SCFA, short-chain fatty acid; SII, systemic immune-inflammation index; SpO2, peripheral capillary oxygen saturation; SSA/SSB, Sjogren’s syndrome-related antigens A/B; TCA, tricarboxylic acid; TCR, T-cell receptor; Treg, regulatory T cell; TRP, transient receptor potential; TTV, torque teno virus; vWF, von Willebrand factor; VZV, varicella-zoster virus; WGS, whole-genome sequencing; WHR, waist-to-hip ratio; XCI, X-chromosome inactivation; X-FLIP, commensal Fc-linked functional profiling.

| **Mechanistic Domain** | **Biological Scope** | **Key Biometric and Biomolecular Features** | **Selected References** |
|---|---|---|---|
| **1. Pathogen clearance and persistence** | Active microbial reservoirs, persistent non-viable pathogen antigens, latent herpesvirus or anellovirus reactivation, and host innate or humoral clearance modifiers. | *Borrelia*/*Bartonella*/*Babesia* ddPCR and BAPGM culture; plasma *Bb*-qPCR; urine Nanotrap antigen capture; Bb-FLIP IgG/IgA/IgM and Fc ratios; EBV, CMV, VZV, and HSV serology/qPCR; WGS *HLA*/*MBL2* and Olink MBL2; whole-blood viral transcripts; mucosal/smear pathogen screening<sup>a</sup>; staged peptidoglycan, spike, TTV/B19, and pneumococcal IgG/IgG2<sup>b</sup>. | Jutras et al., 2019 [23]; Peluso et al., 2024 [24]; Marques et al., 2026 [25] |
| **2. Immune self-tolerance and autoreactivity** | Loss of immune self-tolerance, proteome-wide and tissue-directed humoral autoreactivity, receptor-blocking autoantibodies, and functional antibody pathogenicity. | Proteome-wide human autoantibody arrays (HuProt, ImmunoINSIGHTS, Infinity Bio)<sup>b</sup>; ANA, SSA/SSB, antiphospholipid (anti-cardiolipin, anti-APOH), AMA, anti-ADAMTS13, anti-CD320, and anti-FOLR1 autoantibodies<sup>b</sup>; murine passive IgG transfer<sup>b</sup>; staged functional GPCR and anti-CCP assays<sup>b</sup>. | Bodansky et al., 2023 [26]; de Sá et al., 2026 [27]; Chandra et al., 2010 [28] |
| **3. Innate inflammatory activation & regulation** | Sustained cytokine and complement signaling, cGAS-STING activation, emergency myelopoiesis, clonal hematopoiesis, and inflammatory biological aging. | Olink/Eve plasma cytokines, chemokines (including CCL19, CXCL9), and complement not assigned to another domain, SERPING1, CLU, IL1R2, and S100A12; NMR GlycA; CBC leukocyte ratios (NLR, MLR, SII); CyTOF myeloid compartment; whole-blood innate/cGAS-STING/*GZMK*/*S100A8*/*S100A9* transcripts; WGS complement (*CFH*, *CFI*)/CHIP loci; DNA methylation and IgG glycan clocks; staged plasma GZMK and calprotectin<sup>b</sup>. | Cheong et al., 2023 [29]; Cervia-Hasler et al., 2024 [30]; Aucott et al., 2016 [31] |
| **4. Type 2 and mast cell responses** | Type 2 immune skewing, IgE sensitization, mast cell mediator release, tryptase genetics, and neuroimmune TRP ion-channel priming. | Pathogen-, commensal-, and antigen-specific IgE isotypes (including Bb-FLIP and X-FLIP IgE); Olink/Eve plasma Type 2/mast-cell proteins (FCER1A, IL4, IL5, IL13, IL33, IL3, IL9, IL9R, TPSAB1); WGS *TPSAB1*, *BLOC1S1*, and *TRP* loci; urinary mast cell mediators (N-methylhistamine, 11-beta-PGF2alpha, LTE4)<sup>b</sup>; staged *TPSAB1*/*KIT* ddPCR and Hoxb8 assay<sup>b</sup>. | Valent et al., 2012 [32]; Perner et al., 2020 [33]; Lyons, 2025 [34] |
| **5. Cellular immune competence** | Lymphocyte exhaustion, senescence, CD38 and CCL5-CCR5 activation, natural killer cytotoxicity, regulatory T-cell stability, adaptive repertoire diversity, and immune checkpoints. | CyTOF T-cell, cytotoxic CD4+, Treg, and NK subsets (including CD38 and CCR5, with CyNET centrality); Olink plasma checkpoints/activation (PDCD1, CD274, LAG3, HAVCR2, LGALS9, SIRPA, SPN [CD43], CCL5, CD38); whole-blood exhaustion/checkpoint transcripts (*TOX*, *SLAMF6*, *FOXP3*, *CD47*, *CCR5*) and TRUST4 repertoire; WGS IEI/*PRF1* loci; CITE-seq, ELISPOT, TCR/BCR sequencing, and NK/Treg functional assays<sup>b</sup>. | Baraniuk et al., 2024 [35]; Aid et al., 2026 [36]; Girgis et al., 2025 [37] |
| **6. Microvascular and endothelial function** | Peripheral capillary structural remodeling, orthostatic microvascular reactivity, endothelial activation signaling, and distal tissue oxygenation. | Pre- and post-NLT still nailfold capillaroscopy (density, length, dilation, tortuosity, microhemorrhages)<sup>a</sup>; minute-by-minute NLT fingertip SpO<sub>2</sub>; Olink plasma endothelial activation proteins (EDN1, ANGPT2, VCAM1, ICAM1, THBD, ESM1, OSM). | Haffke et al., 2022 [38]; Osiaevi et al., 2023 [39]; Gotelli et al., 2025 [40] |
| **7. Hemostasis and thrombo-inflammatory balance** | Coagulation activation, fibrinolytic resistance, vWF-ADAMTS13 and SERPIN imbalance, megakaryocyte-platelet dynamics, and whole-blood rheology. | Plasma clotting and microclot assays; Olink coagulation/fibrinolytic proteome (vWF, ADAMTS13, SERPINA5/C1/E1/F2, FGA, FGG); WGS/RNA-seq *ADAMTS13*; calculated whole-blood viscosity (CBC hematocrit, CMP total protein); CBC platelet count/MPV; peripheral blood smear erythrocyte morphology<sup>b</sup>; CD34+ HSPC megakaryocyte/proplatelet assays<sup>b</sup>; staged CPT-citrate plasma ADAMTS13 activity<sup>b</sup>. | Fogarty et al., 2021 [41]; Prasannan et al., 2022 [42]; Ryu et al., 2024 [43] |
| **8. Autonomic regulation** | Orthostatic hemodynamic stability, baroreflex and sympathetic-parasympathetic balance, carotid perfusion dynamics, and vagal autonomic control. | 10-minute NLT minute-by-minute HR, SBP, DBP, pulse pressure, pedal pulse, early termination due to symptoms, and clinician-observed autonomic signs; 2-minute orthostatic HR and BP; WAVi PPG HRV<sup>a</sup>; Lumia earpiece Flow Index and Heart Rate (1 Hz) across NLT<sup>a</sup>. | Lee et al., 2020 [44]; van Campen et al., 2020 [45]; Novak et al., 2024 [46] |
| **9. Mitochondrial and cellular bioenergetics** | Intracellular energy metabolism, oxidative phosphorylation, mitochondrial quality control, autophagy and mitophagy pathways, and skeletal-muscle exertional reserve. | NMR/Broad glycolysis, TCA, ketone, and acylcarnitine metabolites (lactate, pyruvate, alanine, citrate); Olink plasma GDF15 and ATG13; whole-blood autophagy/mitophagy/mtRNA transcripts (*ATG13*, *PINK1*, *BNIP3*, *IRGM*, *DAP3*); WGS mtDNA and autophagy loci; bilateral handgrip strength; paired D9 mitochondrial RNA-protein coupling; live-PBMC galactose-vs.-glucose stress assays<sup>b</sup>. | Germain et al., 2022 [47]; Appelman et al., 2024 [48]; Fitzgerald et al., 2021 [49] |
| **10. Neurocognitive and neuroimmune regulation** | Oculomotor tracking, electrophysiological processing speed, objective neurocognitive trajectories, astroglial and neuronal injury signaling, and blood-brain barrier integrity. | RightEye oculomotor tracking and reaction time; WAVi 19-channel EEG/ERP (qEEG, oddball paradigm [P300], Flanker, Trails A/B); BrainCheck baseline and post-visit change<sup>a</sup>; MMSE, GPCOG, and neurological exam findings; Olink plasma neuro-glial/BBB proteins (GFAP, NEFL, CHI3L1, SOX9, total MAPT, PDGFRB); kynurenine metabolites; staged p-tau217/181<sup>b</sup>. | Cysique et al., 2023 [50]; Greene et al., 2024 [51]; Hampshire et al., 2024 [52] |
| **11. Epithelial barrier integrity** | Oral, intestinal, and cutaneous epithelial barrier integrity, cutaneous antimicrobial secretoglobins, and systemic microbial translocation signaling. | Salivary hemoglobin; Olink plasma barrier/translocation proteins (LBP, CD14, FABP2, OCLN, TFF2, MIF; commercial zonulin ELISA excluded [53]); Nevisense forearm skin EIS<sup>a</sup>; Macroduct sweat SCGB1D2 proteomics<sup>a,b</sup>; WGS *SCGB1D2* and *FLG* loci; staged plasma beta-glucan and salivary SERPINB13<sup>b</sup>. | Strausz et al., 2024 [54]; Rinaldi et al., 2021 [55]; Giron et al., 2022 [56] |
| **12. Microbiome and commensal tolerance** | Multi-site mucosal microbial composition, short-chain fatty acid metabolic capacity, and mucosal or systemic humoral tolerance to commensal flora. | Salivary and plasma X-FLIP anti-commensal IgG/IgA/IgM profiling; four-site mucosal shotgun metagenomics (saliva, throat, buffered vaginal, and rectal swabs)<sup>a,b</sup>; staged plasma SCFAs, anti-flagellin/anti-*Roseburia*, anti-*P. gingivalis*, and anti-gluten antibodies<sup>b</sup>. | Vogl et al., 2022 [57]; Guo et al., 2023 [58]; Morrissette et al., 2020 [59] |
| **13. Connective tissue and extracellular matrix** | Generalized joint hypermobility, extracellular matrix structural architecture, and matrix metalloproteinase or protease-driven collagen remodeling. | Hypermobility assessments; Olink plasma ECM proteases (MMP9, ADAMTS4, ADAMTSL2, KLK15); whole-blood *ADAM10*/*ADAM17*/*ADAMTS5*/*LRRC15* transcripts; WGS collagen, *KLK15*, and ECM loci; staged urine MMP-9, plasma LRRC15, and collagen/elastin neo-epitopes<sup>b</sup>. | Malfait et al., 2017 [60]; Eccles et al., 2024 [61]; Hu et al., 2001 [62] |
| **14. Circadian and neuroendocrine regulation** | Diurnal molecular phase alignment, hypothalamic-pituitary-adrenal steroid dynamics, hormone-binding serpins, and objective circadian timing. | Exact blood-draw timestamp and time since waking; single-sample plasma proteome and whole-blood transcriptome circadian phase estimates (reserved clock feature sets); plasma and urinary HPA steroidomics (cortisol, cortisone, precursor ratios); Olink plasma SERPINA6 and SERPINA7; time-stamped oral temperature; staged thyroid panel<sup>b</sup>. | Laing et al., 2017 [63]; Specht et al., 2024 [64]; Klein et al., 2023 [65] |
| **15. Sex-associated immune, endocrine, and gynecologic biology** | Sex steroid profiles, hormone-related immune variation, perimenopausal and hormone-receptor shifts, X-linked immune architecture, and reproductive-tract biology. | Plasma and urinary sex steroidomics (estrogens, progesterone, androgens); menstrual-cycle and menopausal status; WGS X-linked immune/XCI-escape and hormone-receptor loci; whole-blood *ESR1*/*ESR2*/*PGR*/*AR* transcripts; dry vaginal swab mucosal proteomics<sup>a,b</sup>. | Schmalenberger et al., 2021 [66]; Shah et al., 2025 [67]; Riishede et al., 2026 [68] |
| **16. Systemic metabolism and nutrient homeostasis** | Micronutrient handling, receptor-mediated nutrient uptake, one-carbon methylation genetics, lipoprotein transport and clearance, and systemic metabolic homeostasis. | WGS one-carbon, choline, and lipid loci (*MTHFR*, *MTRR*, *COMT*, *PEMT*, *APOE*, *CETP*, *PON1*, *GLO1*, *CD320*, *FOLR1*); NMR lipoprotein subclasses, ApoA-I/ApoB, fatty acids, and 8 blood amino acids (alanine scored in Domain 9); Olink plasma carriers/transfer proteins (GC, TCN2, FOLR1, TF, TTR, RBP4, APOE/D/H, LCAT, PLTP, PON1, GLO1); CBC hemoglobin and red-cell indices (excluding hematocrit); CMP chemistries (excluding total protein); BMI and WHR<sup>a</sup>; staged vitamin/mineral panel, ceruloplasmin/copper, and PON1 activity<sup>b</sup>. | Fischer et al., 2010 [69]; Hanson et al., 2024 [70]; Pluvinage et al., 2024 [71] |

## Study Framework and Exploratory Opportunities

MAESTRO dimensionality reduction uses a quantifiable framework of 16 mechanistic biological domains (Table 1) vs unsupervised clustering approaches. Within the 16 mechanistic domains, an objective biometric or biomolecular feature is assigned to only one domain, patient-reported outcomes (PROs) are held out, and each participant receives a continuous score for every domain. This method of characterization enables two testable observational questions: which domains are dysregulated more often in Long COVID and/or Long Lyme than in controls (Aim 2), and which dysregulated domains co-occur, and whether those patterns are shared or trigger-specific (Aim 3).

A central obstacle across Long COVID, Long Lyme, and other IACI is that overlapping downstream clinical presentations (including fatigue, post-exertional malaise [PEM]; cognitive dysfunction often described by patients as "brain fog"; orthostatic intolerance; widespread pain; paresthesias; headaches; gastrointestinal [GI] dysmotility or other GI issues; non-restorative sleep; environmental, chemical and food sensitivities; and genitourinary symptoms) [6,19,20] may arise from distinct upstream biological bottlenecks that cannot be separated on the basis of symptom reports and routine single-analyte clinical laboratory tests alone [21,22] (for example, persistent microbial antigen burden versus immune autoreactivity or mast cell activation, or bioenergetic impairment versus micronutrient or neuroendocrine deficits). MAESTRO was built as an observational, hypothesis-generating resource anchored around participant-level mechanistic deconvolution across four nested measurement scales: a) Participant Experience (PROs and clinical history); b) In-Person and Remote Biometrics; c) a modular Biobank spanning seven body sites; and d) High-Dimensional Multi-Omics (Figure 1). This dataset and biobank enable high-value exploratory opportunities for hypothesis generation, including:

- **Deeply Multimodal Objective Biometric Profiling:** By pairing emerging noninvasive biometrics with deep multi-omic profiling across 16 interconnected mechanistic domains (Table 1, Figure 2), alongside parallel unsupervised data-driven clusters, MAESTRO enables investigators to ask which accessible objective metrics capture underlying biological signatures, whether clinically similar participants carry different weights on distinct biological mechanisms, and to what extent biological subcategories are shared across or specific to the triggering pathogen.
- **Unmasking Dynamic Physiology With Orthostatic Challenge:** Resting cross-sectional measurements are often masked by wide interindividual variability. Anchoring paired microvascular imaging, continuous Lumia earpiece cerebral blood-flow proxies, and minute-by-minute hemodynamics around the 10-minute NASA Lean Test (NLT) perturbation reveals dynamic physiological shifts within an individual induced by an orthostatic challenge providing another method of dimensionality reduction.
- **Exploring Multi-Compartment Coupling Across Body Systems:** Simultaneous biosampling across blood, saliva, throat, urine, sweat, vaginal, and rectal compartments enables cross-system exploration of how immune, vascular, barrier, neural, microbial, and metabolic domains co-occur across interconnected biological systems, generating potential mechanistic targets for future validation.
- **Contextualizing Biological and Environmental Modifiers:** Intentional female-predominant, age-stratified recruitment paired with endocrine profiling, biological aging clocks, immune aging features, medication logs, a subset of related or cohabiting participants, and longitudinal follow-up enables targeted, stratified exploration of how sex, endocrine context, active treatments, shared environments, and illness duration relate to biological signatures and illness trajectories.

**Figure 1.**
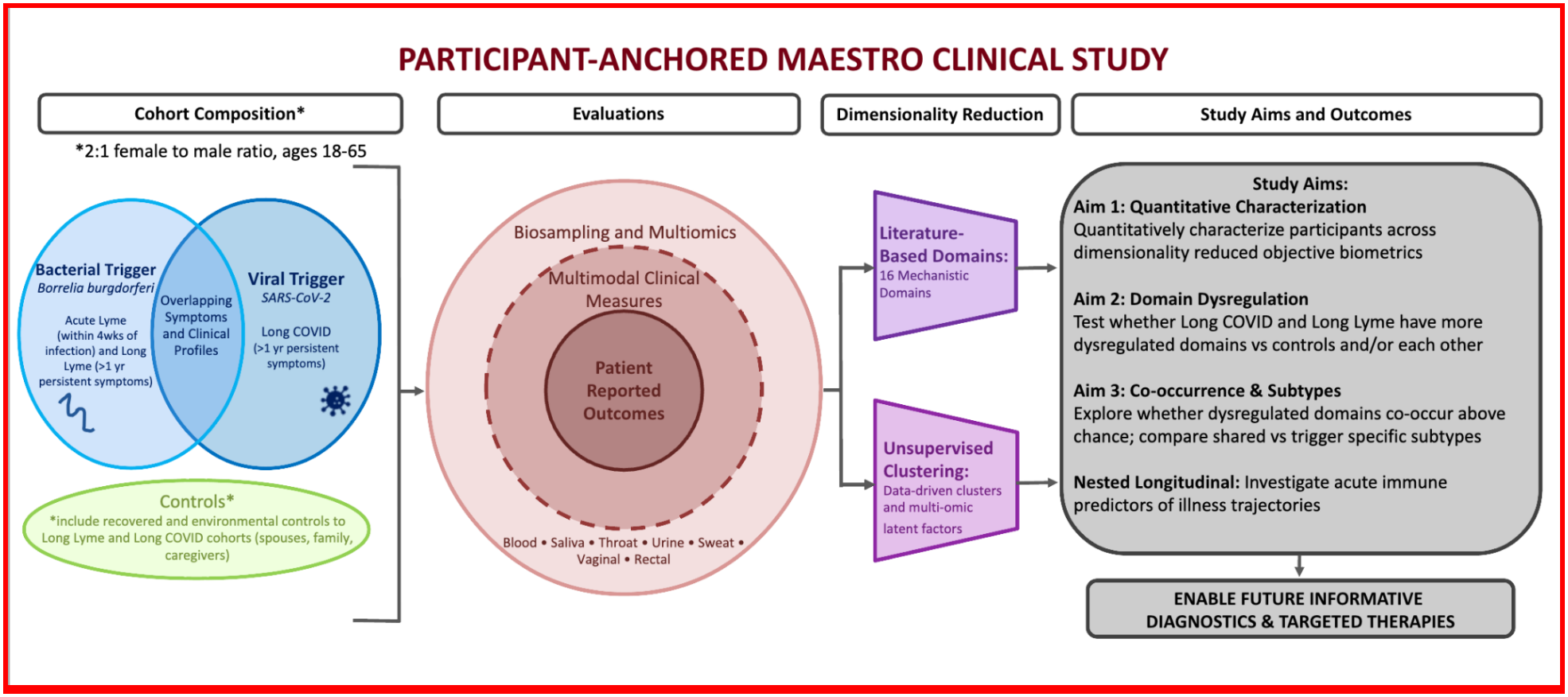
A Systems Medicine Framework of the Participant-anchored MIT MAESTRO Clinical Study. Distinct viral (SARS-CoV-2) and bacterial (*Borrelia burgdorferi*) triggers converge on overlapping, commonly reported multisystem clinical phenotypes, although routine clinical tests frequently fall within conventional reference intervals. The MIT MAESTRO clinical study compares and contrasts infection-associated chronic illness cohorts by anchoring participant metrics across three nested measurement scales (Participant Experience captured through PROs, Objective Biometrics captured both through in person and remote Multimodal Clinical Measures, and through Biosampling from seven body sites with High-Dimensional Multi-Omics Profiling) within the same individual and applies two parallel dimensionality-reduction funnels (an Unsupervised Funnel generating data-driven clusters and Curated Funnel scoring 16 literature-based mechanistic biological domains). Objective biometric clinical measures and multi-omic profiles will be used to quantitatively characterize each participant within these mechanistic domains and parallel data-driven clusters (Aim 1), test whether Long COVID and/or Long Lyme cohorts carry a higher frequency of individual dysregulated domains and greater overall per-participant dysregulation burden than controls (Aim 2), and explore whether dysregulated domains co-occur more frequently than expected within the chronic IACI cohorts (Aim 3). In parallel, a nested longitudinal track characterizes approximately 6- and 12-month symptom and functional trajectories across cohorts and investigates immune predictors of illness trajectories.

**Figure 2.**
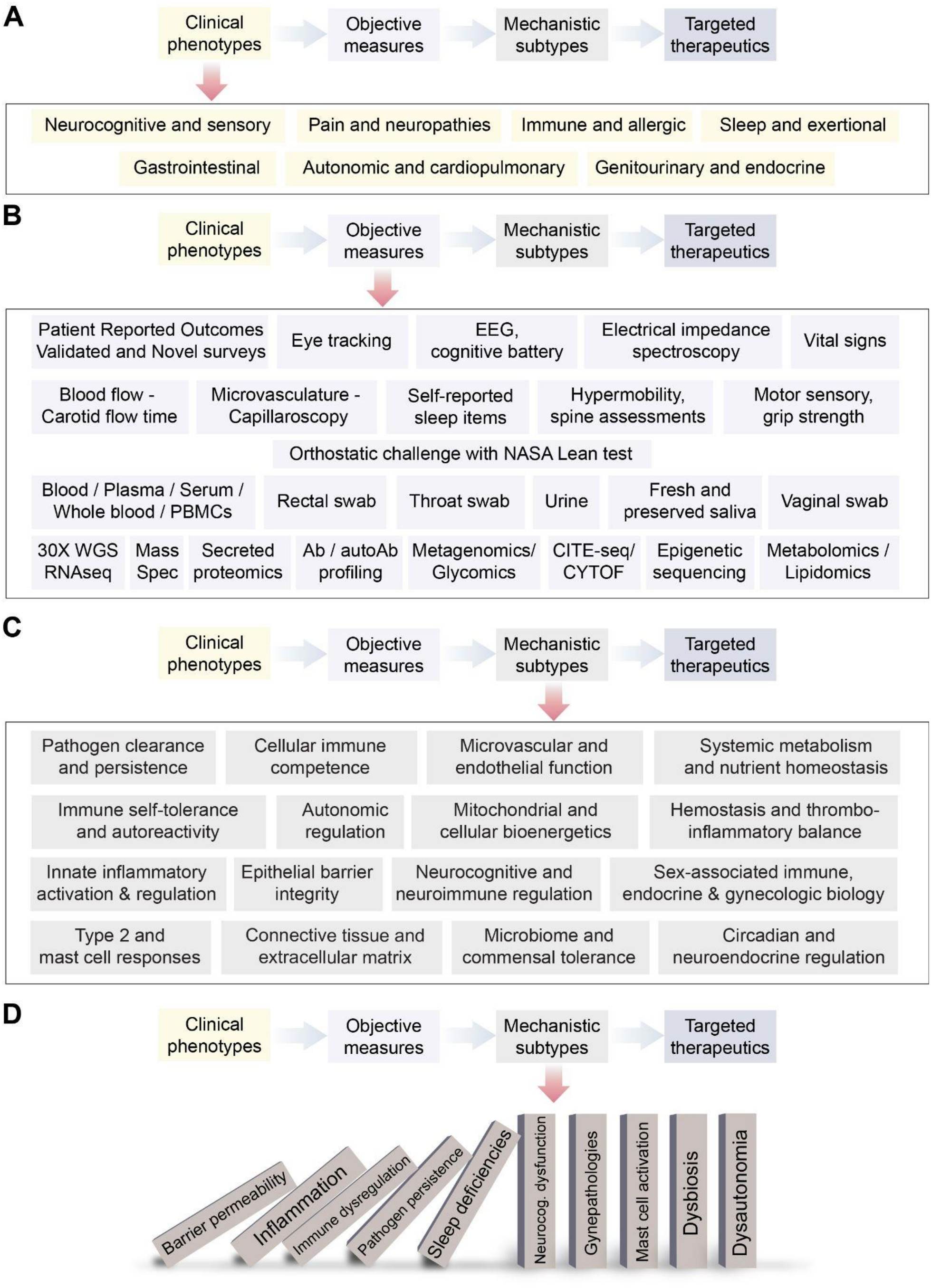
MAESTRO Study Measures, Sixteen Mechanistic Biological Domains, and Conceptual Multi-System Working Model. (A) Clinical phenotypes comprising symptom categories evaluated across the MAESTRO study. (B) Patient-reported outcomes, in-person and remote biometrics, and seven-site biospecimen profiling provide high-dimensional multimodal data across MAESTRO study visits and multi-omic layers. (C) The 16 locked neutral mechanistic biological domains (matching Table 1) evaluated for domain-level dysregulation and cross-domain co-occurrence. (D) Conceptual working model illustrating hypothesized cross-system interplay across biological domains to be tested in future mechanistic or interventional studies rather than inferred causally from cross-sectional associations alone. **Abbreviations:** Ab, antibody; autoAb, autoantibody; BBB, blood-brain barrier; CITE-seq, cellular indexing of transcriptomes and epitopes by sequencing; CyTOF, cytometry by time of flight; EEG, electroencephalography; GI, gastrointestinal; IACI, infection-associated chronic illnesses; Mass Spec, mass spectrometry; PBMCs, peripheral blood mononuclear cells; PEM, post-exertional malaise; RNA-seq, RNA sequencing; 30x WGS, whole-genome sequencing at approximately 30x coverage.

## Study Design

### Overview

This study employs a high-dimensional, multimodal, observational, longitudinal cohort design with an integrated cross-sectional comparative analysis. Eligible participants were invited to a one-day, in-person study visit at MIT for baseline assessments. Participants were invited to complete follow-up surveys at approximately 6 and 12 months after their baseline visit. The surveys captured their current symptoms, changes in medications and other treatments, and other significant changes in health since the previous assessment. Selected surveys were repeated to assess changes in symptoms and functioning over time. Participants were also invited to a virtual interview to discuss their health and illness course in greater detail with the study team (Figure 3).

**Figure 3.**
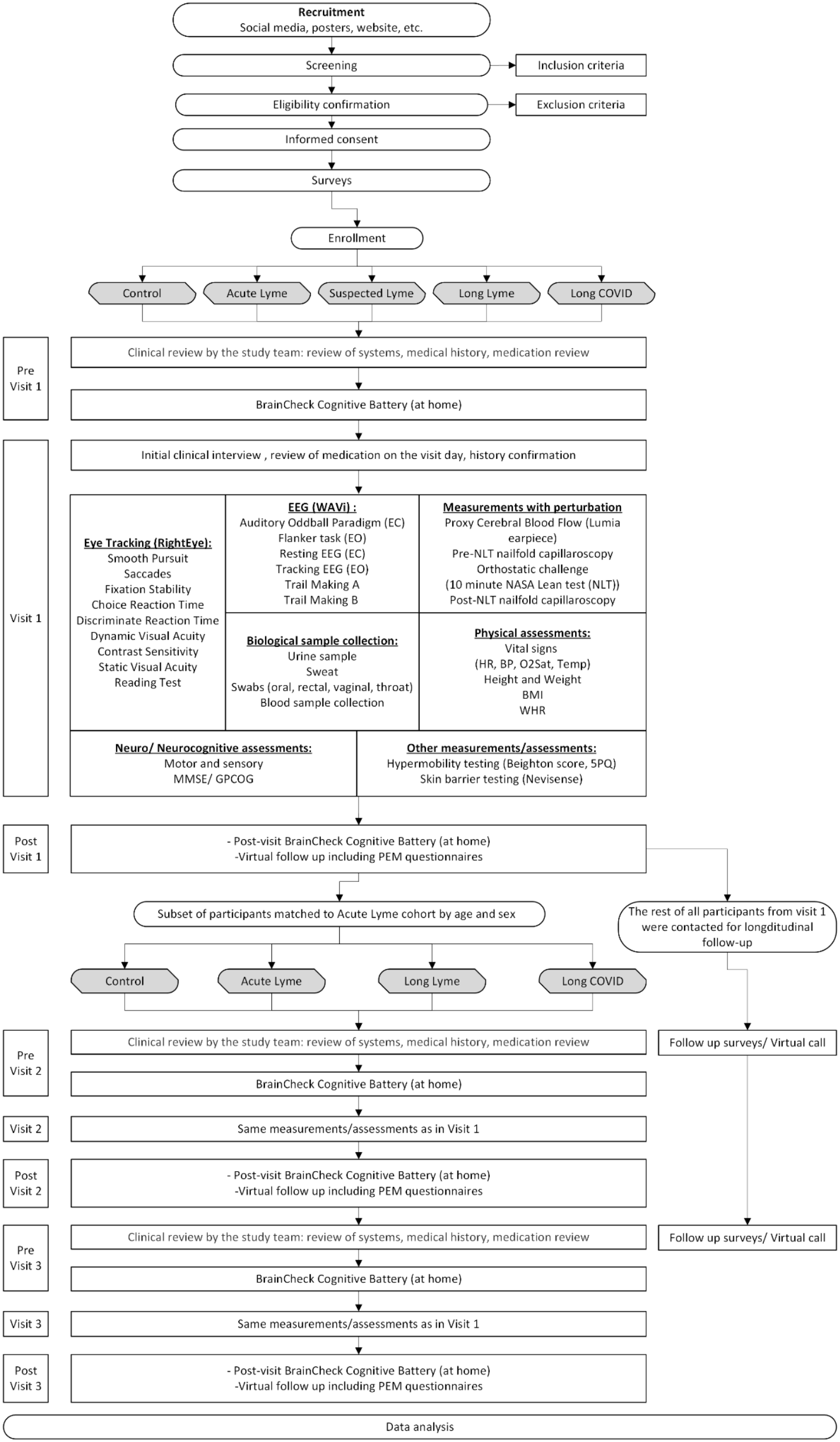
MAESTRO Study Design. Overview of recruitment, eligibility screening, baseline procedures, and longitudinal follow-up at approximately 6 and 12 months. **Abbreviations**: 5PQ -five-part questionnaire for joint hypermobility; BMI - body mass index; BP - blood pressure; EC - eyes closed; EEG - electroencephalography; EO - eyes open; GPCOG - General Practitioner Assessment of Cognition; HR - heart rate; MMSE - Mini-Mental State Examination; NLT - NASA Lean Test; O_2_Sat - oxygen saturation; PEM - post-exertional malaise; WHR - waist-to-hip ratio.

A small subset of participants was invited to return for in-person follow-up visits. Selection was based on matching to participants in the Acute Lyme (AL) cohort by age and sex. The same baseline measurements (excluding sweat collection) were repeated to examine whether changes in PROs correspond to changes in objective measures. A subsequent protocol amendment approved an essential grace period for follow-ups to occur: no earlier than 1 month prior but no later than 3.5 months after each target date. This extended window accommodated travel requirements and limitations related to participants’ illness severity and fluctuations that may make it difficult for participants to attend near the target date (Figure 3, Table 2).

**Table 2.** Master MAESTRO Study Overview Per Visit.

| **Procedure / Measure** | **Visit 1<br>Baseline** | **Visit 2<br>6-Month** | **Visit 3<br>12-Month** |
|---|---|---|---|
| Eligibility Screening | ● |  |  |
| Informed Consent | ● | ● | ● |
| Registration & Demographics | ● |  |  |
| **SELF-REPORT SURVEYS (PROs)** |  |  |  |
| Past Medical History | ● |  |  |
| Current Symptoms & Core Validated PROs (Supplemental Table 1) | ● | ● | ● |
| Mid-Study Added Surveys (COMPASS-31, FUNCAP-27) | ◐ | ● | ● |
| COVID-19 Vaccine, Exposure & Illness Details History | ● |  |  |
| Tick Exposure and Lyme Disease Details Survey | ● |  |  |
| Longitudinal Follow-Up Surveys |  | ◐ | ◐ |
| **COGNITION & NEUROPHYSIOLOGY** |  |  |  |
| Cognitive Test Battery (BrainCheck) | ● | ○ | ○ |
| Eye-Tracking Test (RightEye) | ● | ○ | ○ |
| Electroencephalogram (EEG) (WAVi) | ● | ○ | ○ |
| **PHYSICAL & CLINICAL ASSESSMENTS & CLINICAL INTERVIEW** |  |  |  |
| Vital Signs, Height, Weight, BMI & WHR | ● / ◐<sup>a</sup> | ○ | ○ |
| Physiological & Neurological Assessment | ●<sup>b</sup> | ○ | ○ |
| Hypermobility Assessments (Beighton Score, 5PQ) – Optional | ●<sup>c</sup> | ○ | ○ |
| Clinical Interview | ● | ● | ● |
| **AUTONOMIC FUNCTION / MICROVASCULAR ASSESSMENTS – Optional** |  |  |  |
| Capillaroscopy (Pre and Post Orthostatic Challenge Test) | ◐ | ○ | ○ |
| Orthostatic Challenge / Passive Stand Test (10-Minute NLT) | ● | ○ | ○ |
| Proxy Cerebral Blood Flow (Lumia Earpiece) | ◐ | ○ | ○ |
| **SKIN BARRIER INTEGRITY ASSESSMENT – Optional** |  |  |  |
| Skin Barrier Assessment (Nevisense) | ◐<sup>d</sup> | ○ | ○ |
| **BIOSPECIMEN COLLECTION – Optional except blood and urine sample** |  |  |  |
| Sweat (Macroduct Advanced, optional) | ◐ |  |  |
| Saliva (Salivette, OraSure) | ● | ○ | ○ |
| Throat Swab | ● | ○ | ○ |
| Urine | ● | ○ | ○ |
| Vaginal Swabs | ● | ○ | ○ |
| Rectal Swab | ◐ | ○ | ○ |
| Blood Draw | ● | ○ | ○ |

a. Waist-to-Hip Ratio (WHR) was added as a midway amendment; therefore, it was not collected for earlier participants.
b. Grip strength, cranial nerve assessment, MMSE, and GPCOG neurological assessments were added as an early amendment, and therefore completed for most participants across all cohorts.
c. Beighton score and 5PQ were added as an early amendment, and therefore completed for most participants across all cohorts.
d. Skin Barrier Assessment (Nevisense) was temporarily paused (July–October 2025), then resumed following protocol review, but was otherwise completed for most participants across all cohorts.
● = offered to full eligible baseline cohort (or all eligible remote longitudinal follow-ups at Visits 2 and 3);
◐ = introduced or paused via mid-study protocol amendment (offered to partial baseline cohort);
○ = offered to a subset of the matched longitudinal cohort at Visits 2 and 3 (including BrainCheck at Visits 2 and 3). Participants were allowed to decline optional assessments or biospecimens (further details in Study Challenges and Limitations, Table 4).
**Abbreviations**: 5PQ, Five-Part Questionnaire; BMI, Body Mass Index; COMPASS-31, Composite Autonomic Symptom Score-31; EEG, electroencephalogram; FUNCAP-27, Functional Capacity Questionnaire-27; GPCOG, General Practitioner Assessment of Cognition; MMSE, Mini-Mental State Examination; NLT, NASA Lean Test; PROs, patient-reported outcomes; WHR, waist-to-hip ratio.

Baseline enrollment ran from March 2023 through April 2026 and enrolled 213 adult participants (67 controls, the majority of whom had recovered from prior COVID-19 and/or Lyme disease; 16 Acute Lyme, 5 Suspected Lyme, 63 Long Lyme, and 62 Long COVID). Recruitment targeted approximately 60 participants per arm across four age bands (18 to 28, 29 to 41, 42 to 55, and 56 to 65 years), intentionally targeting an approximately 2:1 female-to-male ratio to reflect the female predominance of IACI.

The longitudinal follow-up component was introduced via protocol amendment in March 2024, one year after baseline enrollment began. As a result, longitudinal follow-up was not available to early-enrolled participants whose assessment windows had already elapsed prior to amendment approval, as detailed in Table 4 (Study Challenges and Limitations). All longitudinal follow-ups are scheduled for completion by July 2027. Figure 4 illustrates the timing and integration of PROs, clinical and physiological assessments, neurocognitive testing, and biospecimen collection across baseline and follow-up.

**Figure 4.**
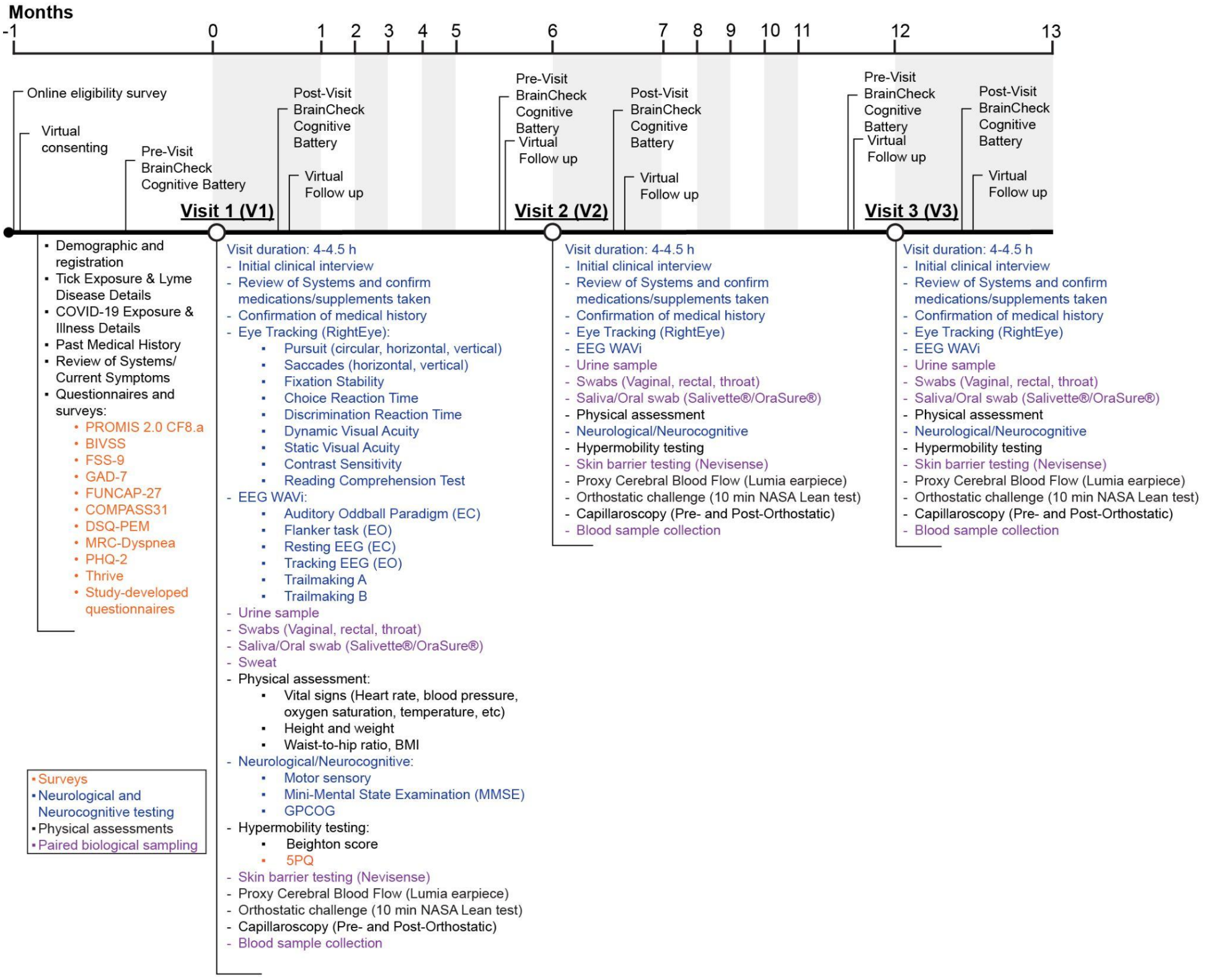
MAESTRO Study Flowchart. Overview of baseline assessments and follow-up procedures at approximately 6 and 12 months, including pre-visit and post-visit procedures. Repeat in-person assessments were performed in a selected subset. Availability of individual assessments varied with protocol amendments and optional participation. **Abbreviations**: 5PQ - five-part questionnaire for joint hypermobility; BIVSS - Brain Injury Vision Symptom Survey; BMI - body mass index; CF - cognitive function; COMPASS-31 - Composite Autonomic Symptom Score-31; DSQ-PEM - DePaul Symptom Questionnaire-Post-Exertional Malaise; EC - eyes closed; EEG - electroencephalography; EO - eyes open; ERP - event-related potential; FSS-9 - Fatigue Severity Scale-9 items; FUNCAP-27 - Functional Capacity Questionnaire-27 items; GAD-7 - Generalized Anxiety Disorder-7; GPCOG - General Practitioner Assessment of Cognition; MMSE - Mini-Mental State Examination; MRC - Medical Research Council; PHQ-2 - Patient Health Questionnaire-2; PROMIS - Patient-Reported Outcomes Measurement Information System; V1-V3 - visits 1-3.

### Setting

All in-person study visits (from baseline to longitudinal visits) occur at the MIT Center for Clinical and Translational Research (CCTR) in Cambridge, MA. Other follow up calls were conducted virtually. The MIT CCTR is a university-based clinical research center not affiliated with a hospital. For this reason, visit planning and screening include consideration of participants’ ability to safely tolerate the approximately 4-4.5 hour visit and study procedures within the clinical resources available at the facility.

Considering the importance of minimizing infection exposure, the study protocol implemented an enhanced infection-prevention environment to mitigate potential risk of infection exposure. Alongside adhering to standard clinical precautions, environmental safety considerations included the use of CO_2_ monitoring as a proxy for air exchange. Before the first participant was enrolled, the study team measured indoor CO_2_ in the clinical rooms and verified that levels remained below 600 parts per million (ppm) (comparable to outdoor air) with up to eight people present. This number of people in one of the clinical study rooms was never exceeded during a study visit. Research staff also continued to accommodate participant preferences for masking to support and maintain a protective environment even after institutional masking requirements ended.

## Participant Selection

Interested participants signed up for an initial screening survey via REDCap (Research Electronic Data Capture).

### General Inclusion Criteria

Participants satisfied the initial eligibility criteria in the MAESTRO study if they met several general requirements designed to ensure data reliability and safety during the approximately 4- to 4.5-hour, in-person assessments. Eligibility required participants to be between the ages of 18 and 65 years old and to demonstrate the ability to complete all components of study visits, communications, surveys, and assessments in English. Additionally, individuals were required to be willing and able to travel to the MIT CCTR for a comprehensive in-person visit.

### General Exclusion Criteria

Participants were excluded if they presented with conditions that could confound neurological, visual, or cognitive data collection, including severe visual impairments and ocular abnormalities (e.g., a severe tropia or phoria, severe cataracts or nystagmus, severe eyelash impediments), profound vision loss, neurological/movement disorders such as multiple sclerosis, Alzheimer’s disease, or Parkinson’s disease.

A history of concussion was initially an exclusion criterion because prior concussion can sometimes affect performance on the neurocognitive assessments, such as the eye tracking test we employed (RightEye) [72], including altered saccades performance among individuals with a history of concussion compared with age-matched norms. During screening, the study team encountered individuals who reported falls and subsequent concussions after Lyme disease onset. Some participants also reported difficulties with proprioception. The original criterion therefore excluded a subgroup whose history of falls and possible proprioceptive difficulties was relevant to the study’s neurological assessments. The protocol was subsequently amended to allow individuals with a prior concussion, allowing the study to include this subgroup and explore these features further.

### Cohort-Specific Criteria

- **Acute Lyme Disease Cohort:** Participants were eligible if they met at least one of the following criteria within the previous 4 weeks: confirmed embedded tick exposure with erythema migrans (EM) rash or a positive tick test; laboratory-confirmed Borrelia infection; or clinician-confirmed diagnosis of Lyme disease or EM.
- **Long Lyme Cohort:** Participants were eligible for the Long Lyme cohort if they had persistent Lyme related symptoms for more than one year, completed their initial antibiotic treatment course for Lyme disease more than one year prior, and had either a positive laboratory test or a clinician diagnosis more than one year prior. Participants were asked to provide supporting clinical documentation. Based on participants’ self-reports, illness duration was categorized into three groups: 1-3 years, 4-10 years, and more than 10 years.
- **Long COVID Cohort:** Participants were eligible if they reported persistent COVID-19-related symptoms lasting longer than one year and met at least one of the following criteria: laboratory-confirmed SARS-CoV-2 infection; clinician diagnosis of COVID-19, Long COVID, or post-acute COVID-19 syndrome (PACS); or suspected infection based on symptom onset associated with known exposure in the absence of diagnostic confirmation.
- **Control Cohort:** Control participants included individuals with or without a prior history of Lyme disease or COVID-19 who are fully recovered and did not report ongoing, clinically significant symptoms, or functional impairments at the time of enrollment.
- **Suspected Lyme Disease Cohort:** Participants classified as suspected Lyme reported Lyme-like symptoms but did not meet the diagnostic confirmation criteria at the time of enrollment. The Suspected Lyme cohort did not have the same target enrollment criteria and will only be analyzed as an exploratory arm.

Although early study instruments and biobank identifiers originally labeled the control arm "Healthy Controls (HC)" (retained in the sample labeling key for traceability), the study team intentionally reframed this group as a largely recovered, symptom-free control arm rather than an assumed benchmark of absolute health. Absence of chronic infection-associated symptoms does not exclude subclinical physiological variation, unrelated medical conditions, inapparent risks that only become evident upon an individual’s exposure to an additional infectious stimulus or other stressor, or shared genetic and environmental exposures (particularly because many controls were first-degree relatives, spouses, or housemates of IACI participants). Accordingly, multi-omic analyses additionally reference large external population distributions alongside internal controls.

In addition to the formal exclusion criteria above, a clinical research nurse evaluated during pre-enrollment screening whether each candidate could safely travel to MIT and tolerate a 4- to 4.5-hour in-person visit at a non-hospital facility (see Setting). Individuals judged unable to safely complete the visit were not enrolled; this necessary safety precaution inherently selects toward ambulatory, less severely incapacitated participants.

## Participant Recruitment

Participants were recruited through in-person community outreach, digital outreach including social media, collaborations with clinicians, and word-of-mouth referrals.

We also leveraged established collaborations through the MIT CCTR and MIT Health and external hospitals and clinics (e.g., urgent care centers, primary care practices, and Lyme disease specialty clinics).

Additionally, the study team conducted community-based outreach and public educational events (e.g., at libraries and community centers) to raise awareness of IACI and support Acute Lyme recruitment.

Participants in the clinical cohorts were asked whether a caregiver, family member, or housemate might be interested in enrolling as a control. This approach not only facilitated recruitment of the control cohort, but also allowed study visits to be coordinated when participants could attend together. It also opens up additional analysis opportunities for future targeted subanalyses involving first degree relatives or members of the same household with shared environmental exposures.

## Informed Consent and Ethics

The study protocol was reviewed and approved by the Massachusetts Institute of Technology Institutional Review Board (IRB protocol number: 2110000484). Prior to enrollment, all interested participants who met the initial screening criteria were contacted by the trained study personnel, mostly clinical research nurses. All study procedures, risks and expectations were explained in detail. Written informed consent was obtained electronically through a secure HIPAA compliant research platform (REDCap) following the consent discussion. Participation was voluntary, and participants were informed of their right to withdraw at any time. The study was conducted in accordance with the Declaration of Helsinki, Good Clinical Practice (GCP), and International Council for Harmonisation (ICH) guidelines.

## Study Procedures

### Remote Pre-Visit Procedures

#### Pre-Visit Questionnaires: Multimodal Phenotyping and Patient-Reported Outcomes (PROs)

Prior to the in-person study visit, participants completed a series of extensive electronic questionnaires designed to capture their detailed clinical history and symptoms. The comprehensive surveys emphasize deep phenotyping through both validated PRO measures and study-developed questionnaires that address aspects of IACI not covered by selected validated measures. Questionnaires included detailed assessments of COVID-19 and tick exposure history, other past medical history, current symptom burden, neurological, autonomic, and cognitive function, functional status, environmental sensitivities, and exposure history (e.g., mold and other infectious history). The questionnaires covered symptoms across multiple body/organ systems, including eye, nose, throat, endocrine, cardiovascular, respiratory, hematologic, immune, psychiatric, neurological, genitourinary and reproductive, breast and chest, connective tissue, musculoskeletal and dermatologic areas. The surveys also assessed fatigue, post-exertional malaise (PEM), pain, and sleep disturbance. MAESTRO uses a combination of validated instruments and surveys written by the study team. The study-developed questionnaires complemented the validated instruments by addressing and capturing additional information relevant to IACI. This comprehensive approach was intended to maximize capture of PRO and provide more defined characterization of IACI-related phenotypes. Survey instruments and corresponding references are listed in Supplemental Table 1. Watermarked copies of the MAESTRO questionnaires, including incorporated instruments and study-developed questions, are provided in the MAESTRO Survey Supplemental Document 1, subject to applicable permissions.

#### Pre-Visit Cognitive Test Battery (BrainCheck)

Participants were assigned the BrainCheck Standard Battery (BrainCheck, Inc., Houston, TX, USA), a validated, self-guided computerized neurocognitive assessment, to complete at home prior to the in-person study visit and again 1-2 weeks after the visit. Participants were instructed to complete the assessment on a personal device such as a laptop or tablet in a quiet, distraction-free environment. The test required approximately 15 to 20 minutes to complete.

The BrainCheck Standard Battery includes several tasks targeting specific aspects of cognition, enumerated below. The Immediate and Delayed Recognition tests assess verbal memory by requiring participants to identify 10 previously presented words after the words are shown (immediate) and again at the end of the Standard Battery (delayed). The Trail Making Tests A and B measure processing speed, visual attention, and executive functioning. Trail A requires participants to correctly sequence a series of circles containing numbers 1-25 in ascending order, while Trail B requires alternating between 12 numbers and 12 letters, providing insight into cognitive flexibility. The Stroop Color and Word test evaluates the participant’s reaction time and ability to overcome cognitive interference while identifying the color of 10 neutral, 10 congruent, and 10 incongruent color words. The Digit-Symbol Substitution test measures processing speed and accuracy by asking participants to match symbols to corresponding numbers using a provided arbitrary key as quickly and accurately as possible for 60 seconds.

Participants were asked to repeat the same test 1 to 2 weeks after the in-person visit as a pragmatic exploratory window to look for improved scores from learning that can standardly be seen in a repeat test allowing an opportunity to look for delayed or prolonged cognitive shifts that may reflect PEM from the exertion of the study visit itself. While no single follow-up window could capture the full possible temporal spectrum of PEM, this time point allows for an assessment of learning or between tests vs impacts that correlate with reported symptoms at the follow-up assessment. PEM is a complex pathophysiological state characterized by delayed symptom exacerbation following physical, cognitive, or emotional exertion, with functional capacity and symptoms fluctuating over hours to days (microcycling) and weeks to months (macrocycling) depending on the individual, illness duration, and trigger.[73]

### In-Person Study Visit Procedures

#### Training and Oversight of Clinical Device Operators

Standardized neurocognitive, electrophysiological, skin-impedance, and microvascular assessments (RightEye, WAVi, Nevisense, Lumia, and Smart G-Scope capillaroscopy) were administered by trained clinical research staff and study operators over the study period including undergraduate student researchers. Each operator completed training and demonstrated practical competency to the lead technician and the lead clinical study nurse prior to performing study assessments. Operator identifiers for each assessment were recorded in REDCap for each session.

#### Eye Tracking Test: Oculomotor and Neurocognitive Assessment (RightEye)

Eye tracking has been investigated as a method for detecting and characterizing changes in oculomotor performance after traumatic brain injury (TBI) including concussion, using tasks that assess different types of eye movements such as saccades and smooth pursuit [74,75]. Using an eye-tracking choice reaction time (CRT) task, Hunfalvay et al. found that children with mild TBI had longer processing times on the CRT task when compared with the age-matched control group [76]. Eye tracking has also been used to investigate oculomotor function in individuals with post-COVID condition [77,78]. Oculomotor performance remains less well characterized in long Lyme and across IACI more broadly. MAESTRO therefore used the RightEye System (RightEye, LLC, Bethesda, MD, USA) to characterize smooth pursuit, saccades, reaction time task performance, as well as patterns during the reading test across study cohorts.

Testing was conducted using a 15-inch Tobii I15 monitor integrated with a 90Hz Tobii remote eye tracker. Participants used a Logitech wireless keyboard (model Y-R0017) and a standalone numeric keypad. Participants pressed any key on the keyboard to move to the next test and used the four arrow keys to respond during visual acuity tasks. They used the numeric keypad to respond during the reaction time tasks. RightEye test was conducted in a quiet, private, dimly lit room at MIT CCTR. Lighting was kept consistent across the study sessions. Participants sat in a fixed-height chair in front of an adjustable desk set up. Participants were positioned at a distance of 56-60 cm from the monitor and could move their heads freely. During testing, participants could use their own corrective lenses or contact lenses if these are ordinarily worn during computer-based tasks.

Before the test began, a nine-point calibration procedure was performed in which participants were asked to direct their gaze, one at a time, to nine targets sequentially displayed across the screen. A minimum of eight successfully fixated points is required to proceed to testing. Calibration was typically completed in under five minutes.

The study team member explained to participants that a set of different eye movement tests, reaction time tests, and a reading test would be expected with the instructions shown on the screen for each task. Participants were also instructed on the location of keys on the keyboard and the numeric keypad prior to the test. The test required approximately 15-20 minutes to administer and consists of the following assessments, delivered in the following standardized order:

- **Smooth Pursuits (Circular, Horizontal, and Vertical):** Participants were instructed to follow the dot (a moving target) on the screen. Smooth pursuit was assessed along three trajectories: circular, horizontal, and vertical.
- **Saccades (Horizontal and Vertical):** Before the assessment began, participants were instructed to look at the dots and move their eyes quickly and accurately back and forth between the two targets (two white dots, one on each side of the screen). Each dot turned green when the participant fixated on it, cueing them to shift their gaze to the opposite target quickly. The horizontal task was performed first, with the targets on the left and right side of the screen, followed by the vertical task, with targets at the top and bottom of the screen.
- **Fixation Stability:** Participants were instructed to fixate the center of the target displayed on the screen and press the Enter key on the keyboard, and maintain their gaze for 7 seconds, until the target disappeared. A new target then appeared, and participants were instructed to repeat the same procedure.
- **Choice Reaction Time (CRT):** Participants were instructed to look at a solar system icon in the center of the screen and remember the number keys assigned to each of three visual targets. Targets appeared one at a time at the top, bottom, left, or right of the screen in random order. For each trial, participants were instructed to quickly shift their gaze from the central solar icon to the target and press the corresponding number key on the numeric keypad to advance to the next trial. They were instructed to return their gaze to the central solar system icon before the next target appeared. The task measured saccadic latency, visual speed, processing speed and reaction time.
- **Discrimination Reaction Time (DRT):** Similar to CRT task, participants were instructed to fixate on the solar system icon at the center of the screen before each trial. In the DRT task, participants pressed the corresponding numeric key only when the designated target appeared and withheld a response to the other two targets. This instruction was provided on the screen prior to the beginning of the assessment. The DRT task measured the same outcomes as the CRT task and required participants to respond selectively by pressing the key only when the designated target appeared.
- **Contrast Sensitivity:** Participants viewed a series of images containing horizontal or vertical lines at varying levels of contrast. Images appeared one at a time. For each image, participants were instructed to press the right arrow key if the lines were horizontal and the up arrow key if the lines were vertical.
- **Static Visual Acuity (SVA):** The participant’s ability to resolve detail on non-moving targets is assessed under standardized conditions.
- **Dynamic Visual Acuity (DVA):** A circular target with a single gap appeared with the instruction in the beginning. Participants were instructed to press the arrow key corresponding to the direction of the opening gap in the circular target (left, right, up and down). They were then instructed to cover their right eye and press Enter to begin. Targets appeared one at a time, with the opening gap facing one of four directions on each trial. After completing the trials, participants were instructed to cover their left eye and repeat the procedure.
- **Dynamic Visual Acuity 3 (DVA3):** The same type of circular target with a gap moved rapidly from left to right across the screen. Participants were instructed to press the arrow key matching the direction in which the gap faced (left, right, up and down).
- **Reading Test (RightEye Reading Skills Module™):** After completing the first nine eye tracking tests, participants moved on to the reading assessment. They were instructed to read a short paragraph on the screen at approximately a sixth-grade reading level while the system tracked their eyes. They were instructed to read the story silently, one time through, and press Enter key when they finished reading. They then answered 10 yes-or-no questions about the story at the end. The task recorded their eye movements, blink rate, gaze stability, and overall performance score of the reading test. If the reading comprehension score was below the 70%, on-screen message recommended repeating the assessment. The study team then manually restarted the reading assessment.

#### Electroencephalography (WAVi)

The MAESTRO study incorporated electroencephalography (EEG) alongside computerized cognitive testing and eye tracking to further characterize neurocognitive function across study cohorts. EEG assessments were performed using the WAVi system (WAVi Co., Denver, CO, USA), an FDA-cleared EEG and event-related potential (ERP) platform with integrated quantitative EEG (qEEG) analysis capabilities. The system utilizes a 19-channel electrode configuration positioned according to the International 10-20 system, enabling the acquisition of resting-state EEG activity and stimulus-evoked electrophysiological responses [79,80].

Participants were seated comfortably in a quiet, private room at CCTR. Before testing, participants were instructed to remove their earrings and hair accessories that could interfere with the electrode placement. The study team tested proper fitting of the EEG helmet before testing began. Saline-soaked eSocs were placed beneath the EEG helmet, which was then gently placed on participants’ heads, with positioning centered and approximately 1 cm above the brow line. NuPrep exfoliating gel was used to prepare the front and back of both ears to clean the skin before placing the ear clips. There are 19 active electrodes and one ground electrode (G) on the head, as well as 2 reference electrodes on the earlobes (A1 and A2) positioned at the left and right earlobes, respectively. A small amount of approved conductive cream was applied to the electrode contact areas to improve electrical contact. Because EEG recordings are susceptible to movement-related artifacts, participants were instructed to minimize head and body movements, avoid unnecessary muscle tension, and keep their jaw relaxed during signal quality checks and testing to optimize data quality. The assessment protocol included eyes-closed resting EEG, eyes-open tracking EEG, an auditory oddball paradigm, and computerized tasks assessing attention, reaction time, processing speed, and executive function.

The task sequence was the following:

- **EEG Signal Quality Check:** Participants were instructed to sit with eyes closed for a one minute signal quality review. Any recommended adjustments were completed, and testing proceeded once the raw EEG signal was considered acceptable.
- **Auditory Oddball Paradigm Test (eyes closed, EC):** Headphones were fitted onto participants for this auditory test. Before the assessment began, participants were guided through a sample set of a low-pitched tone (standard stimulus) and a high-pitched tone (target stimulus) for the test to ensure they could differentiate between the two sounds. Participants were instructed to hover their hand over the space bar and press when they hear the high pitch tone. The test was performed with eyes closed for 4 minutes.
- **Flanker Test (eyes opened, EO):** Participants viewed a series of arrows appearing in the center of the screen at a rate of approximately once every two seconds. Depending on the direction that the center (target) arrow was pointing, participants were instructed to respond by pressing the left or right on the mouse corresponding with the direction of the target stimuli. The target was the single arrow when it appeared alone, and the center arrow when a row appeared. In congruent trials, the surrounding arrows pointed in the same direction as the center arrow. In incongruent trials, they pointed in the opposite direction. The test was performed for 4 minutes. After completion of the Flanker test, the headphones were removed and earlobe electrodes were replaced with photoplethysmogram (PPG) sensors to measure heart rate variability (HRV).
- **Baseline Eyes Closed (EC) 1 min:** Participants were instructed to sit upright in a comfortable position with eyes closed for a one minute baseline EEG measurement without any stimulus. Raw EEG signal quality was confirmed.
- **Tracking Eyes Open (EO) 1 min:** For this test, a single line wave rising and falling across the screen appeared. Participants were instructed to synchronize their breathing with the wave by inhaling as the wave rose and exhaling as the wave fell. This test was performed with eyes open for one minute. After completion of the Tracking EO test, the EEG helmet and PPG sensors were removed.
- **Trail Making A:** Participants were instructed to use the computer mouse to select the series of circles containing numbers 1-25 in ascending order, as quickly as possible. A gray line connecting the circles appeared as they were selected. If a mistake was made, no gray line appeared, and participants were required to select the circle that they last correctly selected before proceeding.
- **Trail Making B:** Participants were instructed to use the computer mouse to select the series of circles alternating between 13 numbers and 12 letters, in ascending numerical and alphabetical order (e.g., 1-A-2-B-3-C). A gray line connecting the circles appeared as they were selected. If a mistake was made, no gray line appeared, and participants were required to select the circle that they last correctly selected before proceeding.

#### Skin Barrier Testing (Nevisense)

As part of MAESTRO’s comprehensive assessment of the multisystemic presentations of Long COVID and Long Lyme, we included skin impedance measurement to explore potential differences in skin barrier function across study cohorts. Electrical impedance spectroscopy (EIS) has been used to characterize skin epithelial barrier function in atopic dermatitis [55]. We used the Scibase Nevisense 3.0 device (SciBase AB, Sundbyberg, Sweden) to measure skin impedance at different frequencies to explore differences in skin barrier function. These measurements can reflect the differences in tissue properties associated with cell size, shape, orientation and cell membrane structure [55].

The procedure began with the participant sitting comfortably in a stationary chair. The skin region was prepared with alcohol pads. A study-team-developed transparent marking guide outlining three measurement sites on the inner forearm near the elbow was used to standardize placement. Starting at the top marked location, a saline-soaked wipe was applied for 25 seconds to moisten the skin at each marked measurement site before testing. The probe, attached with a single-use disposable electrode, was then placed to make contact with the skin at a 90-degree angle, with a gentle pressure applied while it was held as still as possible. This procedure was repeated at each of the three locations on the guide for each forearm. The total time for this measurement was approximately 10 minutes. Measurements were repeated if they were flagged as “poor quality.” After measurements were finalized, the region was monitored for any redness or irritation. Typically, any redness or irritation was resolved quickly after the assessment.

#### Autonomic Function Assessment with orthostatic challenge (10-Minute NASA Lean test (NLT)/Passive Stand Test)

MAESTRO incorporated the 10-Minute NASA Lean Test (NLT) to assess orthostatic intolerance across study cohorts. Leaning passively against a wall limits contraction of the lower-extremity muscles, curbing the skeletal muscle pump that otherwise assists venous return against gravity during unsupported standing; minimizing this variable muscular compensation standardizes the hemodynamic challenge across participants and helps unmask underlying orthostatic intolerance.[81] Because this passive posture applies a consistent gravitational stressor with each participant serving as their own baseline, the NLT also functioned as a standardized physiological perturbation around which paired capillaroscopy and continuous Lumia earpiece monitoring were anchored. The Bateman Horne Center’s guidance describes 10-Minute NLT as a standardized, office-based passive stand protocol widely used in ME/CFS and Long COVID research to elicit orthostatic hemodynamic and symptom responses without requiring a tilt table.[81]

Prior to the study visit, the participant’s medication list was thoroughly reviewed by the clinical team. Participants were asked, if possible, to withhold certain medications, supplements that might affect blood pressure (BP) or heart rate (HR) on the day of the visit. Examples of these medications include midodrine or droxidopa, fludrocortisone, beta blockers, stimulants (e.g., methylphenidate/dexedrine/caffeine), tricyclic compounds (e.g., amitriptyline/doxepin/cyclobenzaprine), selective serotonin and norepinephrine reuptake inhibitors (SNRIs) such as duloxetine, and low-dose naltrexone. Risks and benefits were carefully weighed by the study team based on participant-reported symptoms and clinical context with their history. In some cases, participants were symptomatic after they withheld the medication on the morning of the visit and required the withheld medication to be taken during the study visit before the orthostatic challenge; these instances were documented accordingly.

To begin, participants were asked to remove their shoes and socks, including compression socks (if worn). They were asked to lie down comfortably in a clinic bed in supine position, with a BP/HR monitor attached to arm, and a continuous oxygen saturation (O_2_Sat) monitor attached to the index finger. They rested in this position for a total of 10 minutes, with vital signs collected at 5 and 7 minute time points: BP, HR, O_2_Sat and pedal pulse. At the 10-minute mark of the supine rest, the participant was asked to carefully stand up and lean against the wall next to the bed, with only their shoulder blades touching the wall. The participant’s heels were positioned approximately 15 cm from the wall. Participants were asked to relax as much as possible in this position, limiting speaking to reporting symptoms, and to limit moving or shifting weight if possible. During the next 10 minutes, systolic and diastolic BP, HR, O_2_Sat and pedal pulse, signs and symptoms were recorded every minute. Participants were carefully observed and assessed throughout the 10-minute standing time for various symptoms and clinical signs that may occur during this orthostatic challenge. Reported symptoms included, but were not limited to, lightheadedness, headache, fatigue, weakness, heart palpitations, shaking or feeling shaky, nausea, hands or feet feeling cold, sweating or a clammy feeling, and dizziness, as well as any other unlisted symptoms. Observed signs included inability to stand, swelling, pallor, tremor, blood pooling in hands or feet, skin coolness to touch, diaphoresis, visible discomfort, and other unlisted signs. Particular effort was made to capture observations beyond these standard signs and symptoms and to document all additional sensations or changes participants described in detail. The test was discontinued if severe symptoms or clinical signs of presyncope were observed, indicating that it was unsafe to continue testing. After the NLT, participants were asked to sit for the post-NLT capillaroscopy to assess changes following the orthostatic perturbation compared with pre-NLT (baseline) images. If participants were highly symptomatic, they were asked to lie down on the bed for safety. In a few cases, post-NLT capillaroscopy was performed in the supine position.

#### Nailfold Capillaroscopy (Smart G-Scope)

Nailfold capillaroscopy is a non-invasive imaging technique that enables visualization of the capillaries at the base of the fingernails. Capillaroscopy images were acquired using the Smart G-Scope (Genie Tech, Seoul, South Korea), a handheld digital microscope optimized for high-resolution visualization of nailfold capillaries with 250x magnification. The device enables rapid, non-invasive, painless imaging and provides sufficient magnification to assess capillary size, density, count, tortuosity, microhemorrhages, and other important metrics. Capillaroscopy was performed twice during the study visit: before and after an orthostatic challenge to characterize changes in nailfold microvasculature in response to postural perturbation. This paired assessment allowed each participant to serve as their own baseline, enabling assessment of within-person changes alongside differences across study cohorts.

While seated comfortably, participants were asked to place their hand flat, palm side down, upon an absorbent pad on the table. A few drops of hypoallergenic baby oil were applied to the nailfold to improve capillary visualization. Unscented hypoallergenic oil was used for participants with sensitivities. Approximately 2-4 images were taken of the second, third, fourth, and fifth fingers on both hands, in addition to the large toe (hallux) of the feet, using the Smart G-Scope to focus and take images using the Capillary.io platform (Capillary.io, Zaragoza, Spain). Each capillaroscopy session required approximately 10 to 15 minutes in total to capture high-quality images of all digits. The microscope was held steady at the nailfold with its tip lightly touching the skin to minimize pressure. All images were processed using Capillary.io, an automated nailfold videocapillaroscopy analysis platform developed by the authors of the validated Capi-score capillary detection and quantification algorithm.[82] Capillary.io software provided standardized metrics across capillary images, including capillary density, morphological features such as tortuosity, enlarged and giant capillaries, and microhemorrhages, in a comprehensive and structured format.

#### Proxy Cerebral Blood Flow (Lumia Earpiece)

The Lumia earpiece (Lumia Health Inc, Allston, MA, USA) is a wearable device that provides exploratory proxies for changes in cerebral blood flow. Participants in our target population frequently report experiencing symptoms related to orthostatic intolerance, such as fatigue, palpitation, lightheadedness, dizziness, and brain fog. Literature has shown that many forms of orthostatic intolerance involve impaired regulation of cerebral blood flow, therefore, the Lumia earpiece device was selected to provide a non-invasive proxy measure of cerebral blood flow in MAESTRO study participants.[83] The Lumia earpiece uses infrared light to capture an arterial pulse waveform from the posterior auricular artery, a branch of the external carotid artery.[84] The waveform is analyzed to generate a relative flow index that has been explored as a proxy for cerebral blood flow. [83]

During the study visit, the Lumia earpiece was connected over Wi-Fi to the Lumia app and fitted around the center helix of the participant’s left ear prior to the orthostatic challenge, using an adjustable cuff. Just before the orthostatic challenge started, the Lumia earpiece was calibrated. On the app, the heart rate and carotid flow time measurements were displayed over time. This data was verified during calibration to ensure proper operation, checking for high signal quality, and repositioned as needed. After calibration, a “Live Mode” session was started on the app to track data over a period specified by the user. After the orthostatic challenge, the Lumia earpiece was gently removed from the ear. The “Live Mode” session was ended, and the data was stored and processed by Lumia Health to yield measurements on carotid flow time and orthostatic changes. During the orthostatic challenge (NLT), the start of the supine rest period, the time of standing, and the end of the NLT were documented in REDCap to align these timestamps with the carotid flow time and orthostatic change measurements.

#### Integrating Around an Orthostatic Perturbation

Beyond assessing orthostatic intolerance, the NLT functioned as a standardized physiological perturbation for dimensionality reduction in a high-dimensional dataset where measured variables greatly exceed sample size (p >> n). Comparing within-participant shifts before and after a controlled physiological challenge anchors each individual as their own baseline and isolates dynamic features responsive to this hemodynamic stressor. To capture synchronized multi-system responses around this perturbation, three measurement modalities were integrated into a continuous workflow:

- **Pre-perturbation baseline:** Prior to supine rest, seated baseline nailfold capillaroscopy was performed on the second through fifth fingers of both hands and both great toes. The Lumia earpiece was then fitted to the left ear, and calibrated.
- **Continuous perturbation monitoring:** The Lumia earpiece operated continuously in Live Mode throughout the 10-minute supine rest, the 10-minute standing lean, and the immediate recovery window alongside minute-by-minute systemic hemodynamics (BP, HR, O_2_Sat, pedal pulse) and symptoms and clinical sign tracking.
- **Post-perturbation reassessment:** Immediately following the NLT, participants sat down while continuing to wear the Lumia earpiece so post-perturbation capillaroscopy could be repeated on the same digits (or supine on the clinic bed if marked presyncopal symptoms required lying down).

### Physical and Neurological Assessments

**Physical Assessment.** All assessments were done in a private CCTR clinical room.

- **Seated / Standing vital signs:** Vital signs were captured at the beginning of the assessment while participants were seated, including systolic and diastolic BP, HR, and oral temperature measured with an automated monitor (Welch Allyn, model 73XT) and oxygen saturation measured with a fingertip pulse oximeter (CONTEC, model CMS50DA). BP, HR, and O₂ saturation were measured again after 2 minutes of standing.
- **Height and weight:** Height and weight were measured in cm and kg, respectively, using a calibrated wall-mounted stadiometer (Holtain Limited, Harpenden model 602VR) and scale (seca, model 707) at CCTR, with participants’ shoes removed. Height was measured three times to assess consistency before recording. Body mass index was calculated as weight in kilograms divided by height in meters squared (kg/m²).
- **Waist-to-hip ratio (WHR) :** Waist and hip circumferences were measured in centimeters using a non-stretchable measuring tape at CCTR. Waist circumference was measured midway between the lowest palpable rib and the iliac crest, and hip circumference was measured around the widest part of the buttocks.[85] WHR was calculated as waist circumference divided by hip circumference.
- **General Assessment:** The clinical research nurse assessed alertness, responsiveness, orientation to person, place, and time, any visible signs of distress, the ability to walk and sit without assistance, and use of a mobility aid. General extraocular movements (EOM) were also assessed including pupillary equality, reactivity to light. Gross motor strength was assessed bilaterally in the upper/lower extremities.
- **Medication reconciliation:** On the day of the visit, participants reported all medications, vitamins, and supplements taken that morning, same-day antibiotic use (including the reason for prescription), and any alcohol or illicit drug use within the past 24 hours.
- **Alden questionnaires:** Questions from Thrive, a validated patient-reported health related quality of life instrument covering symptoms, mobility, sleep, abilities, and overall thriving,[86] were integrated into MAESTRO intake survey rather than administering as a separate module to avoid duplication with similar questions from other validated instruments. Separate from Thrive questionnaires, participants were asked the Alden Scientific day-of-draw questionnaire verbally by the study team. This questionnaire was adapted by Alden Scientific from blood-draw-linked participant questionnaires used in the PatientsLikeMe DigitalMe program, developed by the same team that created Thrive.[87] The day-of-draw questionnaire captures variables related to recent health and behavior that may impact the blood draw and subsequent multi-omic measurements. The questions included what time they woke up, how many hours of sleep they got the previous night, and how refreshed they felt upon waking. Additionally, it inquires about the amount of physical activity they engaged in and how much they ate over the past six hours, along with recording the exact time of the blood draw. Those survey responses will be analyzed alongside the multi-omic data to explore associations with biological measures.

**Neurological Assessment.** Neurological assessments were conducted covering mental status, cranial nerve function, motor strength, sensory perception, coordination, and gait.

- **Observed signs:** The clinical team documented the presence of observed nystagmus, facial palsy, or ptosis, tremor, aphasia and dysarthria.
- **Cranial nerve (CN) assessment:** The clinical team assessed facial symmetry at rest and during movement (CN VII), ability to swallow a sip of water (CN IX and X), symmetry of shoulder elevation (CN XI), and tongue protrusion and side-to-side movement (CN XII).
- **Motor, coordination, balance, and gait assessment:** The motor examination included assessment for pronator drift and the ability to rise from a chair without arm support. Cerebellar coordination was assessed using bilateral finger tapping, finger-to-nose testing, and heel-to-shin testing. Standing balance was assessed using the Romberg test. Gait, dynamic balance, and distal lower-extremity motor function were assessed during tandem walking, and a rapid alternating heel-and-toe walking task (taking two steps on the heels followed immediately by two steps on the toes in repeated cycles).
- **Sensory assessment:** The clinical team assessed sharp and dull discrimination bilaterally in the upper and lower extremities using the pointed and blunt ends of a small safety pin. Participants were instructed to close their eyes and verbally identify each stimulus as sharp and dull.
- **Motor assessment (Grip strength test):** Grip strength was measured bilaterally using a Jamar Smart Hand Dynamometer (Jamar Smart, model 081669928, Downers Grove, IL, USA). Participants were instructed to squeeze the handle as hard as possible for 1-2 seconds during each trial, with three trials performed per hand and grip strength recorded in pounds (lb) for each trial. Originally, all three trials were performed consecutively on one hand before switching to the opposite hand; following protocol review, testing transitioned to alternating hands between trials to minimize localized hand-muscle fatigue.

**Cognitive Screening Assessment.** MAESTRO incorporated the two brief cognitive screening tools commonly used in clinical settings, to explore whether they captured differences in cognitive performance across study cohorts.

- **Mini-Mental State Examination (MMSE):** The MMSE was included in MAESTRO to characterize participants’ performance on brief cognitive tasks commonly used in clinical evaluation of cognitive concerns. The MMSE is a widely used cognitive screening tool widely used by health professionals. [88] The assessment takes approximately 5-10 minutes and covers orientation, registration, attention and calculation, recall, and language. Total score ranges from 0 to 30, with higher scores indicating better performance.[89] In MAESTRO, scores below 24 were classified as indicating possible cognitive impairment.
- **General Practitioner Assessment of Cognition (GPCOG):** The GPCOG is another broadly accepted cognitive screening tool developed for dementia screening in primary care.[90] It typically takes about four minutes to complete. Participants were asked to repeat and remember a name and address, state the current date, complete a clock-drawing task, describe a recent news event, and then recall the name and address. Responses were scored for accuracy accordingly. The GPCOG patient assessment was scored from 0 to 9, with higher scores indicating more correct responses. 0 indicates no correct responses and 9 indicates all responses are correct. According to the instrument’s scoring guidance, a score of 9 suggests no significant cognitive impairment, scores of 5-8 requires additional information through the informant interview, scores below 5 indicate possible cognitive impairment warranting further evaluation.[90] MAESTRO administered only the patient assessment to characterize directly assessed cognitive performance alongside other neurocognitive measures; the informant interview was not administered.

#### Hypermobility Assessments

Two hypermobility assessments were conducted during the study visit, with participants self-reporting or demonstrating. The first is the Beighton Scoring System which measures joint hypermobility on a 9-point scale.[91] The Beighton score was assessed using standardized criteria.[91] The joints assessed are: passive dorsiflexion of both fifth fingers (+1 point for each finger extending beyond 90 degrees at the metacarpophalangeal joint), passive apposition of both thumbs and wrist flexion (+1 point for each thumb capable of touching the ventral aspect of the forearm), active hyperextension of the elbows and knees (+1 point for each hyperextending beyond 10 degrees), and flexion of the spine (+1 point if both palms reach the floor with knees extended). One point is given for each joint that extends or flexes beyond normal range of motion, with nine points available in total. A positive Beighton score is any score greater than or equal to 5/9 points in adults, and greater than or equal to 4/9 points in adults over age 50.

The second assessment is the Five-Part Questionnaire (5PQ), a self-reported screening tool for current and historical generalized joint hypermobility.[92] Participants were asked whether they could currently, or could ever, place their hands flat on the floor without bending their knees, or bend their thumb to touch their forearm. They were also asked whether, as a child, they could do the splits or amuse friends by contorting their body into strange shapes; whether their shoulder or knee dislocated more than once during childhood or adolescence; and whether they generally consider themselves double-jointed. A total score of 2 or higher indicated a positive screen for generalized joint hypermobility.[92] These self-reported responses complemented the Beighton assessment in evaluating for general joint hypermobility.

Additionally, MAESTRO questionnaires captured self-reported history of hypermobility syndrome, hypermobility spectrum disorder (HSD), Ehlers-Danlos Syndrome (EDS), recurrent joint dislocation/subluxations, joint pain and instability, and other indicators of hypermobility and connective tissue disorders. Questions regarding manifestations associated with connective tissue disorders, including hernia, pelvic organ prolapse, rectal prolapse, bladder prolapse, mitral valve prolapse, striae, poor wound healing, and scarring, were also included.

### Biological Specimen Collection

#### Saliva/Oral Fluid Sample Collection

To ensure saliva and oral fluid collection sample integrity, a strictly monitored 30-minute abstention period was required, during which participants refrained from all oral intake including solid food, liquid and oral medications prior to Salivette and OraSure sample collection.

Both Salivette and OraSure samples were collected from each participant to support different downstream analysis of oral microbes, oral mucosal antibodies, and host immune responses. Salivette (unbuffered cotton) was collected prior to OraSure to ensure the preservative buffer from the OraSure device did not contaminate Salivette samples.

Salivette saliva collection kits (Sarstedt AG & Co. KG, Nümbrecht, Germany, REF #51.1534) were used, consisting of a chewable cotton sponge that participants were instructed to chew for 2 minutes before placing the sponge back into the tube. Each Salivette was sealed immediately upon collection and transferred directly to 4°C storage.

OraSure oral fluid collection kits (OraSure Technologies Inc., Bethlehem, PA, USA; part no. 503-1111, subsequently replaced by part no. 503-0050 following manufacturer discontinuation of the original kit) were used. The OraSure collection device has a soft, absorbent material at the tip of a collection stick to collect proteins and antibodies in the saliva. Participants were asked to gently brush their upper gum, lower gum, and inner cheek lining on both sides of the mouth with the mouth closed, alternating between sides approximately every 30 seconds, for two minutes in total. After collection, the absorbent portion of the device was inserted into a protected plastic tube and transferred directly to 4°C storage.

#### Throat Swab Collection

Throat swab collection was optional. Participants were informed that they could decline collection without affecting their participation in the other study procedures. Throat swabs were collected to support analysis of mucosal immunity, pathogen persistence, and the local oropharyngeal microbiome. A clinical research nurse collected the sample by briefly applying a sterile throat swab (Copan, Brescia, Italy, REF #503CS01) to the surface of the tonsillar area and posterior wall of the oropharynx without touching the teeth, gums, or tongue.

#### Urine Self-Collection (Clean Catch)

Urine samples were collected using a standard clean-catch midstream technique for point-of-care dipstick testing and analysis of microbial antigens and metabolites. Participants were instructed to wash their hands and cleanse the external genital area thoroughly using three antiseptic wipes (benzalkonium chloride 0.13%), one at a time, prior to collection. A 90 mL sterile specimen collection container (Thermo Scientific, Waltham, MA, USA, Catalog No. 13-711-69) was used for self-collection. Following point-of-care urinalysis dipstick screening at CCTR, remaining urine was aliquoted and banked for pathogen profiling (e.g., detection of pathogen DNA), metabolomic analysis to assess systemic metabolic state.

#### Vaginal Swab Self-Collection

Vaginal swab collection was optional. Participants were informed that they could decline collection without affecting their participation in the other study procedures. For participants who consented to collection, cleansing wipes (Dynarex Corporation, Orangeburg, NY, USA, #1303) and two vaginal swab kits were provided for sequential self-collection, starting with a dry swab without medium (Copan, Brescia, Italy, REF #552C.80) followed by a second swab in preservation medium (Copan, Brescia, Italy, REF #70U001N). The dry swab was frozen without a buffer to preserve intact microbes and microbial proteins, while the buffered swab was collected to preserve genomic material for metagenomic analysis of the vaginal flora and detection of Borrelia DNA. Participants were instructed to insert the swab into the vagina, rotate the swab for approximately 30 seconds, remove the swab, and place the swab into the collection tube. The samples were then capped. For the vaginal swab with media, the upper cap was pushed down to release the media after sample collection. Media release was visually confirmed and all vaginal swab tubes were then stored at 4°C.

#### Rectal Swab Self-Collection

Rectal swab collection was optional. Participants were informed that they could decline collection without affecting their participation in the other study procedures. Rectal swabs were collected to support analysis of gut microbiome and its associations with immune responses. Participants were provided with a rectal swab (Copan, Brescia, Italy, REF #519CS01) collection tube to collect a sample in the private bathroom facility. Participants were instructed to insert the swab approximately 2-3 cm, gently rotate the swab 3 times, remove the swab, and place it back into the tube. The samples were then capped and stored at 4°C.

#### Sweat Collection (Macroduct Advanced)

Sweat sample collection was optional. Participants were informed that they could decline collection without affecting their participation in the other study procedures. A clinical research nurse administered sweat sample collection using a device called Macroduct (ELITechGroup Inc.; Logan, UT, USA). Sweat was induced via iontophoresis using pilocarpine gel discs to the surface of the inner wrist and forearm. The device delivered a low-level electrical current to stimulate the sweat glands for 5 minutes. Following the localized stimulation, the electrodes were removed and a watch-like Macroduct collection device was securely placed on the inside of the wrist for approximately 30 minutes. Sweat was collected into a coiled tube inside of the collection device, which includes a dye indicator to help visualize the approximate quantity of sweat in microliters. This collection approach has been used in clinical settings to collect sweat for chloride testing in the diagnostic evaluation of cystic fibrosis.[93] In MAESTRO, this collection method was used to obtain sweat samples for protein analysis. After collection, the coiled tube was carefully removed by the clinical research professional, and the sample was transferred to a small collection tube that was then stored at 4°C until further processing.

#### Blood Collection (Venipuncture)

A trained clinical research nurse at CCTR performed a blood draw via venipuncture, collecting approximately 65ml of blood per visit (and no more than 100 mL of blood in total, as approved by the IRB).. Collected specimens supported both routine clinical laboratory testing and extensive high-dimensional multi-omic profiling. To prioritize participant safety and minimize discomfort, venipuncture was limited to a maximum of three attempts per visit. In accordance with CCTR nursing workflow, the tourniquet remained applied during the multi-tube draw and was removed when the last vacutainer was filling and prior to removing the needle from the site. Blood tubes were collected in the following order according to guidelines from the World Health Organization [94]:

1. Glass Mononuclear Cell Preparation (CPT) Tubes with sodium citrate: BD Vacutainer™ , Franklin Lakes, NJ, USA, REF#362761, 8 mL
2. SST™ Serum Separation Tubes: BD Vacutainer™, Franklin Lakes, NJ, USA, REF#367983, 3.5 mL
3. Sodium Heparin Tubes*: BD Vacutainer™, Franklin Lakes, NJ, USA, REF#366480, 10.0 mL
4. Lithium Heparin Tubes*: BD Vacutainer™, Franklin Lakes, NJ, USA, REF#367880, 10.0 mL
5. K2E 5.4 mg EDTA Tubes: BD Vacutainer™, Franklin Lakes, NJ, USA, REF#367856, 3.0 mL
6. K2E 18 mg EDTA Tubes: BD Vacutainer™, Franklin Lakes, NJ, USA, REF#366643, 10.0 mL, 2 tubes per blood draw
7. Plasma Preparation Tube (PPT): BD Vacutainer™, Franklin Lakes, NJ, USA, REF#362788, 5.0 mL
8. BD PAXgene™ Blood DNA Tube: Hombrechtikon, Switzerland, REF#761165, 2.5 mL
9. BD PAXgene™ Blood RNA Tube: Hombrechtikon, Switzerland, REF#762165, 2.5 mL

If venous access failed prior to completing all tubes, remaining tubes were prioritized in the listed order, with difficult venous access cases reviewed on a case-by-case basis by CCTR clinical nurses and escorted to MIT Health Laboratory phlebotomy for completion.

### Follow-Up and Longitudinal Procedures

#### Post-Visit Recovery Check-In

Following the baseline in-person visit, the study team conducted remote post-visit follow-ups via virtual meetings, or via call or email when participants were unable to attend a video call, to check on post-visit symptoms and clinical signs, assess symptom duration and recovery trajectory, and re-administer the DePaul Symptom Questionnaire-Post-Exertional Malaise (DSQ-PEM). Participants were also asked to complete the repeat remote cognitive battery (BrainCheck) during this 1 to 2 week post-visit window (as detailed under Pre-Visit Cognitive Test Battery). Not all participants responded to post-visit follow-up outreach, resulting in incomplete post-visit follow-up and repeat cognitive battery data (Table 4).

#### 6 and 12 Month Longitudinal Assessments

Participants who completed the baseline visit (and whose assessment windows had not elapsed prior to the end of March 2024 longitudinal amendment) were contacted at the 6-month and 12-month time points to complete follow-up surveys and schedule a follow-up call. A subsequent protocol amendment approved an extended assessment grace period (from 1 month prior to 3.5 months after each target date) to accommodate participant illness fluctuations and scheduling delays. At both time points, participants completed the surveys via REDCap capturing interval changes in symptoms, daily functioning, medications, treatments, and new clinical events, alongside selected repeated validated PRO measures (Table 2), and completed a virtual interview to review their illness course in greater detail.

Selected participants matched by age and sex to the smaller Acute Lyme cohort were also invited to return to the MIT CCTR for repeat in-person longitudinal visits at 6 and 12 months within the same permitted assessment window. These longitudinal visits re-administered the baseline clinical, neurocognitive, autonomic, microvascular, and biospecimen collection protocols (excluding baseline-only exposure/intake histories and Macroduct sweat collection; Table 2) to evaluate whether longitudinal shifts in PROs correspond to changes in objective measures.

### Biobank Design Considerations

The MAESTRO clinical study was designed with the intention of long-term data & sample analysis. The study team anticipates that new findings and collaborators will drive the need for additional sample collection & analysis. The resulting biobank was therefore designed to be modular and extensive to accommodate these needs. In terms of sample volumes collected and banked, additional backup stocks for most samples processed were banked with the intention of testing future hypotheses (Table 3).

**Table 3.** Aliquots and Data Plan.

| **Sample or Biospecimen Type** | **Intended Assay and Analytical Platform** | **Primary Measurement** |
|---|---|---|
| EDTA Blood Smears (fixed and unfixed) | Peripheral blood smear microscopy | Erythrocyte morphology, leukocyte differential morphology, and hemotropic pathogen screening |
| EDTA Whole Blood | *Borrelia*/*Bartonella*/*Babesia* ddPCR; BAPGM enrichment culture + ddPCR | Direct detection of persistent vector-borne bacterial and protozoan nucleic acids |
| EDTA Whole Blood | TruDiagnostic DNA methylation array | Epigenetic biological aging clocks, immune-cell deconvolution, and methylation signatures (including HLA-locus methylation) |
| EDTA Pre-Hard-Spin Plasma | Clotting/microclot assay; *Bb*-qPCR | Platelet-rich/fibrin clot dynamics and cell-free *Borrelia* DNA detection |
| EDTA Platelet-Poor Plasma | Olink Explore HT proteomics (~5,400 assays) | High-dimensional systemic inflammatory, vascular, barrier, neural, and clearance proteome (UKB-bridged) |
| EDTA Platelet-Poor Plasma | Nightingale NMR and Broad metabolomics/lipidomics | Lipoprotein subclasses, amino acids, glycolysis/TCA intermediates (lactate, alanine), and polar/non-polar metabolites |
| EDTA Platelet-Poor Plasma | TMIC targeted steroidomics | Quantitative plasma steroid hormone panel (cortisol, cortisone, estrogens, progesterone, androgens) |
| EDTA Platelet-Poor Plasma | GlycanAge IgG glycomics | IgG Fc N-glycosylation profiles and inflammatory glycan aging clocks |
| EDTA Platelet-Poor Plasma | Tal Lab Bb-FLIP/X-FLIP, ELISA, antibody profiling, and murine passive transfer | Pathogen-specific IgG/IgE/IgA/IgM isotypes, Fc effector function, *in vitro* functional host-pathogen interaction assays, and functional pathogenicity of transferred IgG |
| EDTA Platelet-Poor Plasma | ImmunoINSIGHTS and HuProt proteome-wide autoantibody arrays | High-throughput human autoantibody repertoire and epitope/microbial serology |
| EDTA Buffy Coat + Pellet | Banked backup cellular/nucleic acid fraction | Reserved for future targeted DNA, epigenetic, or cellular assays |
| EDTA Cell Pellet | Genotyping/complementary DNA methylation | Host genetic confirmation and backup methylation profiling |
| CPT-Citrate Plasma | Clotting assay; anti-mitochondrial antibody assay; Bb-FLIP/antibody profiling | Citrate-anticoagulated coagulation profiling, anti-cardiolipin/anti-mitochondrial antibodies, and functional antibody assays |
| CPT-Citrate PBMCs (LN2) | Deep immunophenotyping (CITE-seq/flow); functional mitochondrial stress assays; microbial-peptide ELISPOT; CD34+ HSPC megakaryocyte/erythroid differentiation; TCR/BCR sequencing | Single-cell immune subset profiling; live-cell galactose-vs.-glucose mitochondrial stress/ETC readouts; T-cell reactivity and cytokine production to microbial peptides; IncuCyte live-cell analysis/flow of megakaryocyte differentiation and proplatelet formation; immune repertoire diversity |
| Blood Li Heparin Whole Blood (+PROT1, #17, ^a) | Mass cytometry (CyTOF) | Whole-blood single-cell leukocyte surface and intracellular signaling immunophenotyping |
| Blood Li Heparin Plasma (#17, ^a) | Infinity Bio; Eve Technologies cytokines; multiplex proteomics; passive transfer | High-throughput human autoantibody repertoire, epitope/microbial serology, and multiplex cytokine/chemokine panels |
| Blood PPT Tube | Banked plasma (Karius discontinued after interim analysis) | Reserved for future exploratory cell-free nucleic acid (cfRNA/cfDNA) or microbial sequencing |
| Blood PAXgene DNA | 30x Whole-Genome Sequencing (Admera Health) | Host germline variants, high-resolution HLA-DRB1/MHC fine-mapping, IEI/ECM/one-carbon/sex-linked loci, and UKB-projected GWAS summary statistics |
| Blood PAXgene RNA | Bulk whole-blood RNA-seq (Novogene) | Transcriptome-wide gene expression (~20,000 genes), innate/mitophagy/checkpoint pathways, and viral/retroviral transcript abundance |
| SST Serum (#13) and CBC + Diff (#14) | MIT Health clinical laboratory (CMP + CBC with differential); herpesvirus serology and qPCR | Immediate baseline clinical chemistries, hematocrit/total protein (calculated blood viscosity), NLR/MLR/SII, and DNA PCR and serology for EBV, CMV, VZV, and HSV reactivation |
| Saliva (Salivette and OraSure OMT) | X-FLIP/Bb-FLIP, salivary antibody profiling, oral treponeme profiling, and shotgun metagenomics | Oral mucosal antibodies, salivary hemoglobin (oral barrier integrity), and oral microbiome/pathobiont profiling |
| Throat Swab | Shotgun metagenomics and *Streptococcus* profiling | Oropharyngeal microbiome composition and mucosal pathogen persistence |
| Urine (Clean Catch) | Point-of-care urine dipstick; Nanotrap antigen capture; TMIC steroidomics; banked metabolomics; targeted LC-MS/MS (eicosanoids and biogenic amines) | Urinary tract screening, low-abundance *Borrelia*/microbial antigen capture, urinary steroid metabolites, metabolomics, and mast cell mediators (N-methylhistamine, 11-beta-PGF2alpha, LTE4) |
| Sweat (Macroduct Advanced) | Targeted/untargeted sweat proteomics | Cutaneous antimicrobial secretoglobins (SCGB1D2) and sweat biomarker profiling |
| Vaginal Swabs (Dry and +Media) | Shotgun metagenomics and microbial protein/pathogen profiling | Vaginal microbiome composition, mucosal immune/barrier context, and reproductive-tract *Borrelia* DNA detection |
| Rectal Swab | Shotgun metagenomics | Gut microbiome composition, butyrate-producing capacity, and enteric dysbiosis profiling |

^a = Early enrollment collected CPT-Sodium Heparin (#03); subsequent enrollment transitioned to Lithium Heparin (#17) to align with external CyTOF workflows (tracked as an anticipated batch covariate; see Table 4; if early-arm participants lack PROT1 whole blood, CyTOF analyses will be scoped to the Lithium Heparin subset).
**Abbreviations:** Ab/Abs, antibody/antibodies; BAPGM, *Bartonella* alphaproteobacteria growth medium; Bb, *Borrelia burgdorferi*; BCR, B-cell receptor; CBC, complete blood count; cfDNA, cell-free DNA; cfRNA, cell-free RNA; CITE-seq, cellular indexing of transcriptomes and epitopes by sequencing; CMP, comprehensive metabolic panel; CMV, cytomegalovirus; CPT, cell preparation tube; CyTOF, cytometry by time of flight; ddPCR, droplet digital polymerase chain reaction; Diff, differential; EBV, Epstein-Barr virus; ECM, extracellular matrix; EDTA, ethylenediaminetetraacetic acid; ELISA, enzyme-linked immunosorbent assay; ELISPOT, enzyme-linked immunospot; ETC, electron transport chain; Fc, fragment crystallizable; GWAS, genome-wide association study; HLA, human leukocyte antigen; HSPC, hematopoietic stem and progenitor cell; HSV, herpes simplex virus; HT, high throughput; IEI, inborn errors of immunity; IgA/E/G/M, immunoglobulins A, E, G, and M; LC-MS/MS, liquid chromatography-tandem mass spectrometry; LN2, liquid nitrogen; LTE4, leukotriene E4; MLR, monocyte-to-lymphocyte ratio; NLR, neutrophil-to-lymphocyte ratio; NMR, nuclear magnetic resonance; OMT, oral mucosal transudate; PGF2alpha, prostaglandin F2-alpha; PPT, plasma preparation tube; qPCR, quantitative polymerase chain reaction; RNA-seq, RNA sequencing; SCGB1D2, secretoglobin family 1D member 2; SII, systemic immune-inflammation index; SST, serum separator tube; TCA, tricarboxylic acid; TCR, T-cell receptor; TMIC, The Metabolomics Innovation Centre; UKB, UK Biobank; VZV, varicella-zoster virus.

**Table 4.**
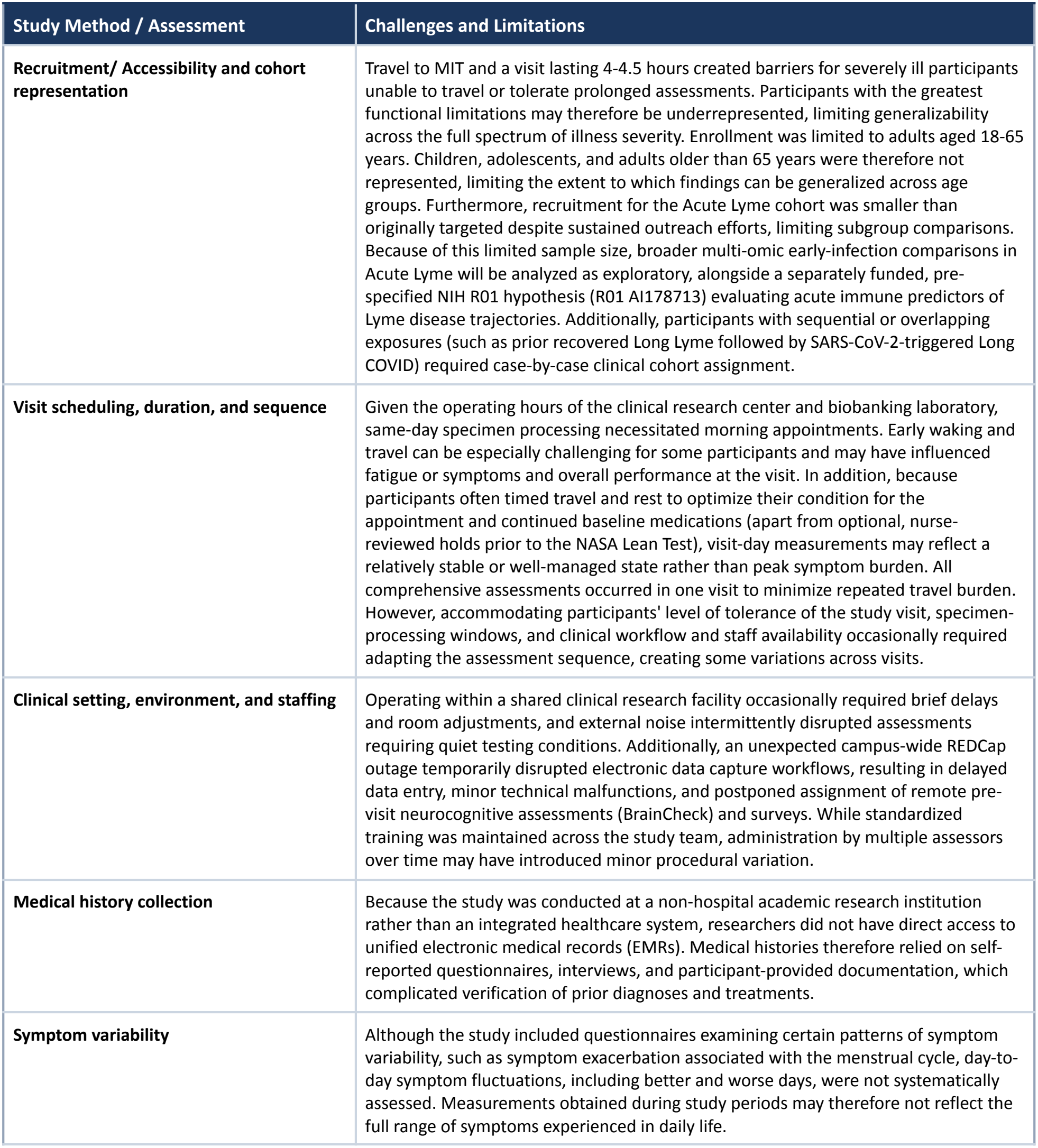
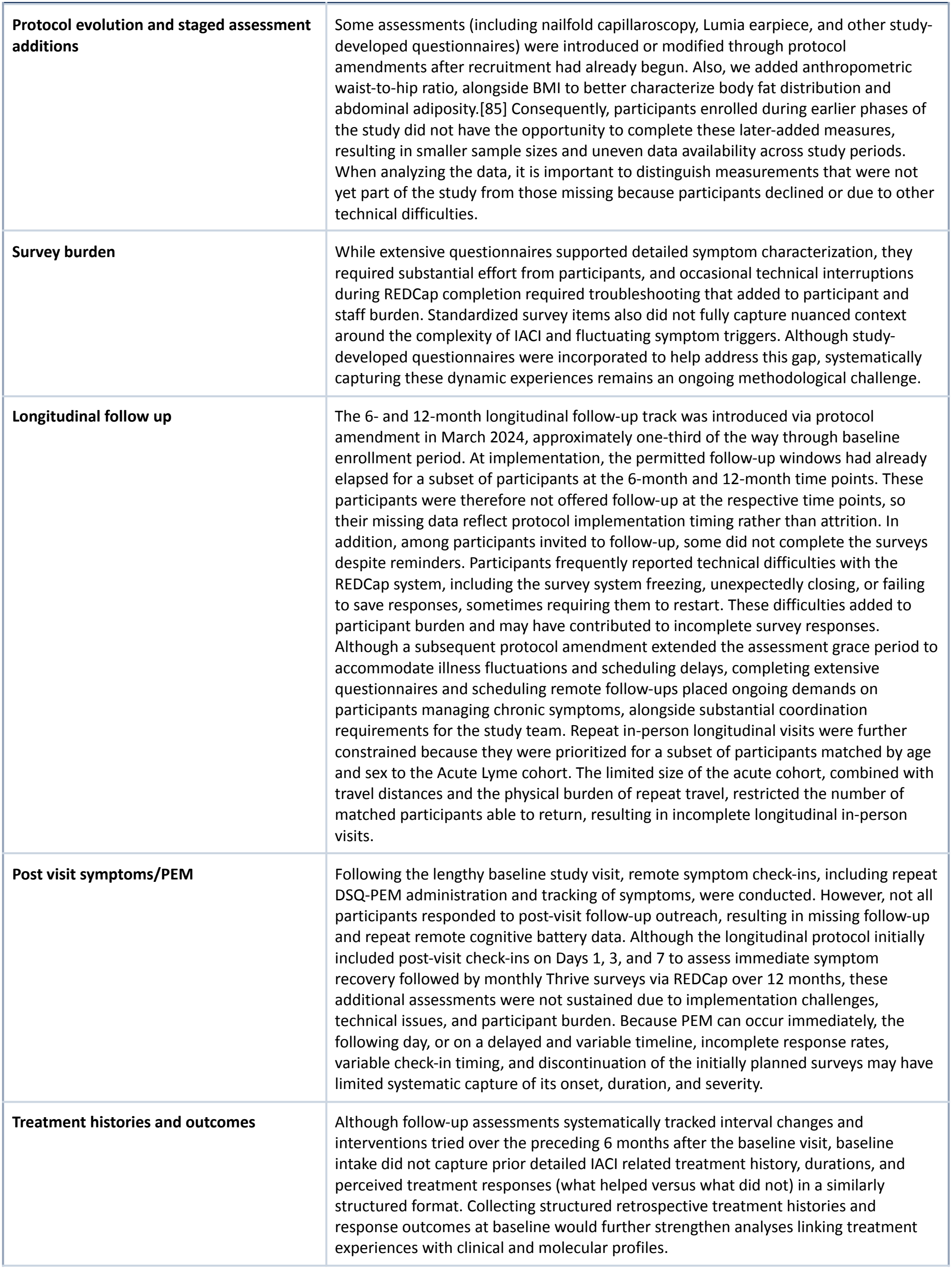
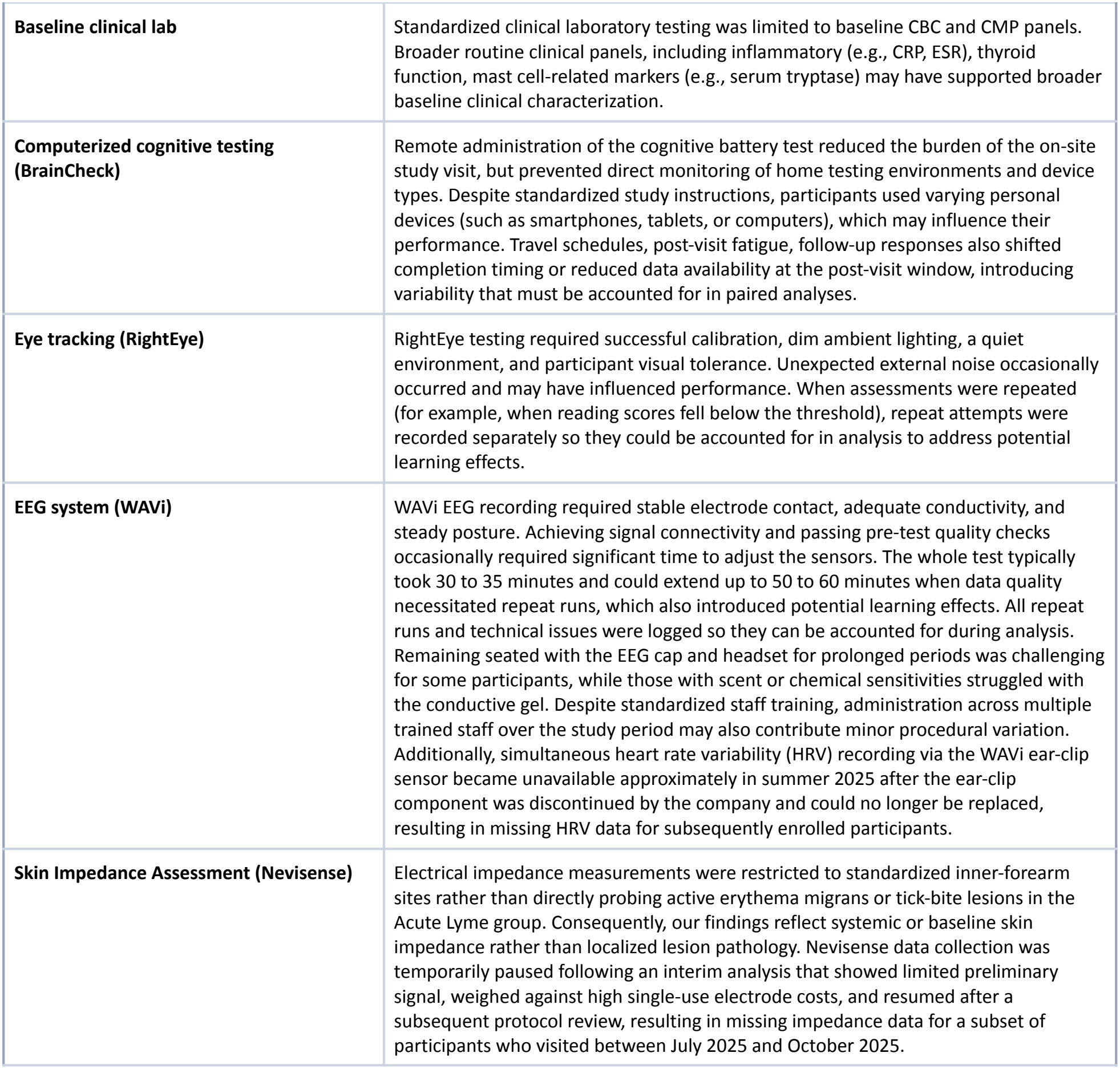
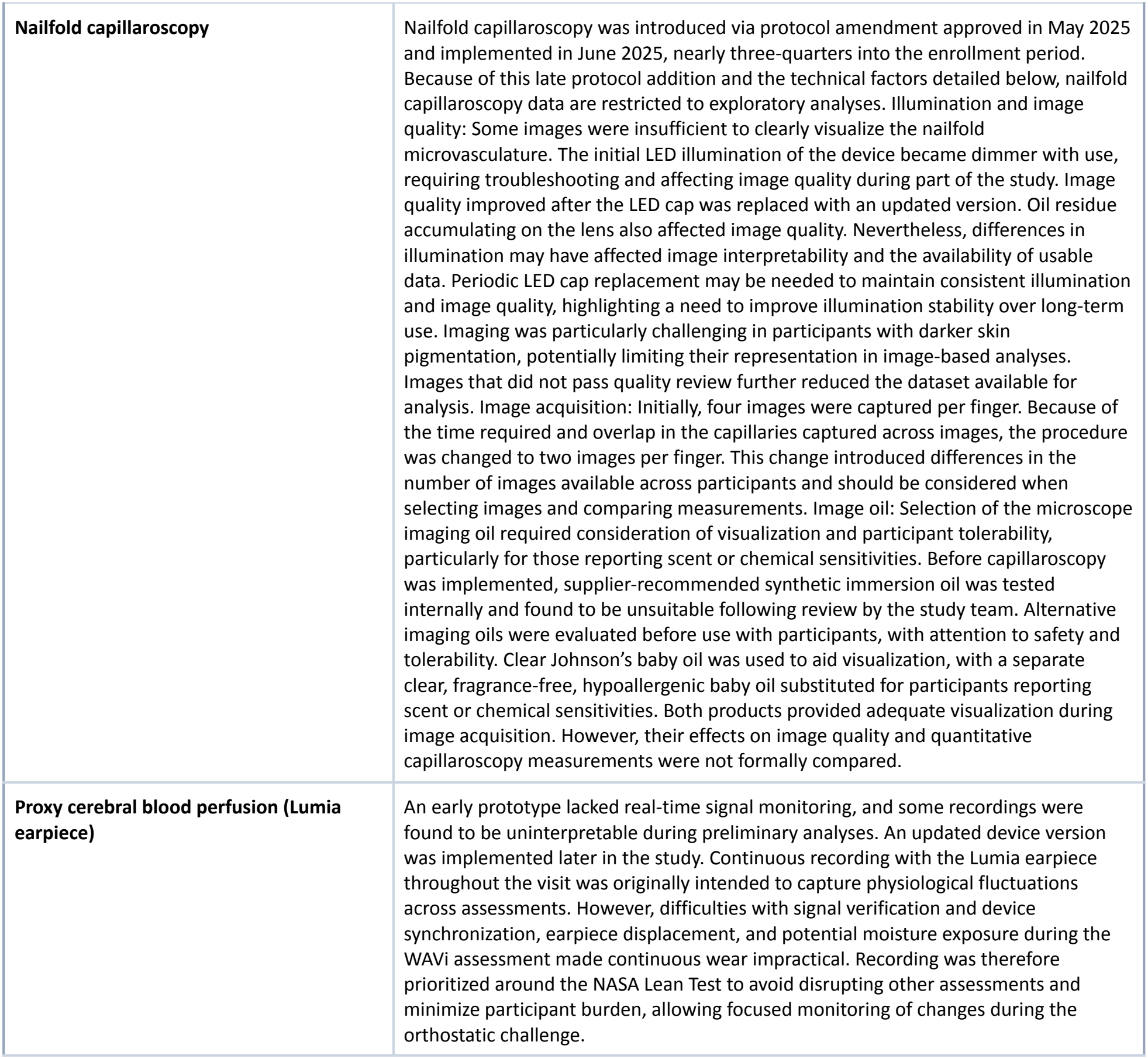
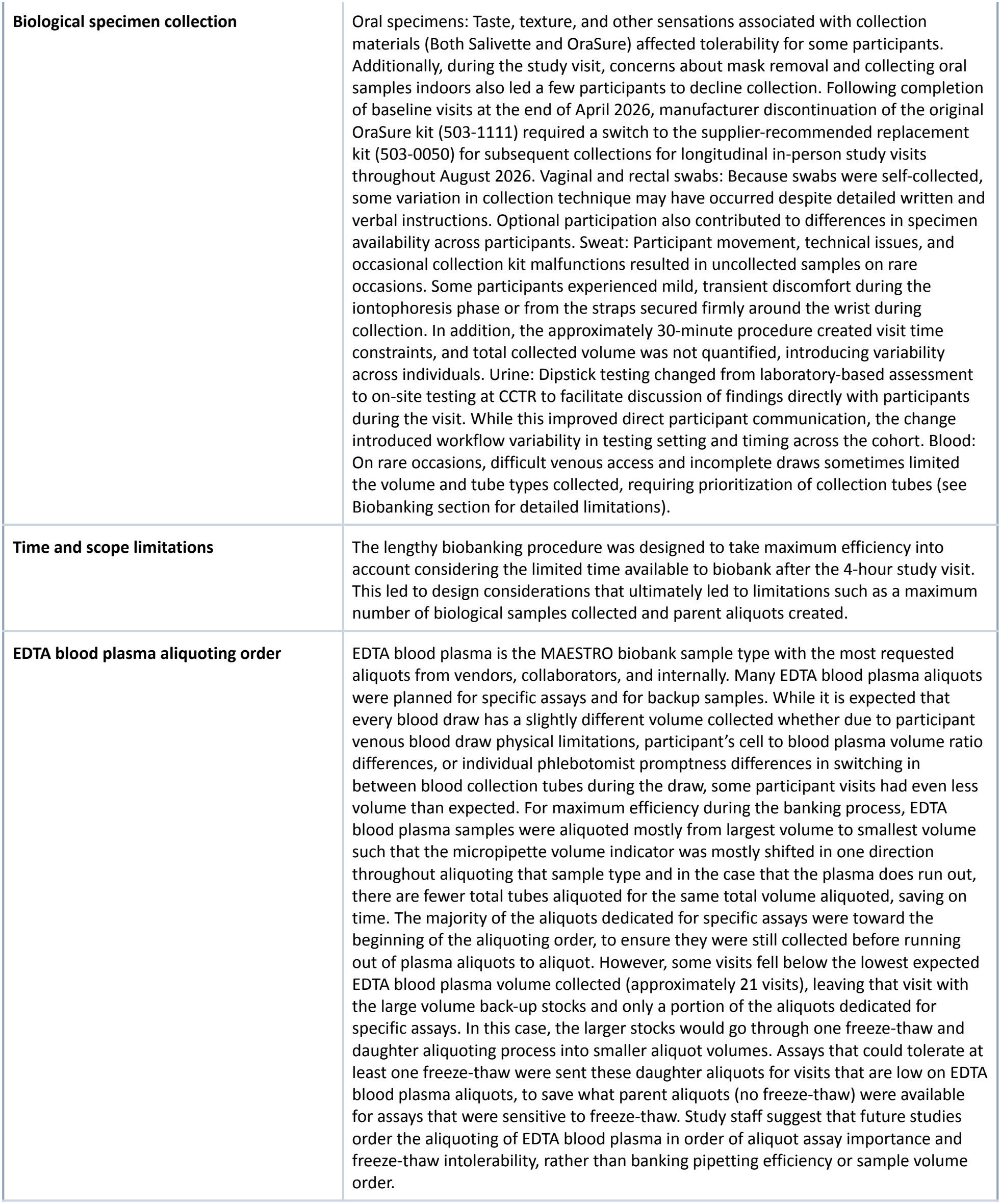
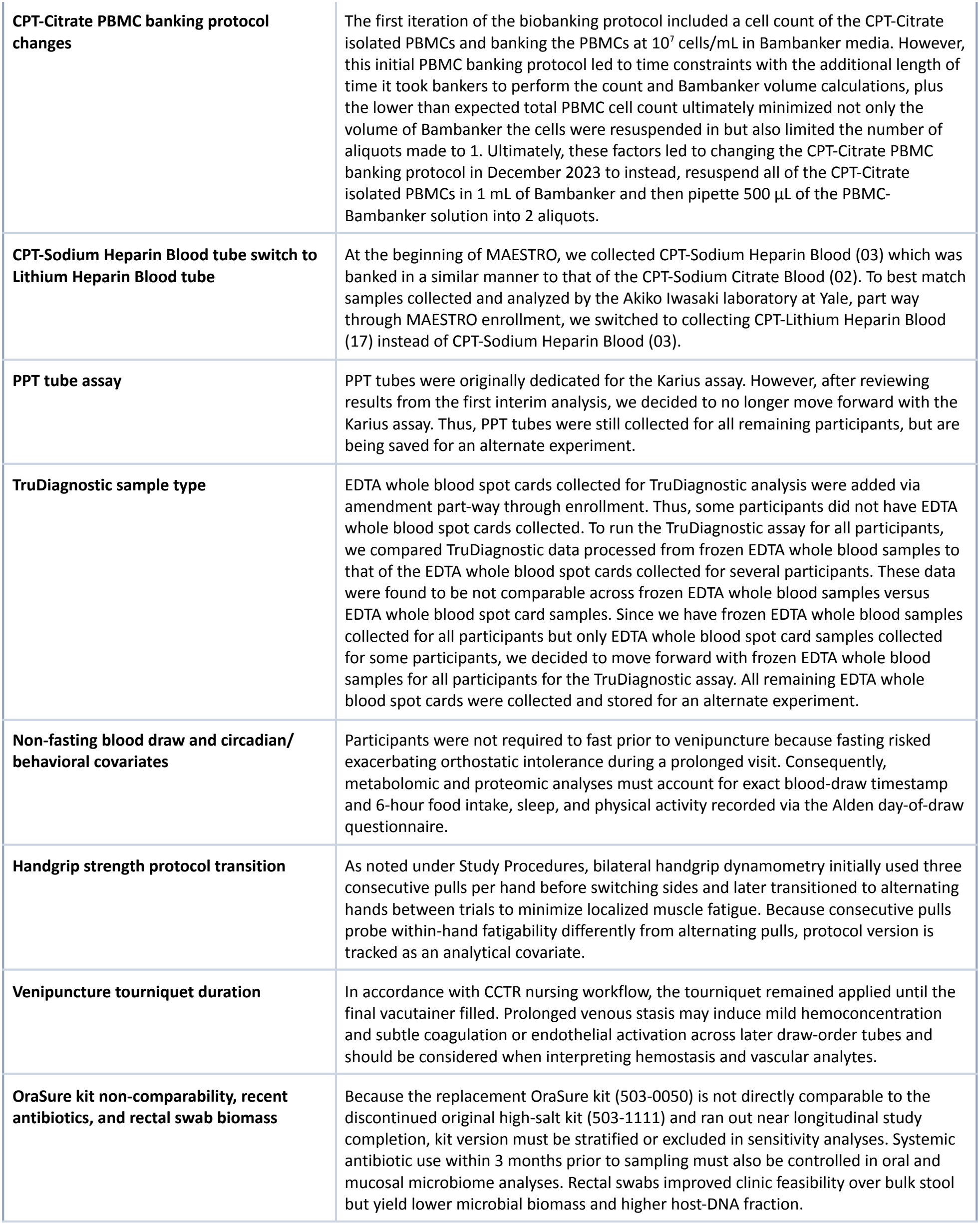
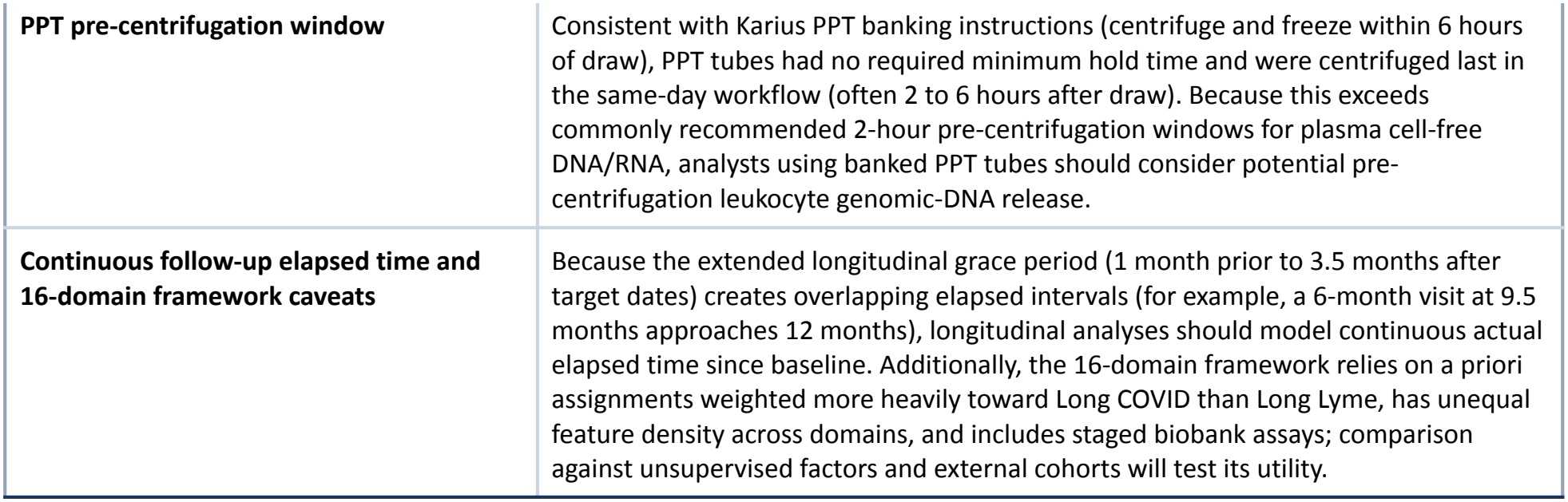
Study Challenges and Limitations.

| **Study Method / Assessment** | **Challenges and Limitations** |
|---|---|
| **Recruitment/ Accessibility and cohort representation** | Travel to MIT and a visit lasting 4-4.5 hours created barriers for severely ill participants unable to travel or tolerate prolonged assessments. Participants with the greatest functional limitations may therefore be underrepresented, limiting generalizability across the full spectrum of illness severity. Enrollment was limited to adults aged 18-65 years. Children, adolescents, and adults older than 65 years were therefore not represented, limiting the extent to which findings can be generalized across age groups. Furthermore, recruitment for the Acute Lyme cohort was smaller than originally targeted despite sustained outreach efforts, limiting subgroup comparisons. Because of this limited sample size, broader multi-omic early-infection comparisons in Acute Lyme will be analyzed as exploratory, alongside a separately funded, pre-specified NIH R01 hypothesis (R01 AI178713) evaluating acute immune predictors of Lyme disease trajectories. Additionally, participants with sequential or overlapping exposures (such as prior recovered Long Lyme followed by SARS-CoV-2-triggered Long COVID) required case-by-case clinical cohort assignment. |
| **Visit scheduling, duration, and sequence** | Given the operating hours of the clinical research center and biobanking laboratory, same-day specimen processing necessitated morning appointments. Early waking and travel can be especially challenging for some participants and may have influenced fatigue or symptoms and overall performance at the visit. In addition, because participants often timed travel and rest to optimize their condition for the appointment and continued baseline medications (apart from optional, nurse-reviewed holds prior to the NASA Lean Test), visit-day measurements may reflect a relatively stable or well-managed state rather than peak symptom burden. All comprehensive assessments occurred in one visit to minimize repeated travel burden. However, accommodating participants' level of tolerance of the study visit, specimen-processing windows, and clinical workflow and staff availability occasionally required adapting the assessment sequence, creating some variations across visits. |
| **Clinical setting, environment, and staffing** | Operating within a shared clinical research facility occasionally required brief delays and room adjustments, and external noise intermittently disrupted assessments requiring quiet testing conditions. Additionally, an unexpected campus-wide REDCap outage temporarily disrupted electronic data capture workflows, resulting in delayed data entry, minor technical malfunctions, and postponed assignment of remote pre-visit neurocognitive assessments (BrainCheck) and surveys. While standardized training was maintained across the study team, administration by multiple assessors over time may have introduced minor procedural variation. |
| **Medical history collection** | Because the study was conducted at a non-hospital academic research institution rather than an integrated healthcare system, researchers did not have direct access to unified electronic medical records (EMRs). Medical histories therefore relied on self-reported questionnaires, interviews, and participant-provided documentation, which complicated verification of prior diagnoses and treatments. |
| **Symptom variability** | Although the study included questionnaires examining certain patterns of symptom variability, such as symptom exacerbation associated with the menstrual cycle, day-to-day symptom fluctuations, including better and worse days, were not systematically assessed. Measurements obtained during study periods may therefore not reflect the full range of symptoms experienced in daily life. |
| **Protocol evolution and staged assessment additions** | Some assessments (including nailfold capillaroscopy, Lumia earpiece, and other study-developed questionnaires) were introduced or modified through protocol amendments after recruitment had already begun. Also, we added anthropometric waist-to-hip ratio, alongside BMI to better characterize body fat distribution and abdominal adiposity.[85] Consequently, participants enrolled during earlier phases of the study did not have the opportunity to complete these later-added measures, resulting in smaller sample sizes and uneven data availability across study periods. When analyzing the data, it is important to distinguish measurements that were not yet part of the study from those missing because participants declined or due to other technical difficulties. |
| **Survey burden** | While extensive questionnaires supported detailed symptom characterization, they required substantial effort from participants, and occasional technical interruptions during REDCap completion required troubleshooting that added to participant and staff burden. Standardized survey items also did not fully capture nuanced context around the complexity of IACI and fluctuating symptom triggers. Although study-developed questionnaires were incorporated to help address this gap, systematically capturing these dynamic experiences remains an ongoing methodological challenge. |
| **Longitudinal follow up** | The 6- and 12-month longitudinal follow-up track was introduced via protocol amendment in March 2024, approximately one-third of the way through baseline enrollment period. At implementation, the permitted follow-up windows had already elapsed for a subset of participants at the 6-month and 12-month time points. These participants were therefore not offered follow-up at the respective time points, so their missing data reflect protocol implementation timing rather than attrition. In addition, among participants invited to follow-up, some did not complete the surveys despite reminders. Participants frequently reported technical difficulties with the REDCap system, including the survey system freezing, unexpectedly closing, or failing to save responses, sometimes requiring them to restart. These difficulties added to participant burden and may have contributed to incomplete survey responses. Although a subsequent protocol amendment extended the assessment grace period to accommodate illness fluctuations and scheduling delays, completing extensive questionnaires and scheduling remote follow-ups placed ongoing demands on participants managing chronic symptoms, alongside substantial coordination requirements for the study team. Repeat in-person longitudinal visits were further constrained because they were prioritized for a subset of participants matched by age and sex to the Acute Lyme cohort. The limited size of the acute cohort, combined with travel distances and the physical burden of repeat travel, restricted the number of matched participants able to return, resulting in incomplete longitudinal in-person visits. |
| **Post visit symptoms/PEM** | Following the lengthy baseline study visit, remote symptom check-ins, including repeat DSQ-PEM administration and tracking of symptoms, were conducted. However, not all participants responded to post-visit follow-up outreach, resulting in missing follow-up and repeat remote cognitive battery data. Although the longitudinal protocol initially included post-visit check-ins on Days 1, 3, and 7 to assess immediate symptom recovery followed by monthly Thrive surveys via REDCap over 12 months, these additional assessments were not sustained due to implementation challenges, technical issues, and participant burden. Because PEM can occur immediately, the following day, or on a delayed and variable timeline, incomplete response rates, variable check-in timing, and discontinuation of the initially planned surveys may have limited systematic capture of its onset, duration, and severity. |
| **Treatment histories and outcomes** | Although follow-up assessments systematically tracked interval changes and interventions tried over the preceding 6 months after the baseline visit, baseline intake did not capture prior detailed IACI related treatment history, durations, and perceived treatment responses (what helped versus what did not) in a similarly structured format. Collecting structured retrospective treatment histories and response outcomes at baseline would further strengthen analyses linking treatment experiences with clinical and molecular profiles. |
| **Baseline clinical lab** | Standardized clinical laboratory testing was limited to baseline CBC and CMP panels. Broader routine clinical panels, including inflammatory (e.g., CRP, ESR), thyroid function, mast cell-related markers (e.g., serum tryptase) may have supported broader baseline clinical characterization. |
| **Computerized cognitive testing (BrainCheck)** | Remote administration of the cognitive battery test reduced the burden of the on-site study visit, but prevented direct monitoring of home testing environments and device types. Despite standardized study instructions, participants used varying personal devices (such as smartphones, tablets, or computers), which may influence their performance. Travel schedules, post-visit fatigue, follow-up responses also shifted completion timing or reduced data availability at the post-visit window, introducing variability that must be accounted for in paired analyses. |
| **Eye tracking (RightEye)** | RightEye testing required successful calibration, dim ambient lighting, a quiet environment, and participant visual tolerance. Unexpected external noise occasionally occurred and may have influenced performance. When assessments were repeated (for example, when reading scores fell below the threshold), repeat attempts were recorded separately so they could be accounted for in analysis to address potential learning effects. |
| **EEG system (WAVi)** | WAVi EEG recording required stable electrode contact, adequate conductivity, and steady posture. Achieving signal connectivity and passing pre-test quality checks occasionally required significant time to adjust the sensors. The whole test typically took 30 to 35 minutes and could extend up to 50 to 60 minutes when data quality necessitated repeat runs, which also introduced potential learning effects. All repeat runs and technical issues were logged so they can be accounted for during analysis. Remaining seated with the EEG cap and headset for prolonged periods was challenging for some participants, while those with scent or chemical sensitivities struggled with the conductive gel. Despite standardized staff training, administration across multiple trained staff over the study period may also contribute minor procedural variation. Additionally, simultaneous heart rate variability (HRV) recording via the WAVi ear-clip sensor became unavailable approximately in summer 2025 after the ear-clip component was discontinued by the company and could no longer be replaced, resulting in missing HRV data for subsequently enrolled participants. |
| **Skin Impedance Assessment (Nevisense)** | Electrical impedance measurements were restricted to standardized inner-forearm sites rather than directly probing active erythema migrans or tick-bite lesions in the Acute Lyme group. Consequently, our findings reflect systemic or baseline skin impedance rather than localized lesion pathology. Nevisense data collection was temporarily paused following an interim analysis that showed limited preliminary signal, weighed against high single-use electrode costs, and resumed after a subsequent protocol review, resulting in missing impedance data for a subset of participants who visited between July 2025 and October 2025. |
| **Nailfold capillaroscopy** | Nailfold capillaroscopy was introduced via protocol amendment approved in May 2025 and implemented in June 2025, nearly three-quarters into the enrollment period. Because of this late protocol addition and the technical factors detailed below, nailfold capillaroscopy data are restricted to exploratory analyses. Illumination and image quality: Some images were insufficient to clearly visualize the nailfold microvasculature. The initial LED illumination of the device became dimmer with use, requiring troubleshooting and affecting image quality during part of the study. Image quality improved after the LED cap was replaced with an updated version. Oil residue accumulating on the lens also affected image quality. Nevertheless, differences in illumination may have affected image interpretability and the availability of usable data. Periodic LED cap replacement may be needed to maintain consistent illumination and image quality, highlighting a need to improve illumination stability over long-term use. Imaging was particularly challenging in participants with darker skin pigmentation, potentially limiting their representation in image-based analyses. Images that did not pass quality review further reduced the dataset available for analysis. Image acquisition: Initially, four images were captured per finger. Because of the time required and overlap in the capillaries captured across images, the procedure was changed to two images per finger. This change introduced differences in the number of images available across participants and should be considered when selecting images and comparing measurements. Image oil: Selection of the microscope imaging oil required consideration of visualization and participant tolerability, particularly for those reporting scent or chemical sensitivities. Before capillaroscopy was implemented, supplier-recommended synthetic immersion oil was tested internally and found to be unsuitable following review by the study team. Alternative imaging oils were evaluated before use with participants, with attention to safety and tolerability. Clear Johnson’s baby oil was used to aid visualization, with a separate clear, fragrance-free, hypoallergenic baby oil substituted for participants reporting scent or chemical sensitivities. Both products provided adequate visualization during image acquisition. However, their effects on image quality and quantitative capillaroscopy measurements were not formally compared. |
| **Proxy cerebral blood perfusion (Lumia earpiece)** | An early prototype lacked real-time signal monitoring, and some recordings were found to be uninterpretable during preliminary analyses. An updated device version was implemented later in the study. Continuous recording with the Lumia earpiece throughout the visit was originally intended to capture physiological fluctuations across assessments. However, difficulties with signal verification and device synchronization, earpiece displacement, and potential moisture exposure during the WAVi assessment made continuous wear impractical. Recording was therefore prioritized around the NASA Lean Test to avoid disrupting other assessments and minimize participant burden, allowing focused monitoring of changes during the orthostatic challenge. |
| **Biological specimen collection** | Oral specimens: Taste, texture, and other sensations associated with collection materials (Both Salivette and OraSure) affected tolerability for some participants. Additionally, during the study visit, concerns about mask removal and collecting oral samples indoors also led a few participants to decline collection. Following completion of baseline visits at the end of April 2026, manufacturer discontinuation of the original OraSure kit (503-1111) required a switch to the supplier-recommended replacement kit (503-0050) for subsequent collections for longitudinal in-person study visits throughout August 2026. Vaginal and rectal swabs: Because swabs were self-collected, some variation in collection technique may have occurred despite detailed written and verbal instructions. Optional participation also contributed to differences in specimen availability across participants. Sweat: Participant movement, technical issues, and occasional collection kit malfunctions resulted in uncollected samples on rare occasions. Some participants experienced mild, transient discomfort during the iontophoresis phase or from the straps secured firmly around the wrist during collection. In addition, the approximately 30-minute procedure created visit time constraints, and total collected volume was not quantified, introducing variability across individuals. Urine: Dipstick testing changed from laboratory-based assessment to on-site testing at CCTR to facilitate discussion of findings directly with participants during the visit. While this improved direct participant communication, the change introduced workflow variability in testing setting and timing across the cohort. Blood: On rare occasions, difficult venous access and incomplete draws sometimes limited the volume and tube types collected, requiring prioritization of collection tubes (see Biobanking section for detailed limitations). |
| **Time and scope limitations** | The lengthy biobanking procedure was designed to take maximum efficiency into account considering the limited time available to biobank after the 4-hour study visit. This led to design considerations that ultimately led to limitations such as a maximum number of biological samples collected and parent aliquots created. |
| **EDTA blood plasma aliquoting order** | EDTA blood plasma is the MAESTRO biobank sample type with the most requested aliquots from vendors, collaborators, and internally. Many EDTA blood plasma aliquots were planned for specific assays and for backup samples. While it is expected that every blood draw has a slightly different volume collected whether due to participant venous blood draw physical limitations, participant’s cell to blood plasma volume ratio differences, or individual phlebotomist promptness differences in switching in between blood collection tubes during the draw, some participant visits had even less volume than expected. For maximum efficiency during the banking process, EDTA blood plasma samples were aliquoted mostly from largest volume to smallest volume such that the micropipette volume indicator was mostly shifted in one direction throughout aliquoting that sample type and in the case that the plasma does run out, there are fewer total tubes aliquoted for the same total volume aliquoted, saving on time. The majority of the aliquots dedicated for specific assays were toward the beginning of the aliquoting order, to ensure they were still collected before running out of plasma aliquots to aliquot. However, some visits fell below the lowest expected EDTA blood plasma volume collected (approximately 21 visits), leaving that visit with the large volume back-up stocks and only a portion of the aliquots dedicated for specific assays. In this case, the larger stocks would go through one freeze-thaw and daughter aliquoting process into smaller aliquot volumes. Assays that could tolerate at least one freeze-thaw were sent these daughter aliquots for visits that are low on EDTA blood plasma aliquots, to save what parent aliquots (no freeze-thaw) were available for assays that were sensitive to freeze-thaw. Study staff suggest that future studies order the aliquoting of EDTA blood plasma in order of aliquot assay importance and freeze-thaw intolerability, rather than banking pipetting efficiency or sample volume order. |
| **CPT-Citrate PBMC banking protocol changes** | The first iteration of the biobanking protocol included a cell count of the CPT-Citrate isolated PBMCs and banking the PBMCs at 10<sup>7</sup> cells/mL in Bambanker media. However, this initial PBMC banking protocol led to time constraints with the additional length of time it took bankers to perform the count and Bambanker volume calculations, plus the lower than expected total PBMC cell count ultimately minimized not only the volume of Bambanker the cells were resuspended in but also limited the number of aliquots made to 1. Ultimately, these factors led to changing the CPT-Citrate PBMC banking protocol in December 2023 to instead, resuspend all of the CPT-Citrate isolated PBMCs in 1 mL of Bambanker and then pipette 500 µL of the PBMC-Bambanker solution into 2 aliquots. |
| **CPT-Sodium Heparin Blood tube switch to Lithium Heparin Blood tube** | At the beginning of MAESTRO, we collected CPT-Sodium Heparin Blood (03) which was banked in a similar manner to that of the CPT-Sodium Citrate Blood (02). To best match samples collected and analyzed by the Akiko Iwasaki laboratory at Yale, part way through MAESTRO enrollment, we switched to collecting CPT-Lithium Heparin Blood (17) instead of CPT-Sodium Heparin Blood (03). |
| **PPT tube assay** | PPT tubes were originally dedicated for the Karius assay. However, after reviewing results from the first interim analysis, we decided to no longer move forward with the Karius assay. Thus, PPT tubes were still collected for all remaining participants, but are being saved for an alternate experiment. |
| **TruDiagnostic sample type** | EDTA whole blood spot cards collected for TruDiagnostic analysis were added via amendment part-way through enrollment. Thus, some participants did not have EDTA whole blood spot cards collected. To run the TruDiagnostic assay for all participants, we compared TruDiagnostic data processed from frozen EDTA whole blood samples to that of the EDTA whole blood spot cards collected for several participants. These data were found to be not comparable across frozen EDTA whole blood samples versus EDTA whole blood spot card samples. Since we have frozen EDTA whole blood samples collected for all participants but only EDTA whole blood spot card samples collected for some participants, we decided to move forward with frozen EDTA whole blood samples for all participants for the TruDiagnostic assay. All remaining EDTA whole blood spot cards were collected and stored for an alternate experiment. |
| **Non-fasting blood draw and circadian/behavioral covariates** | Participants were not required to fast prior to venipuncture because fasting risked exacerbating orthostatic intolerance during a prolonged visit. Consequently, metabolomic and proteomic analyses must account for exact blood-draw timestamp and 6-hour food intake, sleep, and physical activity recorded via the Alden day-of-draw questionnaire. |
| **Handgrip strength protocol transition** | As noted under Study Procedures, bilateral handgrip dynamometry initially used three consecutive pulls per hand before switching sides and later transitioned to alternating hands between trials to minimize localized muscle fatigue. Because consecutive pulls probe within-hand fatigability differently from alternating pulls, protocol version is tracked as an analytical covariate. |
| **Venipuncture tourniquet duration** | In accordance with CCTR nursing workflow, the tourniquet remained applied until the final vacutainer filled. Prolonged venous stasis may induce mild hemoconcentration and subtle coagulation or endothelial activation across later draw-order tubes and should be considered when interpreting hemostasis and vascular analytes. |
| **OraSure kit non-comparability, recent antibiotics, and rectal swab biomass** | Because the replacement OraSure kit (503-0050) is not directly comparable to the discontinued original high-salt kit (503-1111) and ran out near longitudinal study completion, kit version must be stratified or excluded in sensitivity analyses. Systemic antibiotic use within 3 months prior to sampling must also be controlled in oral and mucosal microbiome analyses. Rectal swabs improved clinic feasibility over bulk stool but yield lower microbial biomass and higher host-DNA fraction. |
| **PPT pre-centrifugation window** | Consistent with Karius PPT banking instructions (centrifuge and freeze within 6 hours of draw), PPT tubes had no required minimum hold time and were centrifuged last in the same-day workflow (often 2 to 6 hours after draw). Because this exceeds commonly recommended 2-hour pre-centrifugation windows for plasma cell-free DNA/RNA, analysts using banked PPT tubes should consider potential pre-centrifugation leukocyte genomic-DNA release. |
| **Continuous follow-up elapsed time and 16-domain framework caveats** | Because the extended longitudinal grace period (1 month prior to 3.5 months after target dates) creates overlapping elapsed intervals (for example, a 6-month visit at 9.5 months approaches 12 months), longitudinal analyses should model continuous actual elapsed time since baseline. Additionally, the 16-domain framework relies on a priori assignments weighted more heavily toward Long COVID than Long Lyme, has unequal feature density across domains, and includes staged biobank assays; comparison against unsupervised factors and external cohorts will test its utility. |

#### Alden Scientific Considerations

The MAESTRO study follows plasma and whole blood collection and preservation protocols aligned with Alden Scientific (Cambridge, MA, USA) and other large multi-omic sample sets to maximize comparability to reference data. Venous plasma was isolated from whole blood collected in lavender EDTA tubes following Alden Scientific and DigitalMe-aligned workflows [87] to support generation of multi-omic (proteomic and metabolomic) data comparable to large public population reference datasets such as the UK Biobank.[95,96] Whole blood was preserved in PAXgene tubes to support next-generation sequencing, including whole-genome and RNA sequencing.

#### Codes & Labels

All collected and banked specimens were labeled with the study name, cohort, a deidentified participant identity number, visit number, date of collection and the sample ID, including collected sample type, blood-specific sample subtype, parent aliquot, and daughter aliquot information (Figure 5, Supplemental Tables 2.1 and 2.2). All sample tubes remained closed during labeling to minimize risk of contamination. Sample labels are generated via the following tables (companion eLabNext label templates (Supplemental Tables 3, 4, and 5). Sample labels were uploaded to the eLabNext inventory software and printed using a Zebra label printer (model ZD621). The eLabNext system automatically generated a unique QR code for each sample created.

**Figure 5.**
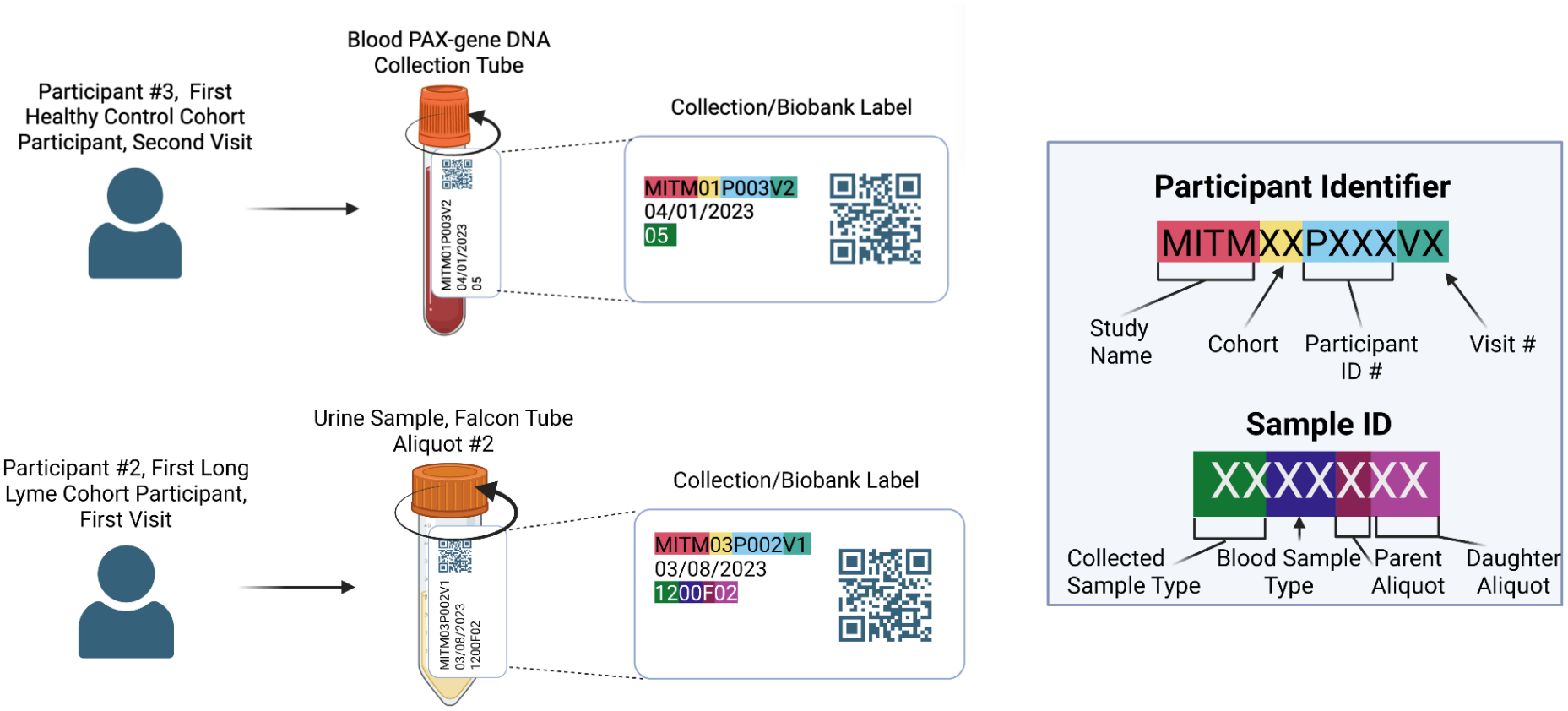
Sample Label Protocol Schematic.

#### Electronic Inventory System

After test-using several electronic inventory system software, eLabNext was selected for the MAESTRO biobank electronic inventory system. Within the eLabNext system all generated samples’ history is tracked by user, action, and location indefinitely (including archived samples).

### Biological Specimen Processing, Handling, and Storage

SST was processed for a Comprehensive Metabolic Panel [CMP] (#13) and CBC + Diff (#14) tubes were sent directly from the CCTR to the MIT Health Laboratory for immediate medical laboratory processing and analyses.

The remaining specimens were transported from the CCTR to the Tal Research Group laboratory (5-minute walk on campus) in biohazard labeled coolers and subsequently processed and banked using aseptic cell-culture sterile technique.

Complete and accurate records for receiving, handling, processing and storage were maintained for all participants and sample types. Any unexpected observations or deviation from the biobanking protocol was recorded. The following collected biological samples’ processing and banking are outlined below (Figure 6) with the complete biobanking protocol as performed step by step in supplemental documents (Supplemental Document 2).

**Figure 6.**
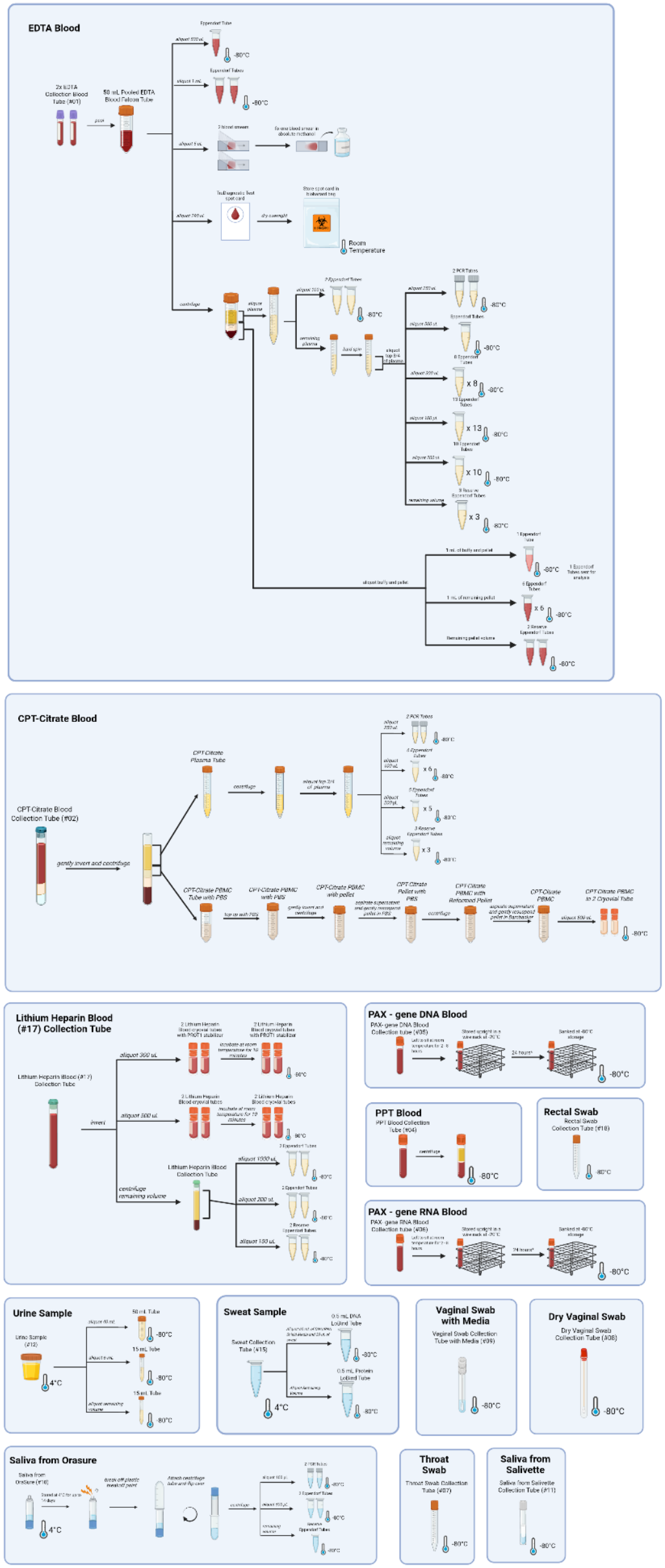
Biobanking Protocol Schematic.

#### K2 EDTA Blood (#01) (2x tubes)

EDTA blood samples were collected in two separate EDTA collection tubes. Both tubes were gently inverted 8-10 times and then pooled into one 50 mL falcon tube. 500 μL of the EDTA whole blood was then aliquoted into 1 Eppendorf tube (Eppendorf, Hamburg, Germany) and 1 mL of EDTA whole blood was aliquoted into each of 2 Eppendorf tubes.

300 μL of the whole blood from the pooled EDTA blood tube was set aside for making blood smears and a dried blood-spot card in the chemical hood. First, 5 μL of whole EDTA blood was pipetted on each pre-labeled slide. Then, another slide was pushed at a 30-45° angle up to the blood drop, and was then pushed towards the unfrosted end of the lower slide to create a blood smear, ensuring that the smears had a feathered edge. The thin smears were left to dry. One of the smears was fixed by slowly dipping 6 times in absolute methanol within the chemical hood. Once done, the slide was left to dry in the chemical hood.

A blood-spot card was unfolded in the chemical hood and laid flat on top of 3 layers of paper towels. 290 μL of whole blood was slowly pipetted onto the spot card. The blood was allowed to spread out for 1 minute and was tilted while wet if needed to ensure that it spread to the edges of the spot. The blood spot card was left to dry overnight at room temperature.

Once the blood spot card was dry, the card was folded over along the perforated edge to protect the blood spot, taking care not to fold the blood spot itself. The blood spot card was then banked at room temperature.

The remainder of the pooled EDTA blood 50 mL falcon tube was centrifuged at 300 RCF (g) for 15 minutes to separate the plasma, buffy, and cell pellet layers. The buffy layer above the pellet of each pooled EDTA collection tube was not disturbed as plasma from the pooled EDTA 50 mL tube was moved into a separate 15 mL tube. 100 μL of this plasma was aliquoted into each of 2 Eppendorf tubes. The remaining plasma was centrifuged at 1500 RCF (g) for 10 minutes. Afterwards, the now platelet-poor plasma (plasma from the top ¾ of the 15 mL plasma tubes) were allotted into the following aliquots: 250 μL was allotted into each of 2 PCR tubes, 500 μL was allotted into 1 Eppendorf tube, 300 μL was allotted into each of 8 Eppendorf tubes, 100 μL into each of 13 Eppendorf tubes, and 200 μL into each of 10 Eppendorf tubes. Any remaining volume could be allotted into 3 “reserve” Eppendorf tubes.

The remaining buffy layer and pellet from the pooled EDTA blood tube were aliquoted from the top down. The first aliquot contained 1 mL of the remaining plasma buffy layer and start of the pellet layer and was aliquoted in an Eppendorf tube. 1 mL of remaining EDTA pellet was allotted into each of 6 Eppendorf tubes, and up to 1.5 mL of the remaining volume of pellet was allotted into each of 2 reserve Eppendorf tubes.

All EDTA blood parent aliquots were stored on dry ice until they were banked in −80°C storage.

#### CPT-Citrate Blood (#02)

The CPT-Citrate collection tube was gently inverted 8-10 times to remix the sample and then centrifuged at 1500 RCF (g) for 20 minutes at room temperature. Plasma from the CPT-Citrate collection tube was moved to a 15 mL falcon tube, leaving approximately ¼ inch (0.6 cm) of the plasma as a buffer for the PBMC layer in the collection tube. Then, the remaining buffy layer of plasma and PBMCs was moved to a 50 mL falcon tube already containing 20 mL of sterile PBS. The CPT-Citrate collection tube was washed with 1 mL of PBS, and moved into the 50 mL falcon tube to capture any remaining PBMCs from the collection tube. The CPT-Citrate PBMC tube was brought to a total volume of 50 mL with sterile PBS. This 50 mL tube was gently inverted 5 times to suspend cells.

The CPT-Citrate PBMC tube was centrifuged at 300 RCF (g) for 15 minutes. Afterwards, the supernatant from the CPT PBMC tube was aspirated. The pellet was loosened and resuspended in 10 mL sterile PBS, and cells were mixed by inverting the tube 5 times. The CPT-Citrate PBMC tube was centrifuged at 300 RCF (g) for 10 minutes to reform the pellet. The supernatant from the CPT-Citrate PBMC tube was promptly aspirated without disturbing the cell pellet. Then the pellet was loosened and resuspended in 1 mL of Bambanker Cell freezing medium (Bulldog Bio Inc.) to reduce viable cell death. 500 µL of the suspension was allotted into 2 cryovials. CPT-Citrate PBMC cryovial tubes were stored in a Mr. Frosty Freezing Container (Thermo Fisher) at −80°C for 24 - 72 hours before being transferred to a liquid nitrogen tank for long term storage.

The plasma from the CPT-Citrate tube was centrifuged at 1500 RCF for 10 minutes. Platelet poor plasma from the top ¾ of the CPT-Citrate Plasma volume was allotted into parent aliquots; from the first 3/4ths of CPT-Citrate Plasma, 250 μL was allotted into 2 PCR tubes, 100 μL was allotted into 6 Eppendorf tubes, 200 μL was allotted into 5 Eppendorf tubes, and the remaining volume was allotted into 3 reserve Eppendorf tubes. All CPT-Citrate Plasma aliquots were banked in −80°C storage.

#### Lithium Heparin Blood (#17)

At the beginning of MAESTRO, we collected CPT-Sodium Heparin Blood. To best match samples collected and analyzed by the Akiko Iwasaki laboratory at Yale, part way through MAESTRO enrollment, we switched to collecting Lithium Heparin Blood instead.

The Lithium Heparin Blood collection tube was gently inverted 8-10 times to mix well. 300 μL of whole blood from the Lithium Heparin Blood collection tube was transferred into the 2 cryovial tubes, each containing 420 μL of PROT1 Proteomic Stabilizer (SMART TUBE Inc, Las Vegas, NV, USA). The Lithium Heparin whole blood and PROT1 stabilizer was pipetted up and down 5 times to mix well inside the cryovial tube. The 2 cryovial tubes containing whole blood and PROT1 stabilizer were allowed to incubate at room temperature for 10 minutes. 500 μL of whole blood from the Lithium Heparin Blood collection tube was transferred to 2 additional cryovials. After the incubation period, all four cryovial tubes were immediately placed on dry ice until they were banked at −80°C. The Lithium Heparin Blood collection tube was then recapped and centrifuged at 650 RCF for 10 minutes at RT. The plasma fraction of the Lithium Heparin Blood collection tube was aliquoted with, 1000 μL into 2 Eppendorf tubes, 200 μL into 2 Eppendorf tubes, 100 μL into 4 Eppendorf tubes, and the remaining plasma volume into 2 reserve Eppendorf tubes. The rest of the Lithium Heparin Blood collection tube was discarded. All plasma samples were then placed on dry ice until they were banked at −80°C.

#### Blood from Plasma Preparation Tubes (#04)

PPT tubes were centrifuged at the end of the same-day processing within 6 hours of draw at 1100 RCF (g) for 10 minutes. PPT blood collection tubes were then promptly banked in −80°C storage.

#### PAX-gene DNA Blood (#05)

PAX-gene DNA collection blood tubes were left to sit at room temperature for a minimum of 2 hours and a maximum of 8 hours. Afterwards, the PAX-gene DNA tubes were stored upright in a wire rack at -20°C. On the next business day (24-72 hours later), PAX-gene DNA collection blood tubes were banked in −80°C storage, stored upright in a wire rack.

#### PAX-gene RNA Blood (#06)

PAX-gene RNA collection blood tubes were left to sit at room temperature for a minimum of 2 hours and a maximum of 8 hours. Afterwards, the PAX-gene RNA tubes were stored upright in a wire rack at -20°C. On the next business day (24-72 hours later), PAX-gene RNA collection blood tubes were banked in −80°C storage, stored upright in a wire rack.

#### Throat Swab (#07)

All throat swab collection samples were stored at 4°C or in a cooler with a frozen ice pack until banked in −80°C storage.

#### Dry Vaginal Swab (#08)

All dry vaginal swab collection samples were stored at 4°C or in a cooler with a frozen ice pack until banked in −80°C storage.

#### Vaginal Swab with Media (#09)

All vaginal swab + media collection samples were stored at 4°C or in a cooler with a frozen ice pack until banked in −80°C storage.

#### Oral Mucosal Transudate (OMT) from OraSure (#10)

OraSure Oral Mucosal Transudate (OMT) collection tubes were stored at 4°C for up to 14 days following collection. OraSure samples were processed and banked within 14 days of collection. OraSure collection tubes were held with the plastic breakoff point facing upward. The plastic breakoff point was broken off and a plastic centrifuge tube was attached. OraSure tubes are flipped back with the collection tube side facing upward and the centrifuge tube side facing downward. OraSure samples were centrifuged at 1500 RCF (g) x 8 minutes to allow the sample to collect into the centrifuge tube. Centrifuged tubes were not left to sit for more than 5-10 minutes prior to downstream processing. Afterwards, 100 μL of OraSure OMT was allotted into 2 PCR tubes, 500 μL was allotted into 2 eppendorf tubes, and up to 1.5 mL of the remaining volume was stored in the reserve eppendorf tube. All OraSure OMT parent aliquots were banked in −80°C storage.

#### Saliva from Salivette (#11)

All Salivette collection tubes were stored at 4°C or in a cooler with a frozen ice pack until banked in −80°C storage.

#### Urine (#12)

Urine samples were stored at 4°C until ready to process on the same-day. The urine collection cup was moved from 4°C to room temperature. Once the sample had just warmed to room temperature, the urine was resuspended using a serological pipette. 40 mL of urine was allotted to a 50 mL Falcon tube, 6 mL of urine was allotted to a 15 mL Falcon tube, and up to 15 mL of the remaining sample volume was transferred to a 15 mL tube. All parent aliquots were banked in −80°C storage.

#### Sweat (#15)

Sweat samples were stored at 4°C until ready to process on the same day. 60 μL of DNA/RNA shield media was allotted into a 0.5 mL DNA LoBind tube. 20 μL of the sweat sample was added directly into the DNA/RNA shield media (Zymo Research Corporation, Irvine, CA, USA) in the 0.5 mL DNA LoBind tube (Eppendorf) and mixed by triturating. The remaining volume of the sweat sample was allotted into a reserve Protein LoBind 0.5 mL tube (Eppendorf) without additives. All sweat samples were kept on ice to ensure protein viability until samples were banked in −80°C storage.

#### Rectal Swab (#18)

Rectal Swab collection samples were stored at 4°C or in a cooler with a frozen ice pack until banked in −80°C storage.

Downstream sample analyses for all of the biological samples can be found in Table 3. Additional banked MAESTRO samples without pre-determined analyses can be found in Supplemental table 6.

### Biobanker Training, Batch-Effect Controls, and Specimen Shipment

#### Biobanker Training

All biobankers went through the following extensive training prior to independently biobanking MAESTRO samples. The full training process often takes 2-4 weeks to complete, partially depending on the MAESTRO study visit schedule, which provides samples for biobanking procedure attempts.

After all required MIT online ATLAS training for access to the laboratory space have been completed and laboratory access has been granted, the trainee goes through the following MAESTRO biobanking procedure training process.

1. The trainee reviews the MAESTRO Codes & Labels system and the full Biobanking Protocol document electronically with guidance from their MAESTRO biobanker trainer (Biobanking Supplemental Document 2).
2. The trainee watches one full biobanking procedure performed by a biobanker.
3. The trainee attempts the biobanking procedure with direct guidance and supervision from a MAESTRO biobanker trainer. Any mistakes will be identified and any questions will be answered by the MAESTRO biobanker trainer.
4. The MAESTRO biobanker trainer determines if (a) the trainee needs another attempt at the biobanking procedure or if (b) the trainee is ready for a MAESTRO biobanker sign-off attempt. If (a), step 4 is repeated. If (b), see if the trainee feels ready and move onto step 6. The MAESTRO biobanker trainer determines this by assessing the trainee’s physical biobanking skills and quality, adherence to the protocol, honesty, trust, sample consistency, biobanking troubleshooting skills, and understanding of when to ask for assistance or guidance.
5. The trainee attempts the MAESTRO biobanker sign-off procedure with a different MAESTRO biobanker trainer (examiner) who’s approved to do MAESTRO biobanker sign-offs. A trainee will have a maximum of two attempts to pass the sign-off procedure. Prior to the start of the sign-off procedure, the trainee is briefed on the entire sign-off procedure and the potential outcomes by the examiner. During the sign-off procedure, trainees will not have any intervention by the examiner during the full biobanking attempt unless something they are doing is unsafe for the trainee/examiner or may compromise a sample. In which case, the examiner will step-in. However, throughout the procedure trainees may ask the trainer simple non-fundamental questions, which will be answered by the examiner. Simple non-fundamental questions are allowed for the following reasons.
  - In the case of an undergraduate researcher, biobanking is always performed with supervision.
  - To encourage transparency and continued learning in biobankers.
  - Maintain sample integrity.

However, any fundamental questions asked by the trainee will be answered by the examiner, but also quietly noted by the examiner and considered the same as a step-in. At the end of the sign-off attempt, the trainee and examiner will review the trainee’s biobanking sign-off performance, during which notification of pass or fail will be delivered. A “fail with re-attempt after thorough review of mistakes” will be given if the examiner needs to step-in or answer a fundamental question 1-2 times. During the re-attempt, the trainee would be specifically observed on the portions relevant to the comments given in the first attempt. Depending on the degree of situational safety and severity, the examiner will step-in or answer a fundamental question up to a maximum of 3 times, in which on the third step-in or fundamental question asked during the biobanking attempt, the MAESTRO biobanker sign-off procedure will automatically end early with a result of “fail with required re-training”, moving back to step 3 or 4.

After notification of “pass”, “fail with re-attempt after thorough review of mistakes”, or “fail with required re-training”, the examiner will thoroughly review all simple questions asked, all fundamental questions asked, and all step-in situations. It is common for a trainee to pass on the first or second attempt of the biobanking sign-off.

All MAESTRO biobanker trainers are seasoned biobankers and have been approved to be a biobanker trainer by the MAESTRO biobank manager.

All MAESTRO biobanking procedure examiners are MAESTRO biobanker trainers that have an additional approval process performed by the MAESTRO biobank manager. Prerequisite for the process includes consistently high biobanking and biobanking training quality. The process involves attempting at least one trainee’s sign-off in parallel to the MAESTRO biobank manager. To become an examiner, 100% overlap in identification of trainee mistakes, sign-off attempt notes, reasoning behind fundamental versus non-fundamental questions, and reasoning behind pass/fail during biobanker training with the MAESTRO biobank manager must be met.

#### Batch Effect Control Samples

Several assays in the MAESTRO study have known potential batch effects and some assays have suspected batch effects. When possible, samples for assays that have known or suspected batch effects were sent in one batch to minimize the risk of batch effects. To understand the extent of batch effect in all assays with suspected batch effect, we collected, banked, and aliquoted additional technical replicate samples from four healthy control participants. Technical replicate samples remained blinded to vendors and collaborators until at least after their assay data was collected.

#### Specimen Shipment

Biobanked samples used in experiment or analysis by collaborators and outsourced industry providers were shipped using the following guidelines. Any shipment of biobanked samples has a corresponding manifest that lists the samples included and was recorded in the eLabNext electronic inventory system. Shipment of biobanked specimens consisted of pulling sample information from the eLabNext biobank software, physically sourcing all de-identified samples intended for shipment from the physical inventory while ensuring any frozen samples are put onto dry ice, shipping samples and manifest using World Courier, and confirming successful receipt of samples from the recipient. Any samples stored frozen were shipped on dry ice.

## Statistical Analysis Strategy

### Discovery Scope and Analytical Architecture

MAESTRO was designed as a high-dimensional, deep-phenotyping observational discovery study prioritizing multi-compartment biological depth within the same individuals over narrower measurements across a larger population. Because measured physiological, neurocognitive, and molecular variables far exceed the cohort sample size (p >> n) and several assessments evolved across the multi-year enrollment window (Table 4), we are distinguishing the primary full-cohort discovery plans from what is exploratory and hypothesis generating in scope. Primary comparative analyses will focus on consistently collected in-person and remote biometrics, baseline PROs, and full-cohort blood and plasma biomolecular profiling across the primary study arms (Long COVID, Long Lyme, and controls). Modalities introduced through mid-study amendments, affected by hardware transitions (including nailfold capillaroscopy, Lumia earpiece, Nevisense pause, discontinued WAVi PPG HRV, mid-study WHR/sweat/PRO additions), or collected in smaller enrollment arms (Suspected Lyme; Table 4) will be analyzed within a dedicated exploratory scope so they do not confound or penalize multiplicity control in primary full-cohort analyses. Wherever manual quality rating is required (such as nailfold capillaroscopy), raters will be kept blinded to cohort labels.

### Dimensionality Reduction and Analytical Framework

To avoid unstructured pairwise testing across tens of thousands of raw analytes, high-dimensional datasets will be compressed into tractable lower-dimensional representations along two parallel tracks, keeping objective biometric and biomolecular profiles separate from PROs during feature reduction:

1. **Curated Funnel (Primary Framework):** Literature guided mechanistic domain dimensionality reduction into continuous participant-level scores across the 16 pre-defined mechanistic biological domains (Table 1), with each primary objective feature assigned to a single domain to prevent artificial cross-domain overlap in Aim 3. This track also incorporates pathway-level summaries for gene-mappable molecular layers (proteomics, whole-blood RNA-seq, and autoantibody targets) and within-person dynamic change metrics across the 10-minute NLT perturbation.
2. **Unsupervised Funnel (Parallel Data-Driven Track):** Multivariate latent-factor and clustering methods (such as PCA and Multi-Omics Factor Analysis [MOFA+] [97]) will be applied to objective biometric and multi-omic matrices to capture shared and modality-specific axes of variation without prior biological or diagnostic assumptions.

Running both funnels in parallel preserves statistical power while allowing assessment of concordance between literature-grounded domains and data-driven structure. Because unsupervised reduction prioritizes dominant sources of overall variance (such as age, sex, or diurnal phase) and can obscure subtler disease-specific signals, targeted supervised cohort-comparative and symptom-linked models will also be evaluated alongside these funnels using grouped internal resampling to guard against overfitting. Candidate leads identified through any track will be retained for downstream evaluation, with concordant or cross-domain signals prioritized for external replication.

### Study Aims

#### • Aim 1 (Quantitative Characterization)

Participants will be quantitatively characterized across in-person and remote biometrics (physiological, neurocognitive, and physical) and dimensionality-reduced biomolecular (multi-omic) profiles in the context of the 16 pre-defined, literature-grounded mechanistic biological domains (Table 1) as well as parallel unsupervised clustering approaches of the objective metrics. Staged multivariable models will map how reduced biomolecular signatures relate to accessible objective biometrics before introducing any PROs. Each study participant will have a quantitative characterization of key objective metrics (both those indicated in Table 1, as well as those found in the data driven unsupervised clustering). A further exploratory analysis will then link the objective layers to validated PROs and clinical history to identify any objective measures that track with lived symptom burden and if those measures can separate patients who appear clinically similar by symptoms alone. Associations will be evaluated bidirectionally across objective and symptom layers without implying causal directionality.

#### • Aim 2 (Domain Dysregulation)

Evaluating the 16 curated mechanistic domains (Table 1) as the primary framework alongside parallel unsupervised clustering of the objective biometric and multi-omic metrics, analyses will test whether Long COVID and/or Long Lyme participants carry a higher frequency of individual dysregulated domains and a greater overall per-participant burden of dysregulated domains than controls. Each domain will be summarized as a continuous score per participant and evaluated against reference thresholds, alongside continuous score distributions and threshold-sensitivity analyses across completed full-cohort readouts, with staged biobank assays incorporated in subsequent versioned releases. To account for heterogeneity within the control arm (which includes participants recovered from prior COVID-19, recovered from prior Lyme disease, and individuals without known prior infection), sensitivity analyses will examine domain scores and dysregulation rates across control subgroups where subgroup sample sizes permit.

#### • Aim 3 (Co-Occurrence and Subtypes)

Assigning each primary feature to exactly one domain eliminates artificial correlation caused by shared variables, although non-overlapping feature sets do not imply statistical independence between biological domains (which may share upstream physiological or environmental drivers). Within the chronic IACI cohorts, Aim 3 therefore tests whether pairs or subsets of dysregulated domains co-occur more frequently than expected under a null model of conditional marginal independence, and compares shared versus infectious trigger-specific subtypes across Long COVID and Long Lyme. For example, co-occurrence across Domain 3 (epigenetic and IgG glycan aging clocks, clonal hematopoiesis, inflammaging), Domain 5 (lymphocyte senescence, CD38 and CCL5-CCR5 activation, repertoire contraction), and Domain 9 (mitochondrial and mitophagy stress) evaluates whether a coordinated accelerated immune-aging pattern co-occurs in chronic IACI more often than expected without inferring causal direction; sensitivity stratifications adjusting for latent cytomegalovirus (CMV) serostatus (Domain 1) and sex-steroid and menopausal context (Domain 15) will be evaluated with those conditioning domains held out of the tested co-occurrence set. Because controls are expected to have lower marginal dysregulation rates, this would limit power to estimate co-occurrence within controls alone, Aim 3 analyses will distinguish elevated marginal prevalence from genuine cross-domain coupling, and an absence of detectable co-occurrence among controls will not be interpreted as evidence that those domains are uncoupled in recovered individuals.

#### • Nested Longitudinal (Illness Trajectories)

Longitudinal analyses will characterize approximately 6- and 12-month symptom and functional trajectories across cohorts. Within the Acute Lyme cohort, analyses will investigate acute immune and biomolecular predictors of recovery versus persistent illness trajectories; this includes a separately funded NIH R01 study (R01 AI178713) with a pre-specified hypothesis on acute immune predictors of Lyme disease trajectories, alongside broader exploratory longitudinal profiling given the smaller Acute Lyme enrollment and absence of an acute COVID-19 arm.

#### Contextual Modifiers and Confounder Strategy

Given the cohort sample size, covariates will not be entered jointly into saturated multivariable models. Instead, biological and contextual modifiers will be handled through a tiered, parsimonious strategy: (1) Core primary adjustment covariates limited to age, biological sex, and technical or protocol-version indicators were associated with assay variance, plus family or household random effects or cluster-robust standard errors to account for within-pair non-independence among the subset of related or cohabiting participants; (2) Modality-specific targeted covariates applied only to biologically relevant layers (for example, blood-draw timestamp and 6-hour food and sleep covariates for diurnal plasma proteomics and metabolomics; systemic antibiotic exposure within 3 months strictly for mucosal microbiome layers; and time since index infection for chronic-arm comparisons); and (3) Dedicated exploratory and sensitivity models evaluating sex-by-cohort interactions, endocrine and menopausal context, active medications and supplements (to distinguish treatment-managed stability from biological recovery), seasonal variation, and paired within-household contrasts.

### External Reference Integration and Circadian Proteomic Modeling (Alden Scientific Collaboration)

Modest cohort sizes, clinical heterogeneity across IACI, and limited prior multimodal baselines create substantial reference-estimation variance when interpreting high-dimensional omics data. Core blood and plasma platforms in MAESTRO were therefore selected for comparability to large external reference cohorts, including the UK Biobank (approximately 500,000 participants for Nightingale NMR metabolomics [96] and approximately 54,000 participants in the published Olink Explore 3072 proteomics release [95]) and procedures adapted by Alden Scientific from the US-based DigitalMe program.[87] In collaboration with MAESTRO, Alden Scientific will integrate external reference distributions specifically for overlapping, platform-matched assays (such as Olink Explore HT assays shared with the UK Biobank Olink, linked via plate-bridging control samples, and Nightingale NMR metabolomics) to contextualize individual molecular readouts as standardized population z-scores alongside internal controls. Because external standardization reduces reference variance only when systematic site, collection, and platform offsets are controlled, all reference-anchored z-scores will be audited and calibrated against MAESTRO’s 67 site-matched internal controls so that technical or population-offset shifts are not mistaken for disease biology.

Multi-omic profiles also reflect strong diurnal and behavioral variation, including circadian rhythm, prior-night sleep, recent food intake, physical activity, season, and medications; a substantial fraction (roughly 15% to 50% of measured proteins) of the human circulating (plasma and serum) proteome exhibits 24-hour rhythmicity.[64,98–100] Alden Scientific will build predictive models of time-of-collection from UK Biobank plasma proteomics and internal longitudinal diurnal sampling studies to identify time-of-day-sensitive proteins and estimate molecular circadian phase, kept analytically distinct from supervised disease classifiers. Integrating these circadian priors with each participant’s exact blood-draw timestamp and 6-item Alden day-of-draw questionnaire (wake time, prior-night sleep hours, morning refreshment rating, 6-hour physical activity, 6-hour food intake, and blood-draw timestamp) will support targeted covariate adjustment and help separate IACI-associated molecular shifts from diurnal or post-prandial variation. In addition, UK Biobank-bridged Olink Explore HT proteomics enables exploratory chronological-age-adjusted proteomic and immune-organ aging-clock estimates (evaluated alongside, rather than inside, the 16 disjoint Table 1 domains because multi-protein proteomic aging clocks reuse proteins scored across other domains, whereas DNA methylation and IgG glycan clocks score solely within Domain 3 to preserve Aim 3 feature independence). Where labeled training data are insufficient for supervised multi-omic classifiers of specialized clinical devices (such as NLT hemodynamics or Nevisense impedance), analyses will evaluate direct biomolecular correlates of those objective biometric readouts rather than over-parameterized predictive models.

### Host Genomics, High-Resolution HLA Fine-Mapping, and Cross-Cohort Genetic Integration (Sinnott-Armstrong Lab Collaboration)

In collaboration with the Sinnott-Armstrong laboratory (Fred Hutchinson Cancer Center), 30x whole-genome sequencing (WGS) generated from PAXgene Blood DNA (#05) will be analyzed across three complementary genetic tracks tailored to MAESTRO’s sample size and deep phenotyping:

1. **High-Resolution HLA-DRB1 and MHC Fine-Mapping Integrated with Autoimmunity and Epigenetics:** Genomic DNA will undergo high-resolution human leukocyte antigen (HLA)-DRB1 and broader major histocompatibility complex (MHC) class I/II fine-mapping. HLA alleles and amino-acid haplotypes will be integrated directly with proteome-wide human autoantibody arrays (HuProt, ImmunoINSIGHTS, Infinity Bio), pathogen-specific humoral profiles (Bb-FLIP/X-FLIP), and baseline and longitudinal DNA methylation patterns across key HLA loci (TruDiagnostic) to explore associations with infection-associated autoreactivity and persistent neurocognitive or systemic phenotypes.
2. **Targeted Candidate-Locus and Multi-Omic Genetic Integration:** Rather than relying on underpowered genome-wide scans alone, WGS will interrogate pre-specified biological loci anchored to Table 1 domains, including innate clearance and complement genes (*MBL2*, *CFH*, *CFI*), tryptase copy-number and neuroimmune ion-channel loci (*TPSAB1*, *BLOC1S1*, *TRP* channels), inborn errors of immunity and cytotoxic pathways (*PRF1*), connective tissue and extracellular matrix genes (*KLK15*, collagen/ECM loci), one-carbon and nutrient-transport pathways (*MTHFR*, *MTRR*, *COMT*, *PEMT*, *APOE*, *PON1*, *GLO1*, *CD320*, *FOLR1*), mitochondrial DNA (mtDNA) variation, and X-linked immune and hormone-receptor loci. Genetic findings will be integrated with multi-omic immunological, autoantibody, and mucosal microbiome/virome layers to map genetically anchored immune vulnerabilities.
3. **UK Biobank-Projected GWAS Summary Statistics for External Meta-Analysis:** Because MAESTRO alone is underpowered for *de novo* genome-wide association discovery given the low single-nucleotide polymorphism (SNP)-based heritability estimated for Long COVID (about 1% to 12% across case and control definitions),[101] genome-wide association summary statistics and standard errors at UK Biobank array variants will be generated using whole-genome regression (REGENIE) [102] adjusted for age, sex, and the top 10 UK Biobank-projected ancestry principal components. These harmonized summary statistics are specifically designed for cross-cohort meta-analysis, application of external polygenic scores to MAESTRO participants, and colocalization with larger international IACI genetics consortia.

### Multiplicity Control, Validation, Missing Data, and Causal Boundaries

#### • Multiplicity Control and External Replication

To balance discovery sensitivity with false-positive control across modalities, high-dimensional molecular analyses will report continuous standardized effect sizes, uncertainty intervals, and both modality-specific local false discovery rate (local FDR) estimates [103] (where layers are large enough to estimate an empirical null) and Benjamini-Hochberg FDR (BH-FDR) q-values.[104] Within-modality local FDR estimates control the expected false discovery proportion across unions of features only to the extent that modality-specific null distributions and local FDR posteriors are well calibrated; accordingly, analyses will explicitly distinguish modality-specific multiplicity control from study-wide FDR control and will note that strong cross-feature correlation increases the variance of the realized false discovery proportion. Hypothesis-generating hits for individual analytes will require confirmatory replication in independent external cohorts.[2,19,105,106]

## Discussion

### Toward a Systems Medicine Framework Beyond Binary Classifications

Conventional clinical evaluation of complex chronic illness often relies on categorical or binary outcomes, including positive versus negative serologies, routine laboratory panels evaluated against broad population reference intervals, and categorical diagnostic labels based on symptom checklists. While valuable for acute care and initial screening, these approaches may not fully capture the biological heterogeneity of IACI. Patients frequently present with persistent, multisystem symptoms despite standard assays remaining within clinical reference intervals.[21,22] Measurements obtained from routine single-analyte tests may not fully capture underlying dynamic physiological changes or disruptions across multiple interacting biological systems.

Similarly, at the cohort level, binary division by initial infection can mask important biological mechanistic domains which could be therapeutically informative. Even among those in the control group who are largely recovered, individual participants vary substantially across age, sex, genetics, and subclinical physiology. Conversely, participants sharing an identical clinical label such as Long COVID or Long Lyme often diverge sharply in which organ systems are affected, causing group-averaged comparisons to obscure clinically meaningful individual signals. We had cases of participants who had experienced Long Lyme, and after a period of recovery considered themselves recovered, but upon getting infected with SARS-CoV-2 developed Long COVID that was not easy for them to distinguish from their experience of Long Lyme. These participants were assigned a cohort on a case by case basis, but there was some inherent clinical ambiguity around relapsing and remitting experience of symptom versus new onset disease, making rigid single-cohort assignment inherently difficult.

A related clinical challenge beyond transient remissions is distinguishing genuine biological recovery from ongoing illness that is effectively managed by active pharmacologic or non-pharmacologic treatments. When a participant achieves symptom relief only while maintaining continuous therapy, low symptom burden reflects successful therapeutic compensation rather than resolution of the underlying biological driver. Because MAESTRO did not require participants to discontinue chronic medications (apart from optional, nurse-reviewed holds prior to the NLT), pairing detailed medication logs with objective physiological and molecular measurements provides an opportunity to examine how ongoing treatments modulate biological signatures without conflating treatment-managed stability with full recovery. In addition, because many participants traveled significant distances and carefully paced themselves to tolerate the study visit to optimize their condition, visit-day measurements often capture a “best case” physiological state rather than peak disease burden. The demands of in-person study participation may also limit inclusion of individuals unable to travel or tolerate prolonged visits. These considerations highlight the importance of home-based or hybrid approaches that could improve accessibility and capture a broader range of participants’ daily experiences.

MAESTRO was designed as a systems medicine complement to conventional binary framework, pairing single-question diagnostics with open-ended, quantitative, objective measurements across multiple biological scales and body compartments within the same individuals. Whenever possible, MAESTRO preserves the full dynamic range of physiological, hormonal, and molecular variables rather than dividing them into binary cutoffs or discrete categories. Positioning each participant along continuous physiological distributions (contextualized against both recovered study controls and large external population reference datasets), alongside a standardized orthostatic perturbation and longitudinal follow-up, creates a framework to begin separating primary pathogenic drivers from secondary adaptive compensation and move clinical care from trial-and-error management toward mechanism-matched targeted therapeutics.

The 16-domain framework is a literature-based approach for dimensionality reduction, and the domain assignments draw more on Long COVID literature than Long Lyme due to relative amounts of existing literature to reference. Domains differ in feature density and in how many features were measured on the full cohort, and several depend on staged biobank assays where samples are banked but the necessary assays are not yet funded. Comparing curated domains with data-driven unsupervised factors, and replicating domain-level patterns in external cohorts, will test whether this framework captures underlying biology better than alternative groupings.

PROs are essential for understanding symptoms, functioning and the impact of illness on daily life. However, they do not directly capture the physiological, structural, or molecular changes that may accompany these lived experiences. By pairing PROs with objective measurements and molecular profiling, MAESTRO provides opportunities to investigate whether reported symptoms and functioning correspond to measured biological differences. Among participants with repeated assessments, this approach also allows exploration of whether changes in symptoms occur alongside changes in objective measures, including instances in which these changes do not follow the same direction.

Guided by a “no stone left unturned” approach, MAESTRO incorporated a broad range of clinical assessments, commercially available tools, and research technologies to explore what additional information they could provide beyond symptom reports and routine clinical evaluations. These measurements spanned neurocognitive function, autonomic function, vascular responses, skin impedance, and other physical findings, complemented by molecular profiling. Commercially available technologies, including home-accessible tools such as wearable earpiece monitoring and remote cognitive batteries, alongside in-clinic eye tracking and EEG systems, were particularly valuable to incorporate because they are noninvasive and capture multi-modal physiological and cognitive data. With brain fog frequently reported by participants in the Long COVID and Long Lyme cohorts, these accessible tools provided an opportunity to examine objective cognitive, oculomotor, and hemodynamic measures alongside participants’ lived symptom descriptions. Combining these tools within the same participants allows investigation of how these complementary measurements may help characterize the complex presentations of IACI. With further validation, selected measures may help inform clinical assessment and monitoring of changes over time.

Beyond collecting measurements at rest, MAESTRO incorporated the orthostatic challenge (the 10-minute NLT) as a standardized physiological perturbation. Pairing pre and post-challenge microvascular imaging and continuous Lumia earpiece monitoring with minute-by-minute vital signs and symptom tracking allows us to examine coordinated, within-participant responses to an orthostatic stressor. This approach focuses on changes associated with a specific challenge, providing additional context for interpreting the broader high-dimensional dataset. Measuring responses to a perturbation may help identify patterns that are less apparent from resting measurements alone.

The longitudinal component of MAESTRO was designed to examine changes in symptoms and functioning over time, extending beyond cross-sectional comparisons based on a single baseline visit. Follow-up surveys and virtual follow-up calls at approximately 6 and 12 months provided opportunities to document participants’ illness trajectories, including changes in symptoms, treatments, and daily functioning. In the subset completing repeat in-person visits, these assessments also allowed exploration of whether reported changes corresponded to changes in objective measurements. Although follow-up surveys, call, and repeat in-person visits required additional time, commitment, and effort from participants, they provided opportunities to understand changes that a single baseline visit could not capture. This highlighted the importance of balancing longitudinal data collection with participants’ symptom burden and ability to participate.

Centering participants’ lived experiences was an important consideration in MAESTRO. Patient researchers also contributed throughout the study’s development. Validated questionnaires provided a structured approach to assessing symptoms, while opportunities for participants to describe their experiences in their own words added context beyond predefined questions. Listening to these descriptions helped the study team understand the practical challenges of participation and identify areas requiring further investigation. Incorporating these perspectives alongside clinical and physiological measurements can inform future study design and help ensure that research addresses concerns meaningful to those living with IACI.

In addition, practical lessons from MAESTRO highlight the importance of developing inclusive measurement approaches for diverse populations. Some nailfold capillary images obtained from participants with darker skin pigmentation did not meet the image-quality requirements and were not interpretable for analysis despite repeated imaging attempts. Advancing capillaroscopy methods that perform reliably across the full spectrum of skin pigmentation is an important priority for equitable research. These efforts are crucial to reduce underrepresentation in microvascular analysis and support findings that better reflect the diverse populations living with IACI.

Developing the MAESTRO biobank required coordinating specimen collection, processing, and storage across multiple sample types within the constraints of the study visit. This experience highlighted the importance of planning aliquoting priorities and volumes around assay requirements, particularly when available sample volumes were limited (see Table 4).

Further analysis will clarify which measurements, individually and together, are most informative for addressing MAESTRO’s research questions and help guide selection of assessments for future studies, considering scientific value, feasibility and participant burden.

## Future Directions

Future studies building on MAESTRO should preserve comprehensive assessment while making participation more accessible. Home-based or hybrid approaches could substantially reduce travel demands and extend participation to individuals unable to tolerate prolonged in-person visits, including those who are homebound or bedbound. Incorporating remote noninvasive measurements could also capture valuable longitudinal data between key clinic timepoints while minimizing participant burden. An important direction is to include people across age groups, particularly children and young adults living with IACI. Age-appropriate procedures and outcomes should reflect the effects of illness on learning, school participation, relationships, and daily functioning.

Longitudinal assessment could be strengthened through structured collection of individual symptom onset, prior treatment histories, medication timing and duration, and participant-reported treatment responses. CURE ID, developed jointly by FDA and NIH’s National Center for Advancing Translational Sciences (NCATS), offers an example of bringing together real-world treatment experiences from patients, healthcare providers, and published literature to inform further investigation of potential therapies, including efforts in Long COVID treatment research.[107,108] Future studies could expand the systematic collection of treatment histories and participant-reported outcomes across a broader range of IACI, including Lyme disease, to explore shared and illness-specific patterns of treatment response. Integrating these data with clinical phenotyping and multi-omic profiling could help identify biological characteristics associated with treatment responses.

To better characterize illness trajectories and dynamic symptom variability over time without adding substantial survey burden, future studies could incorporate brief, low-burden longitudinal assessment, such as short digital check-ins, to capture day-to-day fluctuations, including better and worse days as well as changes associated with menstrual and hormonal fluctuations. Pairing these brief check-ins with wearable devices that capture continuous metrics such as HR, HRV, sleep patterns, physical activity, skin temperature could provide objective context for daily symptom changes while minimizing participant effort.

Future studies could build on MAESTRO’s high-dimensional, multimodal approach by selecting and coordinating measurements around a defined physiological challenge. Focusing on these within-participant dynamic changes may help identify informative patterns within complex datasets.

Efforts to bridge the gap between rigorous scientific data and the realities of the lived experiences are a crucial part of research studies. Prioritizing meaningful patient engagement, careful listening, and comprehensive patient-informed study design helps generate not only clinically meaningful research data, but also ensures that participants feel validated and heard. Working with patient researchers and incorporating lived-experience insights from study participants represent important considerations for developing future studies alongside objective clinical measurement.

MAESTRO brings together participants’ lived experiences, physiological measurements, and molecular profiling to investigate the complexity of IACI within the same individuals and over time. We aim to identify reproducible physiological and molecular signatures that can generate testable hypotheses about mechanistic subtypes and inform future studies of targeted therapeutic approaches. Building on this foundation, future research could evaluate treatment-related changes in these measures alongside changes in participant-reported symptoms, functioning, and their quality of life. Making research participation more inclusive, particularly for those whose age or illness severity has limited their involvement, will be essential to reflect the diversity of IACI and prioritize outcomes meaningful to those living with these illnesses.

## Patient and Public Involvement

Patient researchers and individuals with lived experience of IACI contributed to study design, survey development, visit-accessibility planning (infection-prevention safeguards, optional test accommodations, and fragrance-free supplies), and manuscript preparation. Dissemination plans include sharing written and video summaries of study findings with participants and the broader community.

## Ethics and Dissemination, Data Availability, Funding, Competing Interests, and Acknowledgements

### Ethics Approval, Consent, and Dissemination

Approved by the MIT Committee on the Use of Humans as Experimental Subjects (COUHES; Institutional Review Board protocol number 2110000484). Written electronic informed consent was obtained from all participants prior to enrollment. Findings will be disseminated through preprints, peer-reviewed publications, scientific conferences, and accessible patient-community reports.

### Data Availability Statement

This manuscript describes the study protocol and biobank architecture; no participant-level results are reported herein. It is designed to serve as a comprehensive companion resource to complement forthcoming MAESTRO data releases, documenting collection procedures, protocol evolutions, and operational caveats. Our goal is to make as much of the MAESTRO dataset available to the research community as possible within participant privacy and regulatory safeguards. De-identified summary-level protocols, analytical code, and curated metadata will be shared openly alongside primary results manuscripts, and controlled access to de-identified individual-level multi-omic, genomic, clinical, and biobanked resources is governed by MIT COUHES/IRB oversight, informed consent, NIH Certificate of Confidentiality protections, Principal Investigator approval (Michal C. Tal, PhD), and executed institutional agreements where applicable.

## Funding

Developing the MAESTRO study was made possible through a generous gift from Emily and Malcolm Fairbairn. Different aspects of this research were further supported by the National Institutes of Health (NIH) (R01 AI178713), Massachusetts Life Sciences Center (MLSC), and the Manton Foundation. Additionally, the authors gratefully acknowledge Peter Reinhardt for his generous support of this work. The funders had no role in study design, data collection, data analysis, decision to publish, or preparation of the manuscript.

## Competing Interests

Taylor Stewart, Eric Kernfeld, and Jamie Heywood are affiliated with Alden Scientific Incorporated; Melissa Hunfalvay is affiliated with RightEye LLC; and Austin Prather is affiliated with WAVi Co. The MIT MAESTRO study received equipment for use during the study from RightEye LLC, Lumia Health Inc. under no-cost collaboration agreements. The study also received a donation of throat, vaginal and rectal swabs from COPAN. In addition, multi-omic profiling and analysis was supported in part by a collaborative grant with Alden Scientific Incorporated funded by the Massachusetts Life Sciences Center (MLSC).

## Data Availability

No clinical study data are available at this time, as this manuscript describes a study protocol. Surveys produced in this study are made available as part of this manuscript. In accordance with Massachusetts Life Sciences Center (MLSC) funding requirements and federal funding requirements, de-identified data generated by this study will be made publicly available in 2027.

## Acknowledgements

The authors would like to sincerely thank all study participants for their time, commitment, and invaluable contributions to the MAESTRO study, particularly their willingness to endure lengthy study visits and comprehensive questionnaires while managing chronic symptoms. Grounding research directly in patient-reported outcomes is foundational to understanding these illnesses, and their lived insight and engagement made this study possible. Additionally, the authors thank the broader patient community for their continued interest and support of the MAESTRO study.

The authors thank the MIT Center for Clinical and Translational Research (CCTR) for providing clinical research space and support for study visits, clinical procedures, and REDCap system management.

The authors would also like to thank Thomas Donaghey for always being willing to help and his support in lab management. The authors thank Mara Kuvaldina for her contributions to analytical planning and helpful discussion, and Janko Nikolich for his contributions throughout development of the project and its integration into other complex chronic illness cohorts. The authors are grateful to all collaborators and research partners for their contributions to data collection and analytical planning that supported this work.

The authors thank Lumia Health Inc., RightEye LLC for donating devices, technical support and helping with analysis. The authors also thank WAVi Co. for technical support and helping with data management.

The authors thank Capillary.io for technical support and analysis.

The authors thank COPAN for donating throat swab, vaginal and rectal swabs collection kits at no cost.

The authors thank the Iwasaki lab (Yale University), the Breitschwerdt lab (North Carolina State University), Alden Scientific Incorporated, the Sinnott-Armstrong lab (Fred Hutchinson Cancer Center), the Broad Institute, the Kulkarni lab (Harvard University), Lisa Mattei (University of Pennsylvania), and the Luchini lab (George Mason University) for their collaboration on downstream sample processing and analysis for this study.

## Author Contributions

| **Author Tier** | **Author** | **Contributions** |
|---|---|---|
| **First Author** | Yuri Kim | Study hypotheses, Overall study design, Clinical protocol development, Research collaboration development, REDCap, IRB amendments, Initial survey design, Survey edits, Data management, Data analysis plan, Participant recruitment, Participant screening, Clinical study visits, Participant consenting, Participant enrollment, Participant follow-up, Clinical oversight, Figure creation, Led manuscript writing, Contributed to manuscript writing, Manuscript editing |
| **Second Author** | Paige Hansen Colburn | Study hypotheses, Overall study design, Clinical protocol development, Biobank protocol development, Research collaboration development, IRB amendments, Data management, Label system design, Participant recruitment, Biobanking oversight, Biobanking samples, Sample shipments, Figure creation, Led manuscript writing, Contributed to manuscript writing, Manuscript editing |
| **Co-Third Authors** | Sangmita Singh | Research collaboration development, REDCap, Data management, Participant recruitment, Participant screening, Clinical study visits, Participant consenting, Participant enrollment, Participant follow-up, Biobanking oversight, Biobanking samples, Sample shipments, Contributed to manuscript writing, Manuscript editing |
| **Co-Third Authors** | Grace Loeser | REDCap, Data management, Participant recruitment, Biobanking oversight, Biobanking samples, Sample shipments, Figure creation, Contributed to manuscript writing, Manuscript editing |
| **Co-Third Authors** | Francisco J. Carrillo-Salinas | Clinical study visits, Figure creation, Contributed to manuscript writing, Manuscript editing, Data management, Data analysis plan |
| **Co-Fourth Authors** | Marina Dixon | Research collaboration development, Participant screening, Participant recruitment, Clinical study visits, Biobanking samples, Sample shipments, Contributed to manuscript writing, REDCap, Data management |
| **Co-Fourth Authors** | Jade Kuan | Clinical study visits, Participant follow-up, Biobanking samples, Sample shipments, Contributed to manuscript writing |
| **Co-Fourth Authors** | Brandon T. Lee | Overall study design, Clinical protocol development, Initial IRB submission, IRB amendments, Participant recruitment, Clinical study visits, Biobanking samples |
| **Co-Fourth Authors** | Evan Linton | Overall study design, Clinical protocol development, REDCap, Data management, Clinical study visits |
| **Co-Fourth Authors** | Jyotsna Nair | Clinical study visits, Participant follow-up, Biobanking samples |
| **Co-Fourth Authors** | Aanya Subramaniam | Overall study design, REDCap, IRB amendments, Data management, Label system design, Participant recruitment, Biobanking oversight, Biobanking samples, Sample shipments |
| **Co-Fifth Authors** | Margaret Arthur | Data management |
| **Co-Fifth Authors** | Victoria Côrtes Bastos | Manuscript editing, Data analysis plan |
| **Co-Fifth Authors** | Qingying Feng | Participant recruitment, Figure creation |
| **Co-Fifth Authors** | Eric Kernfeld | Data management, Data analysis plan, Contributed to manuscript writing |
| **Co-Fifth Authors** | Amie Kitjasateanphun | Clinical study visits, Biobanking samples, Contributed to manuscript writing, Manuscript editing |
| **Co-Fifth Authors** | Emily Knapp | Clinical study visits, Contributed to manuscript writing |
| **Co-Fifth Authors** | Vanessa Krémer | Data analysis plan, Manuscript editing |
| **Co-Fifth Authors** | Maya M. Krishnan | Clinical study visits |
| **Co-Fifth Authors** | Hannah Lambert | Figure creation, Contributed to manuscript writing, Manuscript editing |
| **Co-Fifth Authors** | Alexandra Livingston | Clinical protocol development, REDCap, Initial IRB submission, Initial survey design, Participant recruitment |
| **Co-Fifth Authors** | Duanduan Ma | Overall study design, Data management, Data analysis plan, Manuscript editing |
| **Co-Fifth Authors** | Katarzyna Kaczmarek Michaels | Manuscript editing, Data management |
| **Co-Fifth Authors** | Gesmira Molla | Data management |
| **Co-Fifth Authors** | George R. Nahass | Biobank protocol development, Biobanking samples |
| **Co-Fifth Authors** | Rachel Nguyen | Clinical study visits, Biobanking samples, Contributed to manuscript writing, Manuscript editing |
| **Co-Fifth Authors** | Guido Pisani | Clinical protocol consultation, Manuscript editing |
| **Co-Fifth Authors** | Emelia von Saltza | Overall study design, Clinical protocol development, Biobank protocol development, REDCap, IRB amendments, Initial survey design, Biobanking samples |
| **Co-Fifth Authors** | Libby Schultz | REDCap, Clinical study visits, Clinical oversight |
| **Co-Fifth Authors** | Taylor Stewart | Overall study design, Data management, Sample shipments, Contributed to manuscript writing |
| **Co-Fifth Authors** | Niharika Wangikar | Clinical study visits, Biobanking samples, Sample shipments, Data management |
| **Co-Sixth Authors** | Austin Prather | Manuscript editing |
| **Co-Sixth Authors** | Gabriel Varga | Clinical study visits, Participant recruitment, REDCap |
| **Co-Fifth-to-Last Authors** | Linda Griffith | Study conception |
| **Co-Fifth-to-Last Authors** | Mady Hornig | Overall study design, Data analysis plan, Manuscript editing |
| **Co-Fifth-to-Last Authors** | Tatiana Urman | Overall study design, Clinical protocol development, REDCap, IRB amendments, Initial survey design, Survey edits, Data management, Participant recruitment, Participant screening, Clinical study visits, Participant consenting, Participant enrollment, Participant follow-up, Clinical oversight, Contributed to manuscript writing, Manuscript editing |
| **Co-Fourth-to-Last Authors** | Melissa Hunfalvay | Study conception, Study hypotheses, Overall study design, Initial IRB submission, Data management, Biobanking samples, Manuscript editing |
| **Co-Fourth-to-Last Authors** | Brian A. Joughin | Overall study design, Data analysis plan, Manuscript editing |
| **Co-Fourth-to-Last Authors** | Douglas A. Lauffenburger | Study conception |
| **Co-Fourth-to-Last Authors** | Nasa Sinnott-Armstrong | Overall study design, Research collaboration development, Survey edits, Data management, Sample shipments, Manuscript editing |
| **Co-Third-to-Last Authors** | Jamie Heywood | Clinical protocol development, Research collaboration development, Study hypotheses, Overall study design |
| **Co-Third-to-Last Authors** | Beth Pollack | Study hypotheses, Overall study design, Clinical protocol development, Research collaboration development, REDCap, IRB amendments, Initial survey design, Survey edits, Participant recruitment, Contributed to manuscript writing, Manuscript editing |
| **Second-to-Last Author** | Catherine Ricciardi | Clinical protocol development, Research collaboration development, REDCap, IRB amendments, Initial survey design, Survey edits, Participant recruitment, Participant screening, Clinical study visits, Participant consenting, Participant enrollment, Participant follow-up, Clinical oversight |
| **Senior (Last) Author** | Michal Caspi Tal | Study conception, Study hypotheses, Overall study design, Clinical protocol development, Data analysis plan, Biobank protocol development, Research collaboration development, Initial IRB submission, IRB amendments, Initial survey design, Survey edits, Clinical oversight, Biobanking oversight, Figure creation, Manuscript editing |

**Note:** Authors are listed in the order they appear on the title page. Authors within the same tier contributed equally.
**Abbreviations:** IRB, Institutional Review Board; REDCap, Research Electronic Data Capture.

## Notes

### Author Declarations

The Committee on the Use of Humans as Experimental Subjects (COUHES), the Institutional Review Board of the Massachusetts Institute of Technology, gave ethical approval for this work.

