## Supplemental Document 1 for "MIT MAESTRO Study Protocol and Biobank Development: A High-Dimensional, Multimodal Observational Study of Long COVID and Lyme Disease with Cross-Sectional and Longitudinal Assessments"

MAESTRO Study Surveys

#### Contents

| Contents | Page |
| --- | --- |
| Part A. MAESTRO COVID-19 Vaccine, Exposure & Illness Details | 2 |
| Part B. MAESTRO Tick Exposure & Lyme Disease Details | 13 |
| Part C. MAESTRO Past Medical History | 19 |
| Part D. MAESTRO Current Symptoms Review of Systems | 46 |

Page numbers above refer to the numbering at the bottom left of each page.
Numbers at the top right are from the original REDCap survey exports.

### MAESTRO COVID-19 Vaccine, Exposure & Illness Details

Please complete Survey #5, on your COVID-19 Vaccine, Exposure, and Illness Details below.

Thank you,

Tal Research Group

---

---

This survey asks about your past COVID-19 vaccination, exposure and illness details. This information is very valuable for us to understand for our research on Lyme disease, COVID-19 and Long COVID. Importantly, you do not have to answer any questions. However, the questions we require answers to for further participation in the study are highlighted in RED (*must provide value).

---

How many total injections of COVID vaccine have you received?

_____

---

If you have had more than 6 vaccinations against COVID (SARS-CoV-2), how many total vaccinations have you received?

____________________

MIT MAESTRO

#### PLEASE SELECT VACCINE TYPES YOU HAVE RECEIVED

**- Pfizer-BioNTech (COMIRNATY) [BNT162b2]**
**- Moderna (Spikevax) [mRNA-1273]**
**- J&J/Janssen [Ad26.CoV2.S]**
**- Other, not listed (i.e., AstraZeneca, etc.)**

| | Pfizer | Moderna | J&J | Other, not listed | Not received |
|---|---|---|---|---|---|
| First COVID Vaccine | ○ | ○ | ○ | ○ | ○ |
| Second COVID Vaccine | ○ | ○ | ○ | ○ | ○ |
| Third COVID Vaccine | ○ | ○ | ○ | ○ | ○ |
| Fourth COVID Vaccine | ○ | ○ | ○ | ○ | ○ |
| Fifth COVID Vaccine | ○ | ○ | ○ | ○ | ○ |
| Sixth COVID Vaccine | ○ | ○ | ○ | ○ | ○ |

Please upload documentation of your most recent COVID vaccine card:

#### COVID VACCINE LOCAL REACTIONS

After your COVID vaccine, did you see a large, red, swollen, or inflamed area on your arm at the site of your injection? _____

Date the reaction first appeared? _____

Please upload a photograph of the reaction, if you have one: _____

#### COVID EXPOSURE, INFECTION, & ILLNESS

Have you ever had COVID-19 -- either feeling sick OR just testing positive?

○ Yes, definitely
○ Yes, I suspect so
○ No, I have never been infected by SARS-CoV-2 or had COVID-19 that I am aware of

---

Have you had COVID or tested positive multiple times?
(We are asking about separate illness events, knowing people may have multiple tests during one illness event - should not include REBOUND as a NEW infection)

○ Yes
○ No
○ Unsure

---

How many times have you had COVID-19 in the past -- either feeling sick or just testing positive?*

*We are asking about separate illness events, knowing people may have multiple tests during one illness event - should not include rebound as a NEW infection.

_____

---

If you have had more than 5 infections, how many total infections have you had?*

*Separate illness events do not include rebound as a NEW infection.

______________________________

#### COVID TESTING

Have you ever tested positive for COVID?

○ Yes
○ No

---

Most Recent POSITIVE Test
What type of blood test did you get when you received your most recent POSITIVE (+) COVID test result? _____
Date of most recent POSITIVE (+) COVID test: _____
Please upload documentation of your most recent POSITIVE (+) COVID test results if you have them: _____
If you have had multiple COVID infections, have you ever tested positive for acute COVID BEFORE this most recent episode? _____

---

If you have a history of multiple COVID infections please give details of the first time you were infected:

First POSITIVE Test
What was the type of blood test you originally got when you received your first POSITIVE (+) COVID result? _____
Date of first POSITIVE (+) COVID test: _____
Please upload documentation of your first POSITIVE (+) COVID test results if you have them: _____

---

Suspected COVID: Close Contact
Were you notified of exposure or "close contact" to a KNOWN positive case of COVID-19? _____
After that exposure, did you then develop symptoms of COVID-19 yourself? _____
Was testing for COVID-19 available to the public at that time? _____

#### COVID TREATMENT

Did you receive prescribed treatment with any of the following after having or testing positive for COVID-19? (Please check all that apply):

☐ Antiviral Medication (i.e. Paxlovid tablets/molnupiravir capsules/Remdesivir IV, etc.)
☐ Convalescent Plasma
☐ Intravenous Immunoglobulin (IVIG)
☐ Monoclonal Antibodies (i.e. Bebtelovimab/Sotrovimab/Evushield, etc)
☐ Steroids/Corticosteroids (i.e. Dexamethasone, prednisone, etc.)
☐ Other, not listed _____
☐ No, I did not receive any of these treatments

#### COVID DISEASE COURSE

How would you characterize your acute infection with COVID-19 (SARS-CoV-2)?

_____

How would you briefly describe your acute infection (COVID-19)?

---

| | Yes | No |
| --- | --- | --- |
| Were you hospitalized while acutely ill with COVID-19? | ○ | ○ |
| Were you hospitalized for any reason AFTER your acute COVID illness? | ○ | ○ |

---

Can you briefly explain your hospitalization while acutely ill with COVID-19?

---

Can you briefly explain your hospitalization after your acute COVID illness?

---

If you tested positive or were acutely sick with COVID-19 more than once, can you briefly describe your re-infection(s) in terms of symptoms, their severity, and how long they lasted, as compared to your initial infection?

#### COVID DIAGNOSIS

Have you received a medical diagnosis of any of the following? (Please check all that apply)

- ☐ Contact with and (suspected) exposure to COVID-19 [Z20.822]
- ☐ Coronavirus Disease 2019, COVID-19 [U07.1]
- ☐ Coronavirus Infection, unspecified [B34.2]
- ☐ Encounter for observation for suspected exposure to other biological agents ruled out [Z03.818]
- ☐ Multisystem Inflammatory Syndrome in Adults, MIS-A [U35.81]
- ☐ Pneumonia due to coronavirus disease 2019 [J12.82]
- ☐ Post COVID-19 Syndrome, unspecified [U09.9]
- ☐ Other, not listed _____
- ☐ No, to my knowledge I have not received any of the above medical diagnoses

---

Please provide clinical documentation of diagnostic code ICD-10-CM provided above, particularly if you do not have a record of a positive COVID-19 test. _____

Please briefly explain any other details of your history of COVID-19 (SARS-CoV-2) vaccination, exposure, infection, disease course, treatment or diagnosis:
(If none, write N/A)

#### LONG COVID

Do you have chronic symptoms after acute infection with SARS-CoV-2 (COVID-19), sometimes called "long COVID", "Post COVID-19 Condition" or "Long Hauler COVID"?

______

Prior to what date were you completely fine or normal* for you? Said another way, do you remember a time when you were well?
(*when compared to your "healthy" baseline before this illness)

#### LONG COVID SYMPTOMS AFTER ACUTE COVID-19 ILLNESS OR POSITIVE TEST

| | Less than 1 month | 1 to 3 months | >3 to 6 months | >6 to 12 months | >1 to 2 years | More than 2 years | Unknown |
| --- | --- | --- | --- | --- | --- | --- | --- |
| When did your long COVID chronic symptoms START after your initial acute COVID-19 illness or positive test? | ○ | ○ | ○ | ○ | ○ | ○ | ○ |
| How long have you had long COVID or chronic symptoms after your initial acute COVID-19 illness and/or positive test? | ○ | ○ | ○ | ○ | ○ | ○ | ○ |

#### LONG COVID SYMPTOMS AFTER COVID VACCINATION

If you have long COVID (chronic symptoms after acute COVID-19 and/or positive test), did your symptoms change after COVID-19 VACCINATION?

○ N/A
○ Yes
○ No

After COVID VACCINATION, did your long COVID symptoms:

○ Significantly Worsen
○ Slightly Worsen
○ Slightly Improve
○ Significantly Improve

Please explain which long COVID SYMPTOMS changed after getting a COVID VACCINATION:

| | Less than 1 month | 1 to 3 months | >3 to 6 months | >6 to 12 months | >1 to 2 years | More than 2 years | Unknown |
| --- | --- | --- | --- | --- | --- | --- | --- |
| How long has the change in your long COVID symptoms lasted after COVID VACCINATION? | ○ | ○ | ○ | ○ | ○ | ○ | ○ |

---

Which DOSE of vaccine did this occur (Please check all that apply):

- ☐ First vaccine
- ☐ Second vaccine
- ☐ Third vaccine
- ☐ Fourth vaccine
- ☐ Fifth vaccine
- ☐ Sixth vaccine
- ☐ Other, not listed

#### LONG COVID SYMPTOMS AFTER RE-INFECTION

If you have long COVID (chronic symptoms after acute COVID-19 and/or positive test), did your symptoms change after COVID-19 RE-INFECTION?

- ○ N/A (I did not have re-infection with COVID)
- ○ Yes
- ○ No
- ○ Unsure

---

After COVID RE-INFECTION, did your long COVID symptoms:

- ○ Significantly Worsen
- ○ Slightly Worsen
- ○ Slightly Improve
- ○ Significantly Improve

---

Please explain which long COVID SYMPTOMS changed after getting a COVID RE-INFECTION:

| | Less than 1 month | 1 to 3 months | >3 to 6 months | >6 to 12 months | >1 to 2 years | More than 2 years | Unknown |
| --- | --- | --- | --- | --- | --- | --- | --- |
| How long has the change in your long COVID symptoms lasted after COVID REINFECTION? | ○ | ○ | ○ | ○ | ○ | ○ | ○ |

#### LONG LYME SYMPTOMS AFTER COVID VACCINATION

If you have chronic symptoms after acute Lyme disease (Long Lyme), did your symptoms change after COVID-19 VACCINATION?

- ○ N/A (I did not receive COVID vaccination)
- ○ Yes
- ○ No
- ○ Unsure

After COVID VACCINATION, did your Long Lyme symptoms:

- ○ Significantly Worsen
- ○ Slightly Worsen
- ○ Slightly Improve
- ○ Significantly Improve

---

Please explain which Long Lyme symptoms changed OR newly developed after getting a COVID VACCINATION:

---

| | Less than 1 month | 1 to 3 months | >3 to 6 months | >6 to 12 months | >1 to 2 years | More than 2 years | Unknown |
| --- | --- | --- | --- | --- | --- | --- | --- |
| How long has the change in your Long Lyme symptoms lasted after COVID VACCINATION? | ○ | ○ | ○ | ○ | ○ | ○ | ○ |

---

Which DOSE of vaccine did this occur (Please check all that apply):

- ☐ First vaccine
- ☐ Second vaccine
- ☐ Third vaccine
- ☐ Fourth vaccine
- ☐ Fifth vaccine
- ☐ Sixth vaccine
- ☐ Other, not listed

#### LONG LYME CHANGE IN TEST RESULTS AFTER COVID VACCINATION

If you have Long Lyme, did any of your TEST results change after COVID-19 VACCINATION?

- ○ N/A
- ○ Yes
- ○ No
- ○ Unsure

---

Please list which Long Lyme TEST results changed after getting a COVID VACCINATION:
( include result, date, and brand if known)

#### LONG LYME SYMPTOMS AFTER COVID INFECTION/RE-INFECTION

If you have Long Lyme, did your SYMPTOMS change after COVID-19 INFECTION or RE-INFECTION?

- ○ N/A
- ○ Yes
- ○ No
- ○ Unsure

---

After COVID INFECTION OR RE-INFECTION, did your Long Lyme symptoms:

○ Significantly Worsen
○ Slightly Worsen
○ Slightly Improve
○ Significantly Improve

---

Please explain which Long Lyme symptoms changed OR newly developed after getting a COVID INFECTION or RE-INFECTION:

---

| | Less than 1 month | 1 to 3 months | >3 to 6 months | >6 to 12 months | >1 to 2 years | More than 2 years | Unknown |
|---|---|---|---|---|---|---|---|
| How long has the change in your Long Lyme symptoms lasted after COVID INFECTION or REINFECTION? | ○ | ○ | ○ | ○ | ○ | ○ | ○ |

#### NEW ONSET OF CHRONIC SYMPTOMS AFTER COVID VACCINE (NO PRIOR LONGCOVID)

If you DO NOT have long COVID, do you have new or worsening chronic symptoms that only started after COVID-19 VACCINATION?

○ Yes
○ No
○ Unsure

---

Please explain the new or worsening SYMPTOMS after getting a COVID VACCINATION:

---

Which DOSE of vaccine did this occur (Please check all that apply):

☐ First vaccine
☐ Second vaccine
☐ Third vaccine
☐ Fourth vaccine
☐ Fifth vaccine
☐ Sixth vaccine
☐ Other, not listed

---

| | Less than 1 month | 1 to 3 months | >3 to 6 months | >6 to 12 months | >1 to 2 years | More than 2 years | Unknown |
|---|---|---|---|---|---|---|---|
| How long have you had chronic symptoms after COVID-19 VACCINATION? | ○ | ○ | ○ | ○ | ○ | ○ | ○ |

#### MENSTRUAL CYCLE IMPACT: VACCINATION AND CHRONIC SYMPTOMS

Do you menstruate?
(If you are menopausal, please click "NO" here, we will ask further OB/GYN details in the past medical history survey)

- ○ Yes
- ○ No

---

If you menstruate, did your menstrual cycle change after COVID INFECTION or REINFECTION?

- ○ N/A
- ○ Yes
- ○ No
- ○ Unsure

---

Please explain the changes to your menstrual cycle after COVID INFECTION or REINFECTION:
(Can be amount of blood (heavy/moderate/mild), duration of bleeding (shorter/longer/absent), size/quantity of clots and how long this has been changed for you, please specify which infection or reinfection the change started)

---

If you menstruate, did your menstrual cycle change after COVID VACCINATION?

- ○ Yes
- ○ No
- ○ Unsure

---

Please explain the changes to your menstrual cycle after getting a COVID VACCINATION:
(Can be amount of blood (heavy/moderate/mild), duration of bleeding (shorter/longer/absent), size/quantity of clots and how long this has been changed for you, please specify which dose and brand of vaccine the change started)

---

If you menstruate AND have Long Lyme or long COVID, do your chronic symptoms change with your menstrual cycle?

- ○ Yes
- ○ No
- ○ Unsure

MIT MAESTRO

---

The Menstrual Cycle

*[Diagram of the menstrual cycle phases shown to participants is omitted because its source could not be confirmed.]*

---

During your menstrual cycle, when would you say your chronic symptoms are the BEST (most tolerable) for you?

- ☐ During Bleeding (Menses Starts = Day 1)
- ☐ Right After Bleeding Ends (Follicular Phase or Proliferative Phase)
- ☐ Ovulation (Around Day 14)
- ☐ Before Bleeding Starts Again (Luteal Phase or Secretory Phase)
- ☐ N/A, symptoms are always the same (Constant)

---

Please explain which chronic symptoms IMPROVE during your menstrual cycle and at what part of your cycle this occurs:

---

During your menstrual cycle, when would you say your symptoms flare up or are the WORST (least tolerable) for you?

- ☐ During Bleeding (Menses Starts = Day 1)
- ☐ Right After Bleeding Ends (Follicular Phase or Proliferative Phase)
- ☐ Ovulation (Around Day 14)
- ☐ Before Bleeding Starts Again (Luteal Phase or Secretory Phase)
- ☐ N/A, symptoms are always the same (Constant)

---

Please explain which chronic symptoms WORSEN during your menstrual cycle and at what part of your cycle this occurs:

MIT MAESTRO

#### ANY OTHER INFORMATION:

If there is any information that you think is important to convey to the research team about your COVID infections, reinfections, or vaccinations, please share with us here:

MIT MAESTRO

### MAESTRO Tick Exposure & Lyme Disease Details

Please complete Survey #4 on your Tick Exposure and Lyme Disease Details below.

Thank you,

Tal Research Group

---

This survey asks about your past tick exposure and Lyme disease details. This information is very valuable for us to understand for our research on Lyme disease, COVID-19 and Long COVID. Importantly, you do not have to answer any questions. However, the questions we require answers to for further participation in the study are highlighted in RED (*must provide value).

---

In the United States (U.S.), Lyme disease is transmitted by the blacklegged tick (Ixodes scapularis) in the Northeastern U.S. and upper Midwestern U.S., and the Western blacklegged tick (Ixodes pacificus) along the Pacific coast.

https://www.cdc.gov/lyme/

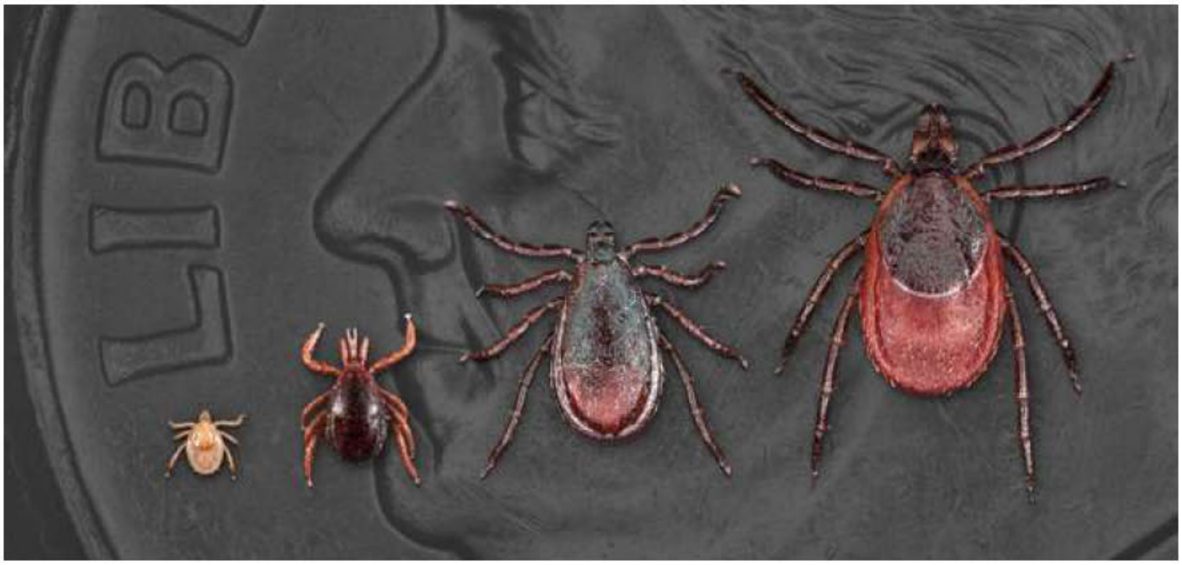

---

*FYI if your answer to the first question is NO, this survey will end*

#### TICK BITE HISTORY

Have you ever been bitten by a tick?

○ Yes, definitely
○ Yes, I suspect so
○ No, I have never been bitten by a tick that I am aware of

MIT MAESTRO

REDCap

---

When was your most recent tick bite?

○ In the last 4 weeks
○ More than 4 weeks ago but less than 1 year ago
○ More than 1 year ago

---

Have you been bitten by multiple ticks?

○ Yes
○ No
○ Unsure

---

How many times have you been bitten by a tick in the past?

______

---

How many total tick bites have you had? ______________________

#### TICK BITE DETAILS

*If you have a history of multiple tick bites, please use MOST RECENT episode

What area on your body did the tick bite you? ______
Do you know when you were bitten by a tick? ______
Date of most recent tick bite:

(Approximately)

______
Do you know where you were exposed to the tick? ______
Location (address/place) of most recent tick bite exposure: ______
What was the approximate outside temperature when you were exposed/bitten by the tick? ______
Were you sweating at the time you were bitten by the tick? ______
Did you save the tick or send it to get tested?

Tick Testing Resources:
https://ag.umass.edu/resources/tick-testing-resources ______
Please upload documentation of the tick analysis if you have it: ______

#### RASH (ERYTHEMA MIGRANS)

MIT MAESTRO

---

One common sign/symptom of Lyme disease is a new expanding rash, also called erythema (red) migrans (migrating), which can occur after a tick bite.

This rash spreads and can look like the classic "bullseye" that is often referenced, OR look slightly different, like in some of the pictures below:

Click here for more details: https://www.cdc.gov/lyme/signs_symptoms/rashes.html

*[Example photographs of erythema migrans shown to participants are omitted because some are copyrighted. See the CDC web page above for example images.]*

---

After your tick bite, did you see a new expanding rash (erythema migrans)? _____
When did you first noticed the new expanding rash? _____
Please upload a photograph of the new expanding rash (erythema migrans), if you have one: _____

#### LYME TESTING

Have you ever tested positive for Lyme disease?

*If your test results are pending, please answer "unsure", and we can add your results in later when you get them.

○ Yes
○ No
○ Unsure or Pending

---

Most Recent POSITIVE Test
What type of blood test did you get when you received your most recent POSITIVE (+) Lyme disease result after being bitten by a tick? _____
Date of most recent POSITIVE (+) Lyme disease blood test: _____
Please upload documentation of your most recent POSITIVE (+) Lyme disease test results if you have them: _____
If you have had multiple tick bites, have you ever tested positive for acute Lyme disease BEFORE this most recent episode? _____

---

If you have a history of multiple tick bites, please give details of the first time you were bitten:

First POSITIVE Test
What was the type of blood test you originally got when you received your first POSITIVE (+) Lyme disease result after being bitten by a tick? _____
Date of first POSITIVE (+) Lyme disease blood test: _____
Please upload documentation of your first POSITIVE (+) Lyme disease test results if you have them: _____

Please list any additional Lyme disease tests you have had done and the results (positive/negative).
Please include date and brand, if known:
(If none write N/A)

#### LYME COINFECTIONS

Have you ever been diagnosed with another coinfection or vector borne illness in the Lyme+ organism family? Please check all that apply:

☐ Alpha-gal Syndrome (allergy to galactose-alpha-1,3-galactose in meat)
☐ Anaplasma phagocytophilia
☐ Babesia microti
☐ Bartonella quintana/Bartonella henselae (Bartonellosis) aka "Cat Scratch Disease" or "Trench Fever"
☐ Borrelia species (other than burgdorferi)
☐ Brucella (Brucellosis)
☐ Coxiella burnetii ("Q Fever")
☐ Ehrlichia (Ehrlichiosis)
☐ Francisella tularensis (Tularemia) aka "Rabbit Fever"
☐ Mycoplasma fermentans
☐ Powassan Viral Encephalitis (Flavirus)
☐ Relapsing fever
☐ Rickettsia aka "Rocky Mountain Spotted Fever"
☐ Tick Borne Encephalitis Virus
☐ Other, not listed _____
☐ No, to my knowledge, I have not been diagnosed with another co-infection in the Lyme+ organism family

---

Please provide any clinical documentation of coinfections above. (if you have any) _____

#### LYME TREATMENT

*For long Lyme or multiple episodes of Lyme with complex or multiple lines of antibiotics, please explain details later in the survey

Have you started or were you treated with antibiotics for acute Lyme disease? _____

What is the name of the antibiotic you were prescribed to treat the most recent episode of acute Lyme Disease? _____

How long are you/were you prescribed to take the antibiotics for the most recent episode of acute Lyme disease? _____

Please list any additional antibiotics or treatments or supplements you have taken for Lyme disease and if helpful (if none, write N/A): _____
Please include approximate dates/duration, dosing, frequency, and route.

What is the approximate date (best guess) when you started your latest course of antibiotics for Lyme infection? _____

What is the approximate date (best guess) you finished the antibiotic? _____

MIT MAESTRO

#### LYME DISEASE COURSE

How would you characterize your symptoms with most recent Lyme infection?

_____

---

How would you briefly describe your most recent Lyme infection?

---

| | Yes | No |
| --- | --- | --- |
| Were you hospitalized with Lyme disease while acutely ill? | ○ | ○ |
| Were you hospitalized for any reason AFTER having acute Lyme disease? | ○ | ○ |

#### LYME DIAGNOSIS

Have you ever received a medical diagnosis of any of the following:
(ICD10 Codes in Parenthesis)

☐ Arthritis due to Lyme disease (A69.23)
☐ Contact with and (suspected) exposure to other bacterial communicable diseases (Z20.818)
☐ Encounter for observation for suspected exposure to other biological agents ruled out (Z03.818)
☐ Encounter for prophylactic measures (Z29.9)
☐ Erythema Migrans (A26.0)
☐ Lyme disease, unspecified (A69.20)
☐ Meningitis symptoms due to Lyme Disease (A69.21)
☐ Neurological disorders due to Lyme disease like Polyneuropathy, cranial neuritis, or Meningoencephalitis (A69.22)
☐ Other conditions associated with Lyme Disease including Myopericarditis caused by Lyme Disease (A69.29)
☐ Other specified spirochetal infections (A69.8)
☐ Personal history of other infectious and parasitic diseases (Z86.19)
☐ Spirochetal infection, unspecified (A69.9)
☐ Other, not listed _____
☐ No, to my knowledge, I have not received any of the above medical diagnoses

---

Please provide clinical documentation of diagnostic code ICD-10-CM provided above, particularly if you DO NOT have a record of a positive Lyme disease test. _____

---

Please briefly explain any other details of your history of tick bite exposure, infection, disease course, treatment or diagnosis of Lyme disease:
(If none write N/A)

#### LONG LYME

Do you have chronic symptoms after acute Lyme disease, sometimes called "Chronic Lyme", "Long Lyme", or even "Post Treatment Lyme Disease Syndrome"?

_____

---

Prior to what date were you completely fine or normal* for you? Said another way, do you remember a time when you were well?
(*when compared to your "healthy" baseline before this illness)

| | Less than 1 month | 1 to 3 months | >3 to 6 months | >6 to 12 months | >1 to 1.5 years | >1.5 to 2 years | More than 2 years | Unknown |
|---|---|---|---|---|---|---|---|---|
| When did your chronic symptoms START after acute Lyme disease? | ○ | ○ | ○ | ○ | ○ | ○ | ○ | ○ |
| How long have you had Long Lyme symptoms? | ○ | ○ | ○ | ○ | ○ | ○ | ○ | ○ |

MIT MAESTRO

### Part C

### MAESTRO Past Medical History

---

---

This survey asks about your past medical history, or what medical conditons/diseases you have been diagnosed with in the past. Diagnoses are listed alphabetically. If on a computer, you can search diagnoses using Control F (Find). If you are not sure about the medical terminology, you can write in the other section and we can link it later.

A separate survey will ask about your current symptoms. This information is very valuable for us to understand for our research of chronic diseases. Importantly, you do not have to answer any questions. However, the questions we require answers to for further participation in the study are highlighted in RED (*must provide value).

---

Survey Date ______________________________

#### MEDICATIONS (Supplements/Vitamins)

Please list all medications, implants, patches, supplements, vitamins, & alternative treatments, the dosage and frequency. Please put each on on a seperate line. If you do not take any, please write NONE.
(Please include drug name, dose, route and frequency (i.e. Tylenol 500 mg tablet by mouth daily as needed))

#### ALLERGIES

Are you allergic to any medications or medicine?

○ Yes
○ No

---

Please list medication allergen and reaction:

---

Do you have seasonal or environmental allergies (pollen, cat/dog dander, bee stings, latex, dust, poison ivy)?

○ Yes
○ No

---

Please list seasonal or environmental allergen and reaction:

---

Do you have any allergies or intolerances to food (peanuts, citrus, milk, lactose intolerance)?

○ Yes
○ No

---

Please list food allergen or intolerance and reaction:

---

Have you ever had an anaphylactic reaction requiring and/or been treated with epinephrine (EPIPEN) for an allergic reaction?

○ Yes
○ No

---

Do you have a prescription for epinephrine (EPIPEN)?

○ Yes
○ No

---

Do you have a history of allergy induced asthma?

○ Yes
○ No

#### Environmental Sensitivities - Do you have a history of being sensitive or very sensitive to the following stimuli:

| | Not Sensitive | Slightly Sensitive | Sensitive | Very Sensitive | Extremely Sensitive |
| --- | --- | --- | --- | --- | --- |
| Medications or supplements (i.e. react strongly to small doses)? | ○ | ○ | ○ | ○ | ○ |
| Bug bites causing large local reactions (swelling, redness, rash) from fleas, mosquitos, ticks, bedbugs, etc.? | ○ | ○ | ○ | ○ | ○ |
| Bug bites causing itching from fleas, mosquitos, ticks, bedbugs, etc.? | ○ | ○ | ○ | ○ | ○ |
| Bug bites causing prolonged inflammatory responses (either large local reactions or itching that lasts a long time)? | ○ | ○ | ○ | ○ | ○ |
| Insect stings causing large local reactions, prolonged inflammatory responses, itching, pain or rashes from bees, ants, wasps, etc.? | ○ | ○ | ○ | ○ | ○ |

MIT MAESTRO

| | | | | | |
|---|---|---|---|---|---|
| Physical touch? | ○ | ○ | ○ | ○ | ○ |
| Metals (gold, silver, nickel, etc.) for clothes or jewelry | ○ | ○ | ○ | ○ | ○ |
| Mold, fungi, mildew or rot? | ○ | ○ | ○ | ○ | ○ |
| Plant oils (poison ivy, poison sumac, etc)? | ○ | ○ | ○ | ○ | ○ |
| Urine, saliva, or excrement from animals (i.e. mice, cats, dogs, livestock)? | ○ | ○ | ○ | ○ | ○ |
| Spices and spicy foods (mucous membranes, stomach, and systemic reaction))? | ○ | ○ | ○ | ○ | ○ |
| Red Meat (Alpha Gal)? | ○ | ○ | ○ | ○ | ○ |
| Smoke from tobacco, marijuana, or vape cartridges? | ○ | ○ | ○ | ○ | ○ |
| Wildfire smoke or air pollution? | ○ | ○ | ○ | ○ | ○ |
| Sunlight exposure? | ○ | ○ | ○ | ○ | ○ |
| Heat and hot weather? | ○ | ○ | ○ | ○ | ○ |
| Cold and cold weather? | ○ | ○ | ○ | ○ | ○ |
| Humidity (humid weather/steam)? | ○ | ○ | ○ | ○ | ○ |
| Barometric pressure changes? | ○ | ○ | ○ | ○ | ○ |
| Perfumes, fragrances, or fragranced products? | ○ | ○ | ○ | ○ | ○ |
| Nail polish, nail polish remover, or hairspray? | ○ | ○ | ○ | ○ | ○ |
| Household cleaning products? | ○ | ○ | ○ | ○ | ○ |
| Insecticides or pesticides? | ○ | ○ | ○ | ○ | ○ |
| Paint or paint thinner? | ○ | ○ | ○ | ○ | ○ |
| New furnishings (i.e. new carpet, new car interior, etc)? | ○ | ○ | ○ | ○ | ○ |
| Diesel or gas engine exhaust? | ○ | ○ | ○ | ○ | ○ |
| Gasoline (i.e. gas when filling up at the station)? | ○ | ○ | ○ | ○ | ○ |
| Fresh tar or asphalt? | ○ | ○ | ○ | ○ | ○ |

MIT MAESTRO

Sensitivity Score ____________________

**For each bug below, please complete the sentence: "I get bitten ____ other people around me."**

| | Less than | Similar to | More than |
| --- | --- | --- | --- |
| Ticks | ○ | ○ | ○ |
| Mosquitoes | ○ | ○ | ○ |

Are there seasons when your overall health is improved or are there seasons where you generally feel better?

○ Yes
○ No

Please select which seasons that you feel better:

☐ Spring
☐ Summer
☐ Fall
☐ Winter

Are there seasons where you generally feel worse?

○ Yes
○ No

Please select which seasons that you feel worse:

☐ Spring
☐ Summer
☐ Fall
☐ Winter

Do you now or have you ever lived or worked in a building with water damage, or a building with a mold problem, that you are aware of?

☐ Yes, currently
☐ Yes, historically
☐ No

---

For all of the body systems listed below, there is an option that says "UNSURE."

This button will show a list of diagnoses from the International Classification of Diseases, Tenth Revision, Clinical Modification [ICD-10-CM] that you can review.

Diagnoses are listed alphabetically. If included, the codes are in brackets [xxx] but may be the general category of illness/disease as they are often further broken down into finer detail by clinicians.

You can write in a diagnosis in the "Other, not listed" field if you are unsure of the medical terminology or cannot find a diagnosis.

You can also use the 'Control F' (find) keyboard function to search these lists.

Tenth Revision, Clinical Modification

#### IMMUNE SYSTEM HISTORY

Do you have a history of an autoimmune condition? (Such as but not limited to: Celiac disease, Raynaud's syndrome, Inflammatory Bowel Disease, Multiple Sclerosis, etc.)

○ Yes
○ No
○ Unsure

---

Please check all that apply:

☐ Addison's Disease
☐ Alopecia
☐ Antiphospholipid Antibody Syndrome (APS)
☐ Celiac Disease
☐ Graves Disease
☐ Hashimoto's Thyroiditis
☐ Idiopathic Throbocytopenic Purpura (ITP)
☐ Inflammatory Bowel Disease (IBD - Crohn's or Ulcerative Colitis)
☐ Lichen Simplex Chronicus/ Lichen Planus
☐ Multiple Sclerosis (MS)
☐ Psoriasis
☐ Raynaud's Syndrome
☐ Rheumatoid Arthritis
☐ Sjögren Syndrome
☐ Systemic Lupus Erythematosus (SLE)
☐ Type 1 Diabetes Mellitus
☐ Vitiligo
☐ None of the above
☐ Other, not listed ______

---

Do you have a history of primary (genetic) immunodeficiency or secondary (environmental/acquired) immunodeficiency (e.g. HIV/AIDS)?
([D80-D84], [B20])

○ Yes
○ No

---

Are you currently taking a medication that suppresses your immunity (e.g. for autoimmune disease or organ transplant)?

○ Yes
○ No

---

Are you currently immmunocompromised (i.e. due to treatment with chemotherapy)?

○ Yes
○ No

---

Do you have any medical issues with your lymph nodes, including abnormally enlarged lymph nodes (lymphadenopathy) or lymphedema?
([I89.1])

○ Yes
○ No

---

Do you have a history of Mast Cell Activation Syndrome (MCAS)?
([D89.40])

○ Yes
○ No

---

Do you have a history of Chronic Inflammatory Response Syndrome (CIRS) or Systemic Inflammatory Response Syndrome (SIRS)?
([R65.10])

○ Yes
○ No

---

How often do you get sick? (i.e. do you have a history of recurrent infections?)

○ Hardly ever
○ Once a year
○ A few times a year
○ Frequently throughout the year

---

Do you have a history of chronic infection(s)? (Such as but not limited to: Cytomegalovirus (CMV), Herpes Simplex Virus (HSV) 1/2, Toxoplasmosis, etc.)

○ Yes
○ No
○ Unsure

---

Please check all that apply (excludes Lyme Disease and Long COVID):

☐ Chlamydial Pneumonia
☐ Cytomegalovirus (CMV)
☐ Epstein-Barr Virus (EBV)/ Human Herpesvirus-4 (HHV-4)
☐ Hepatitis B Virus (HBV)
☐ Hepatitis C Virus (HCV)
☐ Herpes Simplex Virus (HSV) 1/2
☐ Human Immunodeficiency Virus (HIV)/Acquired Immunodeficiency Syndrome (AIDS)
☐ Human Papilloma Virus (HPV)
☐ Mycoplasma Pneumoniae
☐ Parvovirus B19
☐ Rubella virus
☐ Syphilis
☐ Toxoplasmosis
☐ Tuberculosis (TB)
☐ Varicella Zoster Virus (VZV/Shingles)
☐ None of the above
☐ Other, not listed ______

#### NEUROLOGICAL & PSYCHIATRIC HISTORY (BRAIN, SPINAL CORD, & NERVES)

Do you have a history of any neurological and/or psychiatric conditions or diseases of the brain, spinal cord, or nerves? (Such as, but not limited to: headaches, migraines, spinal cord injury, brain tumors, cerebral aneurysm, epilepsy and seizures, etc)

○ Yes
○ No
○ Unsure

Please check all that apply: (if you have an autoimmune condition, please complete in immune section above) (*POTS newly assigned ICD10-CM code G90.A "Disorders of autonomic nervous system" and ME/CFS newly assigned ICD10-CM code G93.32 under "Diseases of the nervous system" as of October 1, 2022)

- ☐ Alzheimer's Disease [G30]
- ☐ Cerebrospinal Fluid Leaks [G96.0]
- ☐ Attention Deficit Hyperactivity Disorder (ADHD) [F90] or Attention Deficit Disorder (ADD)
- ☐ Autistic Disorder [F84.0]
- ☐ Bipolar Disorder [F31]
- ☐ Borderline Personality Disorder [F60.3]
- ☐ Chronic Regional Pain Syndrome (CRPS) [G90.5]
- ☐ Compression of Brain [G93.5] (e.g. Chiari Malformation Type I)
- ☐ Dementia [F02.80]
- ☐ Developmental Disorder of Speech and Language [F80] / Intellectual disabilities [F70-F79]
- ☐ Disorder of the autonomic nervous system, unspecified [G90] (i.e. Dysautonomia)
- ☐ Dissociative and conversion disorders [F44] (e.g. Functional Neurological Disorder (FND))
- ☐ Dyslexia [R48.0]
- ☐ Dystonia [G24] (including Dyskinesia)
- ☐ Eating Disorder [F50] (e.g. Anorexia Nervosa [F50.0], Bulimia Nervosa [F50.2])
- ☐ Encephalitis, myelitis and encephalomyelitis [G04]
- ☐ Epilepsy and recurrent seizures [G40]
- ☐ Fibromyalgia [M79.7]
- ☐ Generalized Anxiety Disorder (GAD) [F41.1]
- ☐ Guillen Barre Syndrome (GBS) [G61.0]
- ☐ Headaches [R51]
- ☐ Hemiparesis or Hemiplegia (one sided weakness or paralysis) [G81]
- ☐ Hereditary and Idiopathic neuropathies [G60] (i.e. Small and Large Fiber)
- ☐ Hyperesthesia (Increased Sensory Skin Sensitivity) [R20.3]
- ☐ Intracranial Hypertension [G93.2]
- ☐ Intracranial Hypotension [G96.81]
- ☐ Major Depressive Disorder [F32-F33]
- ☐ Migraine [G43]
- ☐ Movement Disorder [G25]
- ☐ Multiple Sclerosis (MS) [G35]
- ☐ Myalgic Encephalomyelitis/ Chronic Fatigue Syndrome (ME/CFS) [G93.32*]
- ☐ Obsessive Compulsive Disorder (OCD) [F42]
- ☐ Orthostatic Hypotension [I95.1]
- ☐ Other specified diseases of spinal cord (e.g. Acquired Tethered Cord Syndrome) [G95.89]
- ☐ Panic Disorder [F41]
- ☐ Parkinson's Disease [G20]
- ☐ Phobic Anxiety Disorders [F40]
- ☐ Post-Concussional Syndrome [F07.81]
- ☐ Post Traumatic Stress Disorder (PTSD) [F43.1] or Complex (C-PTSD)
- ☐ Postural Orthostatic Tachycardia Syndrome (POTS) [G90.A*]
- ☐ Schizophrenia [F20]
- ☐ Somatization Disorder [F45] (Including Hypochondriacal disorder [F45.2] and Body Dysmorphic Disorder [F45.22])
- ☐ Spinal Cord Injury (Lumbar/Sacral [S34], Thoracic [S24], Cervical [S14] Spine)
- ☐ Vascular syndromes of brain in cerebrovascular diseases [G46]) (e.g. Stroke)
- ☐ Substance Use Disorder (SUD) (psychoactive [F11-19], non-psychoactive [F55])
- ☐ Tic Disorder [F95] (including Tourette's Disorder [F95.2]
- ☐ Traumatic Brian Injury (TBI) [S06] (includes concussion [S06.01])
- ☐ None of the above
- ☐ Other, not listed ______

#### SLEEP

Do you have any history of sleep disturbances or issues with sleep? (Such as, but not limited to: Insomnia. sleep terrors, sleep apnea, snoring, etc)

- ○ Yes
- ○ No
- ○ Unsure

---

Please check all that apply: (if you have an autoimmune condition, please complete in immune section above)

- ☐ Circadian Rhythm Sleep Disorder (i.e. Delayed Sleep Phase Disorder)
- ☐ Hypersomnia (i.e. Excessive Daytime Sleepiness)
- ☐ Insomnia
- ☐ Insufficient Sleep Syndrome
- ☐ Narcolepsy
- ☐ Obstructive Sleep Apnea
- ☐ Restless Legs Syndrome
- ☐ Sleep Latency (i.e. Taking more than 30 minutes to fall asleep)
- ☐ Sleep Terrors/ Nightmare Disorder
- ☐ Sleep Walking
- ☐ Snoring
- ☐ None of the above
- ☐ Other, not listed _____

---

On average, what time do you typically fall asleep at night?

______________________________
(24 hour clock)

---

On average, what time do you typically wake up in the morning during the week?

______________________________
(24 hour clock)

---

Do you wake up unrefreshed after sleeping?

- ○ Yes
- ○ No

---

Do you regularly take naps during the day?

- ○ Yes
- ○ No

MIT MAESTRO

#### OCULAR HISTORY (EYE)

Do you have any history of diseases/conditions of the eye(s)? (Such as but not limited to: Astigmatism, Glaucoma, Retinal Detachment, Myopia (Nearsightedness), etc.)

- ○ Yes
- ○ No
- ○ Unsure

---

Please check all that apply: (if you have an autoimmune condition, please complete in immune section above)

- ☐ Amblyopia ("Lazy Eye")
- ☐ Accommodative Insufficiency
- ☐ Astigmatism
- ☐ Chronic/recurrent conjunctivitis ("Pinkeye")
- ☐ Convergence Insufficiency
- ☐ Glaucoma
- ☐ Hyperopia (Farsightedness)
- ☐ Impaired Visual Contrast Sensitivity
- ☐ Loss of Vision/ Blindness
- ☐ Myopia (Nearsightedness)
- ☐ Nystagmus
- ☐ Oculomotor Dysfunction
- ☐ Photophobia (Sensitivity to light)
- ☐ Post Trauma Vision Syndrome (PTVS)
- ☐ Retinal Detachment
- ☐ Retinopathy
- ☐ Strabismus (Including Exophoria, Extropia, Hypertropia, Hypotropia)
- ☐ Visual Midline Shift Syndrome (VMSS)
- ☐ None of the above
- ☐ Other, not listed _____

---

Do you wear corrective eye glasses or contact lenses?

- ○ Yes
- ○ No

#### EARS, NOSE, THROAT HISTORY (ENT)

Do you have any history of diseases/conditions of the eyes, ears, nose or throat (ENT)? (Such as, but not limited to: Tinnitus, recurrent sinus infections, recurrent ear infections, etc.)

- ○ Yes
- ○ No
- ○ Unsure

---

Please check all that apply: (if you have an autoimmune condition, please complete in immune section above)

- ☐ Chronic/recurrent otitis media (Ear infections)
- ☐ Chronic/recurrent pharyngitis (Sore throat)
- ☐ Chronic/recurrent sinusitis (Sinus infections)
- ☐ Chronic/recurrent tonsillitis and adenoiditis
- ☐ Cracked tooth/teeth (Non-trauma related)
- ☐ Loss of Hearing/Deafness
- ☐ Phonophobia/ Hyperacusis (Sensitivity to sound)
- ☐ Tinnitus
- ☐ None of the above
- ☐ Other, not listed _____

---

Have you ever received a diagnosis of gingivitis and/or periodontal diseases?

○ Yes
○ No

---

| | Never | Rarely | Occasionally | Often | Very Often |
| --- | --- | --- | --- | --- | --- |
| How regularly do you typically visit the dentist? | ○ | ○ | ○ | ○ | ○ |
| How regularly do you suffer from cavities or tooth caries? | ○ | ○ | ○ | ○ | ○ |

---

Have you ever tested positive for strep throat (also called S. pyogenes or Group A Strep Pharyngitis)?

○ Yes
○ No

---

More than once?

○ Yes
○ No

---

Have you ever had any Strep complications?

☐ No Complications
☐ Scarlet fever
☐ Rheumatic fever
☐ Abscesses (pockets of pus) around the tonsils or in the neck
☐ Post-streptococcal glomerulonephritis (a kidney disease)
☐ Other, not listed _____

---

Do you have a history of Pediatric Acute-Onset Neuropsychiatric Syndrome (PANS) or Pediatric Autoimmune Neuropsychiatric Disorders Associated with Streptococcal infections (PANDAS) [D89.89]?

○ Yes
○ No

#### PULMONARY SYSTEM HISTORY (LUNGS)

Do you have any history of pulmonary conditions or diseases? (Such as, but not limited to: Asthma, Pneumonia, Chronic Bronchitis, Pulmonary Fibrosis, Chronic Obstructive Pulmonary Disease (COPD), etc.)

○ Yes
○ No
○ Unsure

---

Please check all that apply: (if you have an autoimmune condition, please complete in immune section above)

- ☐ Acute Respiratory Distress Syndrome (ARDS)
- ☐ Asthma
- ☐ Atelectasis
- ☐ Chronic Obstructive Pulmonary Disease (COPD)
- ☐ Chronic Bronchitis
- ☐ Cystic Fibrosis (CF)
- ☐ Emphysema
- ☐ Lymphangioleiomyomatosis (LAM)
- ☐ Pleural Effusion
- ☐ Pneumonia
- ☐ Pneumothorax/ Collapsed Lung
- ☐ Pulmonary Edema
- ☐ Pulmonary Fibrosis
- ☐ Sarcoidosis of Lung
- ☐ None of the above
- ☐ Other, not listed _____

#### CARDIOVASCULAR SYSTEM HISTORY (HEART & BLOOD VESSELS)

Do you have any history or have you ever been told you have or may have cardiovascular conditions or diseases?

Such as, but not limitted to:

Hypertension (High Blood Pressure) Hypotension (Low Blood Pressure) Aneurism Myocardial Infarction (Heart Attack) Stroke Varicose Veins Hemorrhoids Coronary Artery Disease Deep Vein Thrombosis (DVT) (Blood clots)

- ○ Yes
- ○ No
- ○ Unsure

---

Please check all that apply: (if you have an autoimmune condition, please complete in immune section above)
(*POTS is classified under neuropsychiatric)

- ☐ Aneurism
- ☐ Angina
- ☐ Bradycardia (Slow Heart Rate)
- ☐ Cardiac Arrhythmia
- ☐ Cardiac Defects/ Congenital Diseases
- ☐ Cardiomyopathy (Enlarged Heart)
- ☐ Coronary Artery Disease
- ☐ Esophageal Varices
- ☐ Heart Failure
- ☐ Hemorrhoids
- ☐ Hypertension (High Blood Pressure)
- ☐ Hyperlipidemia (High Cholesterol)
- ☐ Hypotension (Low Blood Pressure)
- ☐ Myocardial Infarction (Heart Attack)
- ☐ Mitral Valve Prolapse
- ☐ Tachycardia (Fast Heart Rate)
- ☐ Telangiectasias (Spider Veins)
- ☐ Varicose Veins
- ☐ Venous Insufficiency, chronic, peripheral (Blood Pooling)
- ☐ Thrombus (Blood Clot), Deep Vein Thrombosis (DVT) or Pulmonary Embolism (PE)
- ☐ Nontraumatic intracerebral hemorrhage (Hemorrhagic Stroke)
- ☐ None of the above
- ☐ Other, not listed _____

#### HEMATOLOGIC HISTORY (BLOOD)

Do you have any history of hematologic conditions or diseases?

Such as, but not limited to:

Anemia Sickle Cell Disease Leukemia (any blood disease) etc.

- ○ Yes
- ○ No
- ○ Unsure

---

Please check all that apply: (if you have an autoimmune condition, please complete in immune section above)

- ☐ Amyloidosis
- ☐ Anemia
- ☐ Disseminated Intravascular Coagulation (DIC)
- ☐ Hemorrhage
- ☐ Thrombocytopenia (Low Platelets)
- ☐ Neutropenia (Low White Blood Cells)
- ☐ Sickle Cell Disease
- ☐ None of the above
- ☐ Other, not listed _____

#### GASTROINTENSTINAL HISTORY (DIGESTIVE/STOMACH/INTESTINES)

Do have a history of a gastrointestinal or digestive condition or disease? (Such as, but not limited to: Reflux, Rectal Prolapse, Diverticulitis, Recurrent Nausea and Vomiting, Recurrent Diarrhea, Indigestion, SIBO, IBS ,etc.)

- ○ Yes
- ○ No
- ○ Unsure

Please check all that apply: (if you have an autoimmune condition, please complete in immune section above)

☐ Abdominal Distension/Bloating
☐ Bacterial Intestinal Infection (i.e. Small Intestinal Bacterial Overgrowth (SIBO))
☐ Chronic/Recurrent Constipation
☐ Chronic/Recurrent Diarrhea
☐ Chronic/Recurrent Dyspepsia (Indigestion)
☐ Chronic/Recurrent Gastroenteritis and Colitis
☐ Chronic/Recurrent Nausea and Vomiting
☐ Diverticulosis/Diverticulitis
☐ Esophageal Dyskinesia
☐ Fecal Incontinence
☐ Gastric Ulcer
☐ Gastroparesis
☐ Gastroesophageal Reflux Disease (GERD) (Heartburn)
☐ Intestinal Malabsorption
☐ Intestinal Parasites
☐ Irritable Bowel Syndrome (IBS = Chronic Diarrhea/Constipation)
☐ Nutritional Anemias (Iron, B12, Folate)
☐ Nutritional Deficiency (Other)
☐ Ostomy (Colostomy or Ileostomy)
☐ Pelvic Outlet Obstruction
☐ Perforation of Intestine
☐ Postgastric Surgery Syndromes (i.e. Dumping Syndrome)
☐ Rectal Prolapse
☐ Toxic Megacolon
☐ None of the above
☐ Other, not listed _____

#### HEPATOBILIARY HISTORY (LIVER & GALLBLADDER)

Do have a history of a liver or hepatobiliary condition or disease? (Such as, but not limited to: Ascites, Gallstones, Cirrhosis, Chronic Liver Disease, Viral Hepatitis, Steatohepatitis (Fatty Inflammation of the Liver, etc.).

○ Yes
○ No
○ Unsure

Please check all that apply: (if you have an autoimmune condition, please complete in immune section above)

☐ Ascites
☐ Cholecystitis (Gallbladder Inflammation)
☐ Cholelithiasis (Gallstones)
☐ Chronic Liver Disease
☐ Cirrhosis
☐ Elevation of levels of liver transaminase levels
☐ Nonalcoholic Steatohepatitis (NASH) (Fatty Inflammation of Liver)
☐ Alcoholic Steatohepatitis (Fatty Inflammation of Liver)
☐ Viral Hepatitis
☐ None of the above
☐ Other, not listed _____

MIT MAESTRO

#### GENITOURINARY, REPRODUCTIVE, & OB/GYN HISTORY

If you would rather not complete this section it is OK to skip.

---

Do you currently have a uterus?

○ Yes
○ No

---

Has your uterus been surgically removed (hysterectomy)?

○ Yes
○ No

---

Do you currently have an ovary or ovaries?

○ Yes
○ No

---

Has one or more of your ovaries been surgically removed? (salpingoophorectomy = fallopian tube and ovaries removed, oophorectomy = ovaries removed)

○ Yes, both
○ Yes, one
○ No

---

Do you have an "open" vagina that has not been not been surgically closed (such as for prolapse or gender affirming care) or severely scarred due to trauma?
( [Question was previously asked during the consent process and is relevant to the Vaginal/Menstrual Sample Collections])

○ Yes
○ No

---

Are you menopausal or "post menopausal" (i.e. have not had vaginal bleeding for at least 12 months)?
(*If your menstrual cycle has not stopped for a full 12 months and you have not had your ovaries removed, you are considered PERIMENOPAUSAL)

○ Yes
○ No

---

Are you menopausal or "post menopausal" (i.e. have not had vaginal bleeding for at least 12 months)?
(*If your menstrual cycle has not stopped for a full 12 months and you have not had your ovaries removed, you are considered PERIMENOPAUSAL)

○ Yes
○ No

---

What was the first day of bleeding with your last menstrual period (LMP)?

______________________________
(Can be approximate)

---

Do you have regular/monthly menstrual cycles?

○ Yes
○ No

---

Do you have regular/monthly menstrual cycles?

○ Yes
○ No

---

Do you know why you do not have regular/monthly menstrual cycles?

○ I don't know
○ I am on hormonal medication which alter my menstrual cycles
○ My ovaries have been surgically removed
○ I am perimenopausal
○ I am pregnant
○ Other, not listed _____

---

Do you have regular/monthly menstrual cycles?

○ Yes
○ No

---

Do you know why you do not have regular/monthly menstrual cycles?

○ I don't know
○ I am on hormonal medication which alter my menstrual cycles
○ My ovaries have been surgically removed
○ I am perimenopausal
○ I am pregnant
○ Other, not listed _____

---

How many days do you estimate your menstrual cycle lasts (start of bleeding until your next period starts)?

______________________________
(Average is 28 days, Normal range is anywhere from 21 to 45 days (ACOG))

---

How many days of bleeding do you typically have during your menstrual period?

______________________________
(A normal menstrual period generally lasts up to 7 days (ACOG))

---

How would you typically categorize the amount of bleeding during your menstrual period?

☐ Very Light/ Spotting
☐ Light
☐ Moderate
☐ Heavy

---

What menstrual products do you typically use?

☐ None "Freebleeding"
☐ Pad
☐ Tampon
☐ Menstrual cup/ Diva cup
☐ Menstrual disc
☐ Reusable period underwear
☐ Other, not listed ______

---

| | Never | Rarely | Sometimes | Often |
|---|---|---|---|---|
| Take time off from work due to pain and/or other menstrual symptoms? | ○ | ○ | ○ | ○ |
| Take pain relieving medication like NSAIDS? | ○ | ○ | ○ | ○ |
| Bleed through a pad, tampon, or menstrual cup in an hour? | ○ | ○ | ○ | ○ |
| Take iron supplements or get medical treatment due to blood loss/ anemia? | ○ | ○ | ○ | ○ |

---

Please confirm if you are taking any hormonal medications, implants, or supplements (estrogen, birth control pills, hormonal IUD, Nexplanon)?

○ Yes
○ No

---

Do you have any history of genitourinary, reproductive, or gynecologic conditions or diseases? (Such as, but not limited to: Endometriosis, Infertility, Ovarian Cysts, Erectile Dysfunction, Testicular Torsion, Uterine Fibroids, Painful Periods, Painful Intercourse, Prostate Hyperplasia, etc.)

○ Yes
○ No
○ Unsure

---

Please check all that apply: (if you have an autoimmune condition, please complete in immune section above)

- ☐ Accidental puncture and laceration of a genitourinary system organ or structure during a genitourinary system procedure
- ☐ Adenomyosis
- ☐ Chronic/Recurrent Pelvic and Perineal Pain
- ☐ Congenital Malformations of Genital Organs
- ☐ Dysmenorrhea (Painful Periods)
- ☐ Dyspareunia (Painful Intercourse)
- ☐ Endometriosis
- ☐ Erectile Dysfunction
- ☐ Fistula
- ☐ Fungal Infections (Yeast/Candida)
- ☐ Genitourinary Syndrome of Menopause (GSM)
- ☐ Infertility
- ☐ Irregular Intermenstrual Bleeding
- ☐ Menorrhagia (Heavy Periods)
- ☐ Orchitis
- ☐ Ovarian Cysts
- ☐ Ovarian Torsion
- ☐ Pelvic Inflammatory Disease (PID)
- ☐ Pelvic Organ Prolapse (POP)
- ☐ Polycystic Ovarian Syndrome (PCOS)
- ☐ Pre-Menstrual Dysphoric Disorder (PMDD)
- ☐ Prostate Hyperplasia (Benign)
- ☐ Sexually Transmitted Infections (STI)
- ☐ Testicular Torsion
- ☐ Undescended and ectopic testicle
- ☐ Uterine Fibroids
- ☐ Uterine or Cervical Polyp(s)
- ☐ Vulvovaginal Atrophy & Dryness
- ☐ Vulvovaginitis (Subacute or Chronic)
- ☐ None of the above
- ☐ Other, not listed ______

---

Are you currently pregnant?

- ○ Yes
- ○ No

---

Have you ever been pregnant?

- ○ Yes
- ○ No

---

| | 0 | 1 | 2 | 3 | 4 | 5 | 6 | 7 | 8 | 9 | 10 | >10 |
|---|---|---|---|---|---|---|---|---|---|---|---|---|
| How many times have you been pregnant? (includes a current pregnancy) | ○ | ○ | ○ | ○ | ○ | ○ | ○ | ○ | ○ | ○ | ○ | ○ |
| How many live births have you had? | ○ | ○ | ○ | ○ | ○ | ○ | ○ | ○ | ○ | ○ | ○ | ○ |

Please check all that apply: (if you have an autoimmune condition, please complete in immune section above)

- ☐ Abnormalities of Gait and Mobility
- ☐ Congenital Musculoskeletal Deformities
- ☐ Critical Illness Myopathy
- ☐ Degenerative Disc Disease
- ☐ Difficulty in walking
- ☐ Dystonia
- ☐ Ehlers Danlos Syndrome (EDS)
- ☐ Hernia (Inguinal, Umbilical, Diaphragmatic)
- ☐ Hypermobility Syndrome or Hypermobility Spectrum Disorder (HSD)
- ☐ Intervertebral Disc Displacement
- ☐ Muscle or Tendon Avulsion/Rupture
- ☐ Muscle Atrophy/Wasting
- ☐ Muscle Contracture
- ☐ Muscle Cramp and Spasm
- ☐ Muscle Weakness
- ☐ Muscular Dystrophy
- ☐ Myalgia (Muscle Pain)
- ☐ Osteoarthritis
- ☐ Osteoporosis
- ☐ Osteopenia
- ☐ Postural Kyphosis
- ☐ Postural Lordosis
- ☐ Postural Scoliosis
- ☐ Recurrent Bone Fracture
- ☐ Recurrent Joint Dislocation
- ☐ Repeated Falls
- ☐ Sarcopenia
- ☐ Spinal Instability, Cervical Region (Craniocervical Instability)
- ☐ Sprain of Ligaments of Cervical Spine (i.e. Whiplash Injury)
- ☐ Sprain of Ligaments
- ☐ Tendonitis
- ☐ Traumatic Amputation
- ☐ None of the above
- ☐ Other, not listed ______

| | Less than 1 month | 1 to 3 months | >3 to 6 months | >6 to 12 months | >1 to 2 years | More than 2 years | Unknown |
| --- | --- | --- | --- | --- | --- | --- | --- |
| While actively trying to get pregnant, what was the longest that it took you to conceive? | ○ | ○ | ○ | ○ | ○ | ○ | ○ |

Do you have any history of conditions, diseases or complications during pregnancy, birth, or postpartum? (Such as, but not limited to: Eclampsia, Gestational Diabetes, Miscarriage, Preterm Labor, Postpartum Depression, etc.)

- ○ Yes
- ○ No
- ○ Unsure

MIT MAESTRO

Please check all that apply: (if you have an autoimmune condition, please complete in immune section above)

☐ Abruptio Placentae (Placental Abruption)
☐ Eclampsia
☐ Ectopic Pregnancy
☐ Gestational Hypertension
☐ Gestational Diabetes
☐ Hemolysis, Elevated Liver enzymes and Low Platelet count (HELLP Syndrome)
☐ Hyperemesis Gravidarum
☐ Incompetence of Cervix Uteri
☐ Miscarriage
☐ Placenta Accreta
☐ Placenta Percreta
☐ Postpartum Depression
☐ Postpartum Hemorrhage
☐ Postpartum Psychosis
☐ Preeclampsia
☐ Preterm Labor
☐ Recurrent Miscarriage
☐ Rupture of uterus during labor
☐ Stillbirth
☐ None of the above
☐ Other, not listed _____

#### URINARY SYSTEM HISTORY

Do you have any history of urinary or kidney conditions or diseases? (Such as, but not limited to: Kidney Stones, Bladder Prolapse, Blood in Urine, Nephrotic Syndrome, Recurrent Urinary Tract Infections, etc.)

○ Yes
○ No
○ Unsure

Please check all that apply: (if you have an autoimmune condition, please complete in immune section above)

☐ Acute Kidney Injury (AKI)
☐ Chronic Kidney Disease (CKD)
☐ Chronic/Recurrent Urinary Tract Infections (UTI)
☐ Cystic Kidney Disease
☐ Cystocele (Bladder Prolapse)
☐ Dysuria (Painful Urination)
☐ Genetic Kidney Disorder
☐ Hematuria (Blood in Urine)
☐ Interstitial Cystitis (Chronic Bladder Pain Syndrome)
☐ Nephrotic Syndrome
☐ Neuromuscular dysfunction of bladder (Neurogenic Bladder)
☐ Pyelonephritis
☐ Renal Calculi (Kidney Stones)
☐ Urinary Incontinence (Stress/Overactive Bladder)
☐ Urostomy
☐ None of the above
☐ Other, not listed _____

MIT MAESTRO

#### MUSCULOSKELETAL SYSTEM HISTORY (MUSCLES & BONES)

Which is your dominant side or hand?

- ☐ Right Side
- ☐ Left Side
- ☐ I am ambidextrous and able to use my right and left hands equally well
- ☐ I am unable to use the side I was previously dominant with due to injury or illness
- ☐ As a child I was encouraged to use the side that did not come naturally to me

---

Do you have any history of musculoskeletal conditions or diseases? (Such as, but not limited to: Recurrent Bone Fracture, Recurrent Joint Dislocation, Repeated Falls, Muscle Weakness, Difficulty in walking, Osteoporosis, Tendonitis, Ehlers Danlos Syndrome (EDS), etc.)

- ○ Yes
- ○ No
- ○ Unsure

---

Please check all that apply: (if you have an autoimmune condition, please complete in immune section above)

- ☐ Abnormalities of Gait and Mobility
- ☐ Congenital Musculoskeletal Deformities
- ☐ Critical Illness Myopathy
- ☐ Degenerative Disc Disease
- ☐ Difficulty in walking
- ☐ Dystonia
- ☐ Ehlers Danlos Syndrome (EDS)
- ☐ Hernia (Inguinal, Umbilical, Diaphragmatic)
- ☐ Hypermobility Syndrome or Hypermobility Spectrum Disorder (HSD)
- ☐ Intervertebral Disc Displacement
- ☐ Muscle or Tendon Avulsion/Rupture
- ☐ Muscle Atrophy/Wasting
- ☐ Muscle Contracture
- ☐ Muscle Cramp and Spasm
- ☐ Muscle Weakness
- ☐ Muscular Dystrophy
- ☐ Myalgia (Muscle Pain)
- ☐ Osteoarthritis
- ☐ Osteoporosis
- ☐ Osteopenia
- ☐ Postural Kyphosis
- ☐ Postural Lordosis
- ☐ Postural Scoliosis
- ☐ Recurrent Bone Fracture
- ☐ Recurrent Joint Dislocation
- ☐ Repeated Falls
- ☐ Sarcopenia
- ☐ Spinal Instability, Cervical Region (Craniocervical Instability)
- ☐ Sprain of Ligaments of Cervical Spine (i.e. Whiplash Injury)
- ☐ Sprain of Ligaments
- ☐ Tendonitis
- ☐ Traumatic Amputation
- ☐ None of the above
- ☐ Other, not listed _____

MIT MAESTRO

#### DERMATOLOGIC HISTORY (SKIN)

Do you have any history of dermatologic conditions or diseases? (Such as, but not limited to: Atopic Dermatitis (Eczema), Rosacea, Hives, Cystic Acne, Stretch Marks, etc.)

- ○ Yes
- ○ No
- ○ Unsure

---

Please check all that apply: (if you have an autoimmune condition, please complete in immune section above)

- ☐ Acne Vulgaris
- ☐ Anhidrosis (Reduced Sweating)
- ☐ Atopic Dermatitis (Eczema)
- ☐ Cystic Acne
- ☐ Extensive Burns Regardless of Severity
- ☐ Generalized Hyperhidrosis (Excessive Sweating)
- ☐ Hirsutism
- ☐ Hidradenitis Suppurativa
- ☐ Hypertrophic Scar (Keloid)
- ☐ Keratosis Pilaris (Painless bumps on back of arms or thighs)
- ☐ Rosacea
- ☐ Striae atrophicae (Stretch Marks)
- ☐ Uticaria (Hives)
- ☐ None of the above
- ☐ Other, not listed _____

#### ENDOCRINE HISTORY (GLANDS)

Do you have any endocrine conditions or diseases? (Such as, but not limited to: Diabetes, Hyperthyroidism, etc.)

- ○ Yes
- ○ No
- ○ Unsure

---

Please check all that apply: (if you have an autoimmune condition, please complete in immune section above)

- ☐ Hyperthyroidism
- ☐ Hypothyroidism
- ☐ Type 2 Diabetes Mellitus
- ☐ Other, not listed _____

#### ONCOLOGY HISTORY (CANCER)

Do you have any history of cancer?

- ○ Yes
- ○ No

---

Please explain your cancer history briefly:
(i.e. type, grade, stage, treatment, maintenance, relapse, remission)

#### TRAUMA HISTORY [Trigger Warning/ Gentle Reminder: you are not required to answer any of these questions]

Do you have any history of trauma?
Including the follow-select all that apply

- ☐ Yes
- ☐ No
- ☐ Unsure
- ☐ Physical
- ☐ Emotional
- ☐ Sexual
- ☐ Other _____
- ☐ Prefer Not To Answer

#### PAST SURGICAL HISTORY

Have you ever had surgery?
(Please include any medical or dental implants/hardware as well as medical or dental surgeries.)

- ○ Yes
- ○ No

---

Please list type and date (can be approximate) of surgeries:

#### FAMILY HISTORY

Do you have any potentially relevant family history (autoimmune conditions, allergies, cancer, dementia)?

- ○ Yes
- ○ No

---

Please list family member and disease/condition with approximate age of diagnosis

---

Please select your ancestral ethnic background.

- ☐ African
- ☐ Ashkenazi Jewish
- ☐ Asian
- ☐ European
- ☐ French Canadian, Cajun
- ☐ Hispanic
- ☐ Mediterranean
- ☐ Prefer Not To Answer
- ☐ Other, not listed _____

MIT MAESTRO

#### SOCIAL HISTORY

Home Life

---

What is your marital status?

- ○ Civil Union
- ○ Divorced
- ○ Domestic Partnership
- ○ Married
- ○ Single
- ○ Separated
- ○ Widowed
- ○ Prefer not to answer
- ○ Other, not listed _____

---

Do you have children?
(Biological, Step, or Adopted)

- ○ Yes
- ○ No

---

How would you characterize the location (area) where you live?

- ○ Urban
- ○ Suburban
- ○ Rural

---

How would you best describe the place (dwelling) that you currently live in?

- ○ Single-detached house
- ○ Semi-detached house
- ○ Row house
- ○ Apartment or flat in a duplex
- ○ Apartment in a building that has 5 or more floors
- ○ Apartment in a building that has fewer than 5 floors
- ○ Other single-attached house
- ○ Mobile home
- ○ Other movable dwelling
- ○ Collective dwelling (hospital, nursing home or residence for senior citizens, residential care facility, shelter, correctional institution or custodial facility, shelter, safe house, lodging or rooming house, or religious establishment)
- ○ None, I am currently unhoused
- ○ Other, not listed

---

______________________________

---

How many other people currently live with you (please check all that apply):

- ☐ None, I live alone
- ☐ Roommate(s)
- ☐ Parent(s) (your own or of partner/spouse)
- ☐ Partner or spouse
- ☐ Child or children (includes biological, step and adoptive)
- ☐ Other, not listed _____

---

Do you have a pet?

○ Yes
○ No

---

Please check all that apply:

☐ Cat
☐ Dog
☐ Rabbit
☐ Horse
☐ Bird
☐ Other ______

---

Is your pet/ Are your pets given flea and tick prevention?

○ Yes
○ No

---

| | Never | Rarely | Sometimes | Often | Always |
| --- | --- | --- | --- | --- | --- |
| Do you spend free time hiking/walking outdoors or camping? | ○ | ○ | ○ | ○ | ○ |
| Do you spend free time doing gardening or yardwork? | ○ | ○ | ○ | ○ | ○ |
| Do you perform tick checks on yourself or your family after being outdoors? | ○ | ○ | ○ | ○ | ○ |

---

#### Education & Employment

What grade or degree have you completed in school?

○ Less than high school
○ Some high school
○ High school degree or GED
○ Partial college (at least 1 year) or specialized training
○ Standard college degree
○ Graduate or professional degree, including masters and doctorate

---

What is your current work status? (Select all that apply)

☐ Yes, working full time
☐ Yes, working part time
☐ Yes, working per diem or contractor
☐ Student
☐ Receiving disability benefits
☐ Retired
☐ No, I am not currently employed

---

What is your occupation?

______________________________

---

Does your occupation require significant time working outdoors? ______

##### Substance Use

ALCOHOL
Do you currently drink alcohol? _____
How often do you have a drink containing alcohol? _____
Did you drink alcohol in the past? _____
How often did you have a drink containing alcohol? _____

TOBACCO PRODUCTS
Do you currently use tobacco products? _____
How often do you use tobacco products? _____
Did you use tobacco products in the past? _____
How often did you use tobacco products? _____

SMOKING OR VAPING (Any Substance)
Do you currently smoke or vape any substance? _____
How often do you smoke or vape any substance? _____
Did you smoke or vape any substance in the past? _____
How often did you smoke or vape any substance? _____

#### ADDITIONAL HISTORY

While some patients report that their chronic illness occurred directly after an acute infection, upon reflection, many can identify additional triggers or "multiple hits" to their illness onset or worsening of their symptoms over time.

If you can remember and would like to share, we are interested to learn more about your chronic disease trajectory below. Order and dates of events are important to include.

(Examples of potential triggers or "hits" include: motor vehicle accident, fall, surgery, other injury, mold exposure, chemical exposure, infection/illness, reaction to medication, vaccine reaction, pregnancy, childbirth, puberty, menopause, traumatic or stressful life event)

---

Please list any additional clinical trials or research studies that you are currently enrolled in:

---

Do you have any other relevant past medical history not listed above that you would like the research team to know?

---

Would you like to upload any additional medical records, especially if remarkable or abnormal results?

○ Yes
○ No

---

Please briefly explain the important findings you would like the research team to know and review:

---

Please upload any additional medical records that you would like the research team to have (lab work, imaging reports/images, other tests, consults):

---

Please upload any additional medical records that you would like the research team to have (lab work, imaging reports/images, other tests, consults):

---

Please upload any additional medical records that you would like the research team to have (lab work, imaging reports/images, other tests, consults):

---

CLINICAL CONTACT

### Part D

### MAESTRO Current Symptoms Review Of Systems

Please complete the following survey on your Current Symptoms & Review of Systems below.

Thank you!

Tal Research Group

---

This survey asks about your current symptoms and symptoms you have experienced in the last 2-4 weeks. Clinicians sometimes call this a "Review of Systems." Symptoms are listed alphabetically. This information is very valuable for us to understand for our research on Lyme Disease, COVID-19 and Long COVID. Importantly, you do not have to answer any questions. However, the questions we require answers to for further participation in the study are highlighted in RED (*must provide value).

---

Over the last month, how has your health been?

- ○ Excellent
- ○ Very good
- ○ Good
- ○ Fair
- ○ Poor

---

Over the last month, how much has your main condition (the condition that causes you the most problems and discomfort) affected your life?

- ○ Not at all
- ○ A little
- ○ Some
- ○ A lot

---

**Over the last month, how well could you:**

| | Extremely well | Very well | Fairly well | Poorly | Not at all |
| --- | --- | --- | --- | --- | --- |
| Walk without support (such as a brace, cane, or walker)? | ○ | ○ | ○ | ○ | ○ |
| Fall asleep when you wanted to? | ○ | ○ | ○ | ○ | ○ |
| Sleep through the night? | ○ | ○ | ○ | ○ | ○ |
| Think, concentrate, and remember things? | ○ | ○ | ○ | ○ | ○ |
| Control your emotions? | ○ | ○ | ○ | ○ | ○ |
| Take care of your personal needs? | ○ | ○ | ○ | ○ | ○ |
| Meet your responsibilities at work, school, or home? | ○ | ○ | ○ | ○ | ○ |
| Participate in your favorite social and leisure activities? | ○ | ○ | ○ | ○ | ○ |

---

Were the selections about your abilities this last month unusual compared to your typical baseline?

- ○ Yes
- ○ No

---

Please explain:

#### Over the last month, how often did you:

| | All of the time | Most of the time | Some of the time | None of the time |
| --- | --- | --- | --- | --- |
| Feel good about yourself? | ○ | ○ | ○ | ○ |
| Find meaning in your life? | ○ | ○ | ○ | ○ |
| Feel connected to others? | ○ | ○ | ○ | ○ |
| Feel able to live the life you wanted? | ○ | ○ | ○ | ○ |

---

Were your above selections about this last month unusual compared to your typical baseline?

○ Yes
○ No

---

Please explain:

---

CORE SYMPTOMS

#### STRESS

Please rate the severity of any stress over the past month

○ None
○ Mild
○ Moderate
○ Severe

---

Is your above selection regarding stress unusual compared to your typical baseline?

○ Yes
○ No

---

Please explain:

#### PAIN

Please rate the severity of any pain over the past month

○ None
○ Mild
○ Moderate
○ Severe

Please select the body areas where you currently have pain:

(You can either click on the listed options below or on the body map to provide your answers.)

- ☐ Cranium (front-right)
- ☐ Cranium (front-left)
- ☐ Face (front-right)
- ☐ Face (front-left)
- ☐ Neck (front-right)
- ☐ Neck (front-left)
- ☐ Shoulder (front-right)
- ☐ Chest (front-right)
- ☐ Chest (front-left)
- ☐ Shoulder (front-left)
- ☐ Bicep (front-right)
- ☐ Bicep (front-left)
- ☐ Elbow (front-right)
- ☐ Elbow (front-left)
- ☐ Forearm (front-right)
- ☐ Abdomen (front-right)
- ☐ Abdomen (front-left)
- ☐ Forearm (front-left)
- ☐ Wrist (front-right)
- ☐ Hip (front-right)
- ☐ Pubic (front-right)
- ☐ Pubic (front-left)
- ☐ Hip (front-left)
- ☐ Wrist (front-left)
- ☐ Hand (palm-right)
- ☐ Upper Leg (front-right)
- ☐ Upper Leg (front-left)
- ☐ Hand (palm-left)
- ☐ Knee (front-right)
- ☐ Knee (front-left)
- ☐ Lower Leg (front-right)
- ☐ Lower Leg (front-left)
- ☐ Ankle (front-right)
- ☐ Ankle (front-left)
- ☐ Foot (top-right)
- ☐ Foot (top-left)
- ☐ Cranium (back-left)
- ☐ Cranium (back-right)
- ☐ Head (back-left)
- ☐ Head (back-right)
- ☐ Neck (back-left)
- ☐ Neck (back-right)
- ☐ Shoulder (back-left)
- ☐ Upper Back (back-left)
- ☐ Upper Back (back-right)
- ☐ Shoulder (back-right)
- ☐ Bicep (back-left)
- ☐ Middle Back (back-left)
- ☐ Middle Back (back-right)
- ☐ Bicep (back-right)
- ☐ Elbow (back-left)
- ☐ Elbow (back-right)
- ☐ Forearm (back-left)
- ☐ Lower Back (back-left)
- ☐ Lower Back (back-right)
- ☐ Forearm (back-right)
- ☐ Wrist (back-left)
- ☐ Hip (back-left)
- ☐ Buttocks (back-left)
- ☐ Buttocks (back-right)
- ☐ Hip (back-right)
- ☐ Wrist (back-right)
- ☐ Hand (top-left)
- ☐ Upper Leg (back-left)

MIT MAESTRO
REDCap

☐ Hand (top-right)
☐ Knee (back-left)
☐ Knee (back-right)
☐ Lower Leg (back-left)
☐ Lower Leg (back-right)
☐ Ankle (back-left)
☐ Ankle (back-right)
☐ Foot (bottom-left)
☐ Foot (bottom-right)

---

You Selected: CRANIUM (Front - Right)
  Pain Onset ______
  Pain Frequency ______
  Describe Pain Quality ______ ______
  Rate Pain Severity ______
  Does your pain radiate anywhere? ______
If yes, where? ______
  Does anything make your pain better? ______
If yes, what makes your pain better? ______
  Does anything make your pain worse? ______
If yes, what makes your pain worse? ______

---

You Selected: CRANIUM (Back - Left)
  Pain Onset ______
  Pain Frequency ______
  Describe Pain Quality ______ ______
  Rate Pain Severity ______
  Does your pain radiate anywhere? ______
If yes, where? ______
  Does anything make your pain better? ______
If yes, what makes your pain better? ______
  Does anything make your pain worse? ______
If yes, what makes your pain worse? ______

---

You Selected: CRANIUM (Front - Left)
  Pain Onset ______
  Pain Frequency ______
  Describe Pain Quality ______ ______
  Rate Pain Severity ______
  Does your pain radiate anywhere? ______
If yes, where? ______
  Does anything make your pain better? ______
If yes, what makes your pain better? ______
  Does anything make your pain worse? ______
If yes, what makes your pain worse? ______

---

You Selected: CRANIUM (Back - Right)
  Pain Onset ______
  Pain Frequency ______
  Describe Pain Quality ______ ______
  Rate Pain Severity ______
  Does your pain radiate anywhere? ______
If yes, where? ______
  Does anything make your pain better? ______
If yes, what makes your pain better? ______
  Does anything make your pain worse? ______
If yes, what makes your pain worse? ______

---

You Selected: FACE (Front - Right)
  Pain Onset ______
  Pain Frequency ______
  Describe Pain Quality ______ ______
  Rate Pain Severity ______
  Does your pain radiate anywhere? ______
If yes, where? ______
  Does anything make your pain better? ______
If yes, what makes your pain better? ______
  Does anything make your pain worse? ______
If yes, what makes your pain worse? ______

---

You Selected: HEAD (Back - Left)
  Pain Onset ______
  Pain Frequency ______
  Describe Pain Quality ______ ______
  Rate Pain Severity ______
  Does your pain radiate anywhere? ______
If yes, where? ______
  Does anything make your pain better? ______
If yes, what makes your pain better? ______
  Does anything make your pain worse? ______
If yes, what makes your pain worse? ______

---

You Selected: FACE (Front - Left)
  Pain Onset ______
  Pain Frequency ______
  Describe Pain Quality ______ ______
  Rate Pain Severity ______
  Does your pain radiate anywhere? ______
If yes, where? ______
  Does anything make your pain better? ______
If yes, what makes your pain better? ______
  Does anything make your pain worse? ______
If yes, what makes your pain worse? ______

---

You Selected: HEAD (Back - Left)
  Pain Onset ______
  Pain Frequency ______
  Describe Pain Quality ______ ______
  Rate Pain Severity ______
  Does your pain radiate anywhere? ______
If yes, where? ______
  Does anything make your pain better? ______
If yes, what makes your pain better? ______
  Does anything make your pain worse? ______
If yes, what makes your pain worse? ______

---

You Selected: NECK (Front - Right)
  Pain Onset ______
  Pain Frequency ______
  Describe Pain Quality ______ ______
  Rate Pain Severity ______
  Does your pain radiate anywhere? ______
If yes, where? ______
  Does anything make your pain better? ______
If yes, what makes your pain better? ______
  Does anything make your pain worse? ______
If yes, what makes your pain worse? ______

---

You Selected: NECK (Back - Left)
- Pain Onset ______
- Pain Frequency ______
- Describe Pain Quality ______ ______
- Rate Pain Severity ______
- Does your pain radiate anywhere? ______

If yes, where? ______
- Does anything make your pain better? ______

If yes, what makes your pain better? ______
- Does anything make your pain worse? ______

If yes, what makes your pain worse? ______

---

You Selected: NECK (Front - Left)
- Pain Onset ______
- Pain Frequency ______
- Describe Pain Quality ______ ______
- Rate Pain Severity ______
- Does your pain radiate anywhere? ______

If yes, where? ______
- Does anything make your pain better? ______

If yes, what makes your pain better? ______
- Does anything make your pain worse? ______

If yes, what makes your pain worse? ______

---

You Selected: NECK (Back - Right)
- Pain Onset ______
- Pain Frequency ______
- Describe Pain Quality ______ ______
- Rate Pain Severity ______
- Does your pain radiate anywhere? ______

If yes, where? ______
- Does anything make your pain better? ______

If yes, what makes your pain better? ______
- Does anything make your pain worse? ______

If yes, what makes your pain worse? ______

---

You Selected: SHOULDER (Front - Right)
- Pain Onset ______
- Pain Frequency ______
- Describe Pain Quality ______ ______
- Rate Pain Severity ______
- Does your pain radiate anywhere? ______

If yes, where? ______
- Does anything make your pain better? ______

If yes, what makes your pain better? ______
- Does anything make your pain worse? ______

If yes, what makes your pain worse? ______

---

You Selected: SHOULDER (Back - Left)
- Pain Onset ______
- Pain Frequency ______
- Describe Pain Quality ______ ______
- Rate Pain Severity ______
- Does your pain radiate anywhere? ______

If yes, where? ______
- Does anything make your pain better? ______

If yes, what makes your pain better? ______
- Does anything make your pain worse? ______

If yes, what makes your pain worse? ______

---

You Selected: CHEST (Front - Right)
- Pain Onset ______
- Pain Frequency ______
- Describe Pain Quality ______ ______
- Rate Pain Severity ______
- Does your pain radiate anywhere? ______

If yes, where? ______
- Does anything make your pain better? ______If yes, what makes your pain better? ______
- Does anything make your pain worse? ______If yes, what makes your pain worse? ______

---

You Selected: UPPER BACK (Back - Left)
- Pain Onset ______
- Pain Frequency ______
- Describe Pain Quality ______ ______
- Rate Pain Severity ______
- Does your pain radiate anywhere? ______

If yes, where?
- Does anything make your pain better? ______

If yes, what makes your pain better? ______
- Does anything make your pain worse? ______

If yes, what makes your pain worse? ______

---

You Selected: CHEST (Front - Left)
- Pain Onset ______
- Pain Frequency ______
- Describe Pain Quality ______ ______
- Rate Pain Severity ______
- Does your pain radiate anywhere? ______

If yes, where? ______
- Does anything make your pain better? ______

If yes, what makes your pain better? ______
- Does anything make your pain worse? ______

If yes, what makes your pain worse? ______

---

You Selected: UPPER BACK (Back - Right)
- Pain Onset ______
- Pain Frequency ______
- Describe Pain Quality ______ ______
- Rate Pain Severity ______
- Does your pain radiate anywhere? ______

If yes, where? ______
- Does anything make your pain better? ______

If yes, what makes your pain better? ______
- Does anything make your pain worse? ______

If yes, what makes your pain worse? ______

---

You Selected: SHOULDER (Back - Right)
- Pain Onset ______
- Pain Frequency ______
- Describe Pain Quality ______ ______
- Rate Pain Severity ______
- Does your pain radiate anywhere? ______

If yes, where? ______
- Does anything make your pain better? ______

If yes, what makes your pain better? ______
- Does anything make your pain worse? ______

If yes, what makes your pain worse? ______

---

You Selected: SHOULDER (Front - Left)
  Pain Onset ______
  Pain Frequency ______
  Describe Pain Quality ______ ______
  Rate Pain Severity ______
  Does your pain radiate anywhere? ______
If yes, where? ______
  Does anything make your pain better? ______
If yes, what makes your pain better? ______
  Does anything make your pain worse? ______
If yes, what makes your pain worse? ______

---

You Selected: BICEP (Front - Right)
  Pain Onset ______
  Pain Frequency ______
  Describe Pain Quality ______ ______
  Rate Pain Severity ______
  Does your pain radiate anywhere? ______
If yes, where? ______
  Does anything make your pain better? ______
If yes, what makes your pain better? ______
  Does anything make your pain worse? ______
If yes, what makes your pain worse? ______

---

You Selected: BICEP (Back - Left)
  Pain Onset ______
  Pain Frequency ______
  Describe Pain Quality ______ ______
  Rate Pain Severity ______
  Does your pain radiate anywhere? ______
If yes, where? ______
  Does anything make your pain better? ______
If yes, what makes your pain better? ______
  Does anything make your pain worse? ______
If yes, what makes your pain worse? ______

---

You Selected: MIDDLE BACK (Back - Left)
  Pain Onset ______
  Pain Frequency ______
  Describe Pain Quality ______ ______
  Rate Pain Severity ______
  Does your pain radiate anywhere? ______
If yes, where? ______
  Does anything make your pain better? ______
If yes, what makes your pain better? ______
  Does anything make your pain worse? ______
If yes, what makes your pain worse? ______

---

You Selected: MIDDLE BACK (Back - Right)
  Pain Onset ______
  Pain Frequency ______
  Describe Pain Quality ______ ______
  Rate Pain Severity ______
  Does your pain radiate anywhere? ______
If yes, where? ______
  Does anything make your pain better? ______
If yes, what makes your pain better? ______
  Does anything make your pain worse? ______
If yes, what makes your pain worse? ______

---

You Selected: BICEP (Back - Right)<br>
Pain Onset ______<br>
Pain Frequency ______<br>
Describe Pain Quality ______ ______<br>
Rate Pain Severity ______<br>
Does your pain radiate anywhere? ______<br>
If yes, where? ______<br>
Does anything make your pain better? ______<br>
If yes, what makes your pain better? ______<br>
Does anything make your pain worse? ______<br>
If yes, what makes your pain worse? ______

---

You Selected: ELBOW (Back - Left)<br>
Pain Onset ______<br>
Pain Frequency ______<br>
Describe Pain Quality ______ ______<br>
Rate Pain Severity ______<br>
Does your pain radiate anywhere? ______<br>
If yes, where? ______<br>
Does anything make your pain better? ______<br>
If yes, what makes your pain better? ______<br>
Does anything make your pain worse? ______<br>
If yes, what makes your pain worse? ______

---

You Selected: ELBOW (Back - Right)<br>
Pain Onset ______<br>
Pain Frequency ______<br>
Describe Pain Quality ______ ______<br>
Rate Pain Severity ______<br>
Does your pain radiate anywhere? ______<br>
If yes, where? ______<br>
Does anything make your pain better? ______<br>
If yes, what makes your pain better? ______<br>
Does anything make your pain worse? ______<br>
If yes, what makes your pain worse? ______

---

You Selected: FOREARM (Back - Left)<br>
Pain Onset ______<br>
Pain Frequency ______<br>
Describe Pain Quality ______ ______<br>
Rate Pain Severity ______<br>
Does your pain radiate anywhere? ______<br>
If yes, where? ______<br>
Does anything make your pain better? ______<br>
If yes, what makes your pain better? ______<br>
Does anything make your pain worse? ______<br>
If yes, what makes your pain worse? ______

---

You Selected: LOWER BACK (Back - Left)<br>
Pain Onset ______<br>
Pain Frequency ______<br>
Describe Pain Quality ______ ______<br>
Rate Pain Severity ______<br>
Does your pain radiate anywhere? ______<br>
If yes, where? ______<br>
Does anything make your pain better? ______<br>
If yes, what makes your pain better? ______<br>
Does anything make your pain worse? ______<br>
If yes, what makes your pain worse? ______

---

You Selected: LOWER BACK (Back - Right)
Pain Onset ______
Pain Frequency ______
Describe Pain Quality ______ ______
Rate Pain Severity ______
Does your pain radiate anywhere? ______
If yes, where? ______
Does anything make your pain better? ______
If yes, what makes your pain better? ______
Does anything make your pain worse? ______
If yes, what makes your pain worse? ______

---

You Selected: FOREARM (Back - Right)
Pain Onset ______
Pain Frequency ______
Describe Pain Quality ______ ______
Rate Pain Severity ______
Does your pain radiate anywhere? ______
If yes, where? ______
Does anything make your pain better? ______
If yes, what makes your pain better? ______
Does anything make your pain worse? ______
If yes, what makes your pain worse? ______

---

You Selected: BICEP (Front - Left)
Pain Onset ______
Pain Frequency ______
Describe Pain Quality ______ ______
Rate Pain Severity ______
Does your pain radiate anywhere? ______
If yes, where? ______
Does anything make your pain better? ______
If yes, what makes your pain better? ______
Does anything make your pain worse? ______
If yes, what makes your pain worse? ______

---

You Selected: ELBOW (Front - Right)
Pain Onset ______
Pain Frequency ______
Describe Pain Quality ______ ______
Rate Pain Severity ______
Does your pain radiate anywhere? ______
If yes, where? ______
Does anything make your pain better? ______
If yes, what makes your pain better? ______
Does anything make your pain worse? ______
If yes, what makes your pain worse? ______

---

You Selected: ELBOW (Front - Left)
Pain Onset ______
Pain Frequency ______
Describe Pain Quality ______ ______
Rate Pain Severity ______
Does your pain radiate anywhere? ______
If yes, where? ______
Does anything make your pain better? ______
If yes, what makes your pain better? ______
Does anything make your pain worse? ______
If yes, what makes your pain worse? ______

---

You Selected: FOREARM (Front - Right)<br>
Pain Onset ______<br>
Pain Frequency ______<br>
Describe Pain Quality ______ ______<br>
Rate Pain Severity ______<br>
Does your pain radiate anywhere? ______<br>
If yes, where? ______<br>
Does anything make your pain better? ______<br>
If yes, what makes your pain better? ______<br>
Does anything make your pain worse? ______<br>
If yes, what makes your pain worse? ______

---

You Selected: ABDOMEN (Front - Right)<br>
Pain Onset ______<br>
Pain Frequency ______<br>
Describe Pain Quality ______ ______<br>
Rate Pain Severity ______<br>
Does your pain radiate anywhere? ______<br>
If yes, where? ______<br>
Does anything make your pain better? ______<br>
If yes, what makes your pain better? ______<br>
Does anything make your pain worse? ______<br>
If yes, what makes your pain worse? ______

---

You Selected: ABDOMEN (Front - Left)<br>
Pain Onset ______<br>
Pain Frequency ______<br>
Describe Pain Quality ______ ______<br>
Rate Pain Severity ______<br>
Does your pain radiate anywhere? ______<br>
If yes, where? ______<br>
Does anything make your pain better? ______<br>
If yes, what makes your pain better? ______<br>
Does anything make your pain worse? ______<br>
If yes, what makes your pain worse? ______

---

You Selected: FOREARM (Front - Left)<br>
Pain Onset ______<br>
Pain Frequency ______<br>
Describe Pain Quality ______ ______<br>
Rate Pain Severity ______<br>
Does your pain radiate anywhere? ______<br>
If yes, where? ______<br>
Does anything make your pain better? ______<br>
If yes, what makes your pain better? ______<br>
Does anything make your pain worse? ______<br>
If yes, what makes your pain worse? ______

---

You Selected: WRIST (Front - Right)<br>
Pain Onset ______<br>
Pain Frequency ______<br>
Describe Pain Quality ______ ______<br>
Rate Pain Severity ______<br>
Does your pain radiate anywhere? ______<br>
If yes, where? ______<br>
Does anything make your pain better? ______<br>
If yes, what makes your pain better? ______<br>
Does anything make your pain worse? ______<br>
If yes, what makes your pain worse? ______

---

You Selected: HIP (Front - Right)
  Pain Onset ______
  Pain Frequency ______
  Describe Pain Quality ______ ______
  Rate Pain Severity ______
  Does your pain radiate anywhere? ______
If yes, where? ______
  Does anything make your pain better? ______
If yes, what makes your pain better? ______
  Does anything make your pain worse? ______
If yes, what makes your pain worse? ______

---

You Selected: PUBIC (Front - Right)
  Pain Onset ______
  Pain Frequency ______
  Describe Pain Quality ______ ______
  Rate Pain Severity ______
  Does your pain radiate anywhere? ______
If yes, where? ______
  Does anything make your pain better? ______
If yes, what makes your pain better? ______
  Does anything make your pain worse? ______
If yes, what makes your pain worse? ______

---

You Selected: WRIST (Back - Left)
  Pain Onset ______
  Pain Frequency ______
  Describe Pain Quality ______ ______
  Rate Pain Severity ______
  Does your pain radiate anywhere? ______
If yes, where? ______
  Does anything make your pain better? ______
If yes, what makes your pain better? ______
  Does anything make your pain worse? ______
If yes, what makes your pain worse? ______

---

You Selected: HIP (Back - Left)
  Pain Onset ______
  Pain Frequency ______
  Describe Pain Quality ______ ______
  Rate Pain Severity ______
  Does your pain radiate anywhere? ______
If yes, where? ______
  Does anything make your pain better? ______
If yes, what makes your pain better? ______
  Does anything make your pain worse? ______
If yes, what makes your pain worse? ______

---

You Selected: BUTTOCKS (Back - Left)
  Pain Onset ______
  Pain Frequency ______
  Describe Pain Quality ______ ______
  Rate Pain Severity ______
  Does your pain radiate anywhere? ______
If yes, where? ______
  Does anything make your pain better? ______
If yes, what makes your pain better? ______
  Does anything make your pain worse? ______
If yes, what makes your pain worse? ______

---

You Selected: BUTTOCKS (Back - Right)<br>
Pain Onset ______<br>
Pain Frequency ______<br>
Describe Pain Quality ______ ______<br>
Rate Pain Severity ______<br>
Does your pain radiate anywhere? ______<br>
If yes, where? ______<br>
Does anything make your pain better? ______<br>
If yes, what makes your pain better? ______<br>
Does anything make your pain worse? ______<br>
If yes, what makes your pain worse? ______

---

You Selected: HIP (Back - Right)<br>
Pain Onset ______<br>
Pain Frequency ______<br>
Describe Pain Quality ______ ______<br>
Rate Pain Severity ______<br>
Does your pain radiate anywhere? ______<br>
If yes, where? ______<br>
Does anything make your pain better? ______<br>
If yes, what makes your pain better? ______<br>
Does anything make your pain worse? ______<br>
If yes, what makes your pain worse? ______

---

You Selected: WRIST (Back - Right)<br>
Pain Onset ______<br>
Pain Frequency ______<br>
Describe Pain Quality ______ ______<br>
Rate Pain Severity ______<br>
Does your pain radiate anywhere? ______<br>
If yes, where? ______<br>
Does anything make your pain better? ______<br>
If yes, what makes your pain better? ______<br>
Does anything make your pain worse? ______<br>
If yes, what makes your pain worse? ______

---

You Selected: HAND (Top - Left)<br>
Pain Onset ______<br>
Pain Frequency ______<br>
Describe Pain Quality ______ ______<br>
Rate Pain Severity ______<br>
Does your pain radiate anywhere? ______<br>
If yes, where? ______<br>
Does anything make your pain better? ______<br>
If yes, what makes your pain better? ______<br>
Does anything make your pain worse? ______<br>
If yes, what makes your pain worse? ______

---

You Selected: UPPER LEG (Back - Left)<br>
Pain Onset ______<br>
Pain Frequency ______<br>
Describe Pain Quality ______ ______<br>
Rate Pain Severity ______<br>
Does your pain radiate anywhere? ______<br>
If yes, where? ______<br>
Does anything make your pain better? ______<br>
If yes, what makes your pain better? ______<br>
Does anything make your pain worse? ______<br>
If yes, what makes your pain worse? ______

---

You Selected: UPPER LEG (Back - Right)<br>
Pain Onset ______<br>
Pain Frequency ______<br>
Describe Pain Quality ______ ______<br>
Rate Pain Severity ______<br>
Does your pain radiate anywhere? ______<br>
If yes, where? ______<br>
Does anything make your pain better? ______<br>
If yes, what makes your pain better? ______<br>
Does anything make your pain worse? ______<br>
If yes, what makes your pain worse? ______

---

You Selected: HAND (Top - Right)<br>
Pain Onset ______<br>
Pain Frequency ______<br>
Describe Pain Quality ______ ______<br>
Rate Pain Severity ______<br>
Does your pain radiate anywhere? ______<br>
If yes, where? ______<br>
Does anything make your pain better? ______<br>
If yes, what makes your pain better? ______<br>
Does anything make your pain worse? ______<br>
If yes, what makes your pain worse? ______

---

You Selected: PUBIC (Front - Right)<br>
Pain Onset ______<br>
Pain Frequency ______<br>
Describe Pain Quality ______ ______<br>
Rate Pain Severity ______<br>
Does your pain radiate anywhere? ______<br>
If yes, where? ______<br>
Does anything make your pain better? ______<br>
If yes, what makes your pain better? ______<br>
Does anything make your pain worse? ______<br>
If yes, what makes your pain worse? ______

---

You Selected: HIP (Front - Left)<br>
Pain Onset ______<br>
Pain Frequency ______<br>
Describe Pain Quality ______ ______<br>
Rate Pain Severity ______<br>
Does your pain radiate anywhere? ______<br>
If yes, where? ______<br>
Does anything make your pain better? ______<br>
If yes, what makes your pain better? ______<br>
Does anything make your pain worse? ______<br>
If yes, what makes your pain worse? ______

---

You Selected: WRIST (Front - Left)<br>
Pain Onset ______<br>
Pain Frequency ______<br>
Describe Pain Quality ______ ______<br>
Rate Pain Severity ______<br>
Does your pain radiate anywhere? ______<br>
If yes, where? ______<br>
Does anything make your pain better? ______<br>
If yes, what makes your pain better? ______<br>
Does anything make your pain worse? ______<br>
If yes, what makes your pain worse? ______

---

You Selected: HAND (Palm - Right)<br>
Pain Onset ______<br>
Pain Frequency ______<br>
Describe Pain Quality ______ ______<br>
Rate Pain Severity ______<br>
Does your pain radiate anywhere? ______<br>
If yes, where? ______<br>
Does anything make your pain better? ______<br>
If yes, what makes your pain better? ______<br>
Does anything make your pain worse? ______<br>
If yes, what makes your pain worse? ______

---

You Selected: UPPER LEG (Front - Right)<br>
Pain Onset ______<br>
Pain Frequency ______<br>
Describe Pain Quality ______ ______<br>
Rate Pain Severity ______<br>
Does your pain radiate anywhere? ______<br>
If yes, where? ______<br>
Does anything make your pain better? ______<br>
If yes, what makes your pain better? ______<br>
Does anything make your pain worse? ______<br>
If yes, what makes your pain worse? ______

---

You Selected: UPPER LEG (Front - Left)<br>
Pain Onset ______<br>
Pain Frequency ______<br>
Describe Pain Quality ______ ______<br>
Rate Pain Severity ______<br>
Does your pain radiate anywhere? ______<br>
If yes, where? ______<br>
Does anything make your pain better? ______<br>
If yes, what makes your pain better? ______<br>
Does anything make your pain worse? ______<br>
If yes, what makes your pain worse? ______

---

You Selected: HAND (Palm - Left)<br>
Pain Onset ______<br>
Pain Frequency ______<br>
Describe Pain Quality ______ ______<br>
Rate Pain Severity ______<br>
Does your pain radiate anywhere? ______<br>
If yes, where? ______<br>
Does anything make your pain better? ______<br>
If yes, what makes your pain better? ______<br>
Does anything make your pain worse? ______<br>
If yes, what makes your pain worse? ______

---

You Selected: KNEE (Front - Right)<br>
Pain Onset ______<br>
Pain Frequency ______<br>
Describe Pain Quality ______ ______<br>
Rate Pain Severity ______<br>
Does your pain radiate anywhere? ______<br>
If yes, where? ______<br>
Does anything make your pain better? ______<br>
If yes, what makes your pain better? ______<br>
Does anything make your pain worse? ______<br>
If yes, what makes your pain worse? ______

---

You Selected: KNEE (Front - Left)
Pain Onset ______
Pain Frequency ______
Describe Pain Quality ______ ______
Rate Pain Severity ______
Does your pain radiate anywhere? ______
If yes, where? ______
Does anything make your pain better? ______
If yes, what makes your pain better? ______
Does anything make your pain worse? ______
If yes, what makes your pain worse? ______

---

You Selected: LOWER LEG (Front - Right)
Pain Onset ______
Pain Frequency ______
Describe Pain Quality ______ ______
Rate Pain Severity ______
Does your pain radiate anywhere? ______
If yes, where? ______
Does anything make your pain better? ______
If yes, what makes your pain better? ______
Does anything make your pain worse? ______
If yes, what makes your pain worse? ______

---

You Selected: KNEE (Back - Left)
Pain Onset ______
Pain Frequency ______
Describe Pain Quality ______ ______
Rate Pain Severity ______
Does your pain radiate anywhere? ______
If yes, where? ______
Does anything make your pain better? ______
If yes, what makes your pain better? ______
Does anything make your pain worse? ______
If yes, what makes your pain worse? ______

---

You Selected: KNEE (Back - Right)
Pain Onset ______
Pain Frequency ______
Describe Pain Quality ______ ______
Rate Pain Severity ______
Does your pain radiate anywhere? ______
If yes, where? ______
Does anything make your pain better? ______
If yes, what makes your pain better? ______
Does anything make your pain worse? ______
If yes, what makes your pain worse? ______

---

You Selected: LOWER LEG (Back - Left)
Pain Onset ______
Pain Frequency ______
Describe Pain Quality ______ ______
Rate Pain Severity ______
Does your pain radiate anywhere? ______
If yes, where? ______
Does anything make your pain better? ______
If yes, what makes your pain better? ______
Does anything make your pain worse? ______
If yes, what makes your pain worse? ______

---

You Selected: LOWER LEG (Back - Right)<br>
  Pain Onset ______<br>
  Pain Frequency ______<br>
  Describe Pain Quality ______ ______<br>
  Rate Pain Severity ______<br>
  Does your pain radiate anywhere? ______<br>
If yes, where? ______<br>
  Does anything make your pain better? ______<br>
If yes, what makes your pain better? ______<br>
  Does anything make your pain worse? ______<br>
If yes, what makes your pain worse? ______

---

You Selected: ANKLE (Back - Left)<br>
  Pain Onset ______<br>
  Pain Frequency ______<br>
  Describe Pain Quality ______ ______<br>
  Rate Pain Severity ______<br>
  Does your pain radiate anywhere? ______<br>
If yes, where? ______<br>
  Does anything make your pain better? ______<br>
If yes, what makes your pain better? ______<br>
  Does anything make your pain worse? ______<br>
If yes, what makes your pain worse? ______

---

You Selected: ANKLE (Back - Right)<br>
  Pain Onset ______<br>
  Pain Frequency ______<br>
  Describe Pain Quality ______ ______<br>
  Rate Pain Severity ______<br>
  Does your pain radiate anywhere? ______<br>
If yes, where? ______<br>
  Does anything make your pain better? ______<br>
If yes, what makes your pain better? ______<br>
  Does anything make your pain worse? ______<br>
If yes, what makes your pain worse? ______

---

You Selected: FOOT (Bottom - Left)<br>
  Pain Onset ______<br>
  Pain Frequency ______<br>
  Describe Pain Quality ______ ______<br>
  Rate Pain Severity ______<br>
  Does your pain radiate anywhere? ______<br>
If yes, where? ______<br>
  Does anything make your pain better? ______<br>
If yes, what makes your pain better? ______<br>
  Does anything make your pain worse? ______<br>
If yes, what makes your pain worse? ______

---

You Selected: FOOT (Bottom - Right)<br>
  Pain Onset ______<br>
  Pain Frequency ______<br>
  Describe Pain Quality ______ ______<br>
  Rate Pain Severity ______<br>
  Does your pain radiate anywhere? ______<br>
If yes, where? ______<br>
  Does anything make your pain better? ______<br>
If yes, what makes your pain better? ______<br>
  Does anything make your pain worse? ______<br>
If yes, what makes your pain worse? ______

MIT MAESTRO
REDCap®

---

You Selected: LOWER LEG (Front - Left)
  Pain Onset ______
  Pain Frequency ______
  Describe Pain Quality ______
  Rate Pain Severity
  Does your pain radiate anywhere? ______
If yes, where? ______
  Does anything make your pain better? ______
If yes, what makes your pain better? ______
  Does anything make your pain worse? ______
If yes, what makes your pain worse? ______

---

You Selected: ANKLE (Front - Right)
  Pain Onset ______
  Pain Frequency ______
  Describe Pain Quality ______ ______
  Rate Pain Severity ______
  Does your pain radiate anywhere? ______
If yes, where? ______
  Does anything make your pain better? ______
If yes, what makes your pain better? ______
  Does anything make your pain worse? ______
If yes, what makes your pain worse? ______

---

You Selected: ANKLE (Front - Left)
  Pain Onset ______
  Pain Frequency ______
  Describe Pain Quality ______ ______
  Rate Pain Severity ______
  Does your pain radiate anywhere? ______
If yes, where? ______
  Does anything make your pain better? ______
If yes, what makes your pain better? ______
  Does anything make your pain worse? ______
If yes, what makes your pain worse? ______

---

You Selected: FOOT (Top - Right)
  Pain Onset ______
  Pain Frequency ______
  Describe Pain Quality ______ ______
  Rate Pain Severity ______
  Does your pain radiate anywhere? ______
If yes, where? ______
  Does anything make your pain better? ______
If yes, what makes your pain better? ______
  Does anything make your pain worse? ______
If yes, what makes your pain worse? ______

---

You Selected: FOOT (Top - Left)
  Pain Onset ______
  Pain Frequency ______
  Describe Pain Quality ______ ______
  Rate Pain Severity ______
  Does your pain radiate anywhere? ______
If yes, where? ______
  Does anything make your pain better? ______
If yes, what makes your pain better? ______
  Does anything make your pain worse? ______
If yes, what makes your pain worse? ______

#### DEPRESSED MOOD

Please rate the severity of any depressed mood over the past month

○ None
○ Mild
○ Moderate
○ Severe

#### Over the past 2 weeks, how often have you been bothered by any of the following problems?

| | Not at all | Several days | More than one-half of the days | Nearly every day |
|---|---|---|---|---|
| Little interest in doing things | ○ | ○ | ○ | ○ |
| Feeling down, depressed, or hopeless | ○ | ○ | ○ | ○ |

Were your above selections regarding depressed mood unusual compared to your typical baseline?

○ Yes
○ No

Please explain:

#### ANXIOUS MOOD

Please rate the severity of any anxious mood over the past month

○ None
○ Mild
○ Moderate
○ Severe

#### Over the last 2 weeks, how often have you been bothered by the following problems?

| | Not at all | Several days | Over half the days | Nearly every day |
| --- | --- | --- | --- | --- |
| Feeling nervous, anxious or on edge | ○ | ○ | ○ | ○ |
| Not being able to stop or control worrying | ○ | ○ | ○ | ○ |
| Worrying too much about different things | ○ | ○ | ○ | ○ |
| Trouble relaxing | ○ | ○ | ○ | ○ |
| Being so restless it's hard to sit still | ○ | ○ | ○ | ○ |
| Becoming easily annoyed or irritable | ○ | ○ | ○ | ○ |
| Feeling afraid as if something awful might happen | ○ | ○ | ○ | ○ |

---

If you checked off any problems, how difficult have these made it for you to do your work, take care of things at home, or get along with other people?

○ Not Difficult At All
○ Somewhat Difficult
○ Very Difficult
○ Extremely Difficult

---

Were your above selections regarding anxious mood unusual compared to your typical baseline?

○ Yes
○ No

---

Please explain:

#### FATIGUE

Please evaluate your highest level of activity based on the prior 2 weeks:

*Instrument administered: activity-level item adapted from the Energy Index Point Score (EIPS; 11 response options from bedridden to normal; 2-week recall period).*
*See Supplemental Table 1 (Lerner et al., 2008) for instrument details and references.*

---

Please rate the severity of any fatigue over the past month

○ None
○ Mild
○ Moderate
○ Severe

---

Which number describes your global fatigue with 0 = "Worst" and 10 = "Normal"?

| Worst | Normal |
| --- | --- |

*(Place a mark on the scale above)*

---

Which number describes your global fatigue with 0 = "Worst" and 10 = "Normal"?

____________________

*Validated instrument administered: Fatigue Severity Scale (FSS-9; 9 items; 7-point agreement scale from Strongly Disagree to Strongly Agree; 1-week recall period).*
*See Supplemental Table 1 (Krupp et al., 1989) for instrument details and references.*

*[Fatigue Severity Scale, continued: items omitted. See page 66.]*

#### POST EXERTIONAL MALAISE (PEM)

For each symptom below, please select one value for frequency and one value for severity:
Please complete the chart from left to right.

Symptom FREQUENCY:
Throughout the past 6 months, how often have you had this symptom? SEVERITY:
Throughout the past 6 months, how much has this symptom bothered you?
Dead, heavy feeling after starting to exercise ______ ______
Next day soreness or fatigue after non-strenuous, everyday activities ______ ______
Mentally tired after the slightest effort ______ ______
Minimum exercise makes you physically tired ______ ______
Physically drained or sick after mild activity ______ ______

---

For each question below, choose the answer which best describes your PEM symptoms.
*Healthy volunteers do not need to complete this section*

If you were to become exhausted after actively participating in extracurricular activities, sports, or outings with friends, would you recover within an hour or two after the activity ended? ______
Do you experience a worsening of your fatigue/energy related illness after engaging in minimal physical effort? ______
Do you experience a worsening of your fatigue/energy related illness after engaging in mental effort? ______
If you feel worse after activities, how long does this last? ______
If you do not exercise, is it because exercise makes your symptoms worse? ______

---

In this section, please choose and rate your ability to perform 3 activities that are important to you.

Activity Survey #1 Item #1
Please specify the first activity that is important to you: ______
How well can you complete this activity in this moment compared to a "good day?"

______

How well can you complete this activity in this moment compared to before you became ill?

______

What time, effort, and resources does it take to do this activity at the level you rated?

______

Activity Survey #1 Item #2
Please specify the second activity that is important to you: ______
How well can you complete this activity in this moment compared to a "good day?"

______

How well can you complete this activity in this moment compared to before you became ill?

______

What time, effort, and resources does it take to do this activity at the level you rated?

______

Activity Survey #1 Item #3
Please specify the third activity that is important to you:

______

How well can you complete this activity in this moment compared to before you became ill?

______

What time, effort, and resources does it take to do this activity at the level you rated?

______

---

______________________________
(Score 0 to 100, lower is more disabled)

---

______________________________
(Score 0 to 100, lower is more disabled)

---

| Completely unable to perform at all | Can perform at the same level as before I became ill |
| --- | --- |

*(Place a mark on the scale above)*

---

| No time, effort, and resources at all | All of my time, effort, and resources |
| --- | --- |

*(Place a mark on the scale above)*

#### BREATHLESSNESS

Please choose one answer below to describe your degree of breathlessness related to activities:

- ○ Not troubled by breathlessness except on strenuous exercise
- ○ Short of breath when hurrying on the level or walking up a slight hill
- ○ Walks slower than most people on the level,, stops after a mile or so, or stops after 15 minutes walking at own pace
- ○ Stops for breath after walking about 100 yards or after a few minutes on level ground
- ○ Too breathless to leave the house, or breathless when undressing

---

______________________________

#### COGNITIVE FUNCTION

*Validated Instrument Administered: PROMIS® Item Bank v2.0 – Cognitive Function – Short Form 8a (8 items; 5-point frequency scale from Never to Very Often, 7-day recall period).*
*See Supplemental Table 1 (Lai et al., 2014; Henneghan et al., 2023) for instrument details and references.*

---

BRAIN INJURY VISION SYMPTOM SURVEY (BIVSS) CHECKLIST

Please rate each behavior. How often does each behavior occur?

#### EYESIGHT CLARITY

| | Never | Seldom | Occasionally | Frequently | Always |
|---|---|---|---|---|---|
| Distance vision blurred and not clear -- even with lenses | ○ | ○ | ○ | ○ | ○ |
| Near vision blurred and not clear -- even with lenses | ○ | ○ | ○ | ○ | ○ |
| Clarity of vision changes or fluctuates during the day | ○ | ○ | ○ | ○ | ○ |
| Poor night vision / can't see well to drive at night | ○ | ○ | ○ | ○ | ○ |

#### VISUAL COMFORT

| | Never | Seldom | Occasionally | Frequently | Always |
|---|---|---|---|---|---|
| Eye discomfort / sore eyes / eyestrain | ○ | ○ | ○ | ○ | ○ |
| Headaches or dizziness after using eyes | ○ | ○ | ○ | ○ | ○ |
| Eye fatigue / very tired after using eyes all day | ○ | ○ | ○ | ○ | ○ |
| Feel "pulling" around the eyes | ○ | ○ | ○ | ○ | ○ |

#### DOUBLING

| | Never | Seldom | Occasionally | Frequently | Always |
|---|---|---|---|---|---|
| Double vision -- especially when tired | ○ | ○ | ○ | ○ | ○ |
| Have to close or cover one eye to see clearly | ○ | ○ | ○ | ○ | ○ |
| Print moves in and out of focus when reading | ○ | ○ | ○ | ○ | ○ |

#### LIGHT SENSITIVITY

| | Never | Seldom | Occasionally | Frequently | Always |
|---|---|---|---|---|---|
| Normal indoor lighting is uncomfortable - too much glare | ○ | ○ | ○ | ○ | ○ |
| Outdoor light too bright - have to use sunglasses | ○ | ○ | ○ | ○ | ○ |
| Indoors fluorescent lighting is bothersome or annoying | ○ | ○ | ○ | ○ | ○ |

#### DRY EYES

| | Never | Seldom | Occasionally | Frequently | Always |
|---|---|---|---|---|---|
| Eyes feel "dry" and sting | ○ | ○ | ○ | ○ | ○ |
| "Stare" into space without blinking | ○ | ○ | ○ | ○ | ○ |

| | | | | | |
|---|---|---|---|---|---|
| Have to rub the eyes a lot | ○ | ○ | ○ | ○ | ○ |

#### DEPTH PERCEPTION

| | Never | Seldom | Occasionally | Frequently | Always |
|---|---|---|---|---|---|
| Clumsiness / misjudge where objects really are | ○ | ○ | ○ | ○ | ○ |
| Lack of confidence walking / missing steps / stumbling | ○ | ○ | ○ | ○ | ○ |
| Poor handwriting (spacing, size, legibility) | ○ | ○ | ○ | ○ | ○ |

#### PERIPHERAL VISION

| | Never | Seldom | Occasionally | Frequently | Always |
|---|---|---|---|---|---|
| Side vision distorted / objects move or change position | ○ | ○ | ○ | ○ | ○ |
| What looks straight ahead--isn't always straight ahead | ○ | ○ | ○ | ○ | ○ |
| Avoid crowds / can't tolerate "visually-busy" places | ○ | ○ | ○ | ○ | ○ |

#### READING

| | Never | Seldom | Occasionally | Frequently | Always |
|---|---|---|---|---|---|
| Short attention span / easily distracted when reading | ○ | ○ | ○ | ○ | ○ |
| Difficulty / slowness with reading and writing | ○ | ○ | ○ | ○ | ○ |
| Poor reading comprehension / can't remember what was read | ○ | ○ | ○ | ○ | ○ |
| Confusion of words / skip words during reading | ○ | ○ | ○ | ○ | ○ |
| Lose place / have to use finger not to lose place when reading | ○ | ○ | ○ | ○ | ○ |

#### REVIEW OF SYMPTOMS

In addition to symptoms you described above, please check any additional symptoms you are CURRENTLY experiencing or have experienced in the last 2-4 weeks.
Symptoms are grouped by organ system or theme and listed alphabetically.

---

General Symptoms:

☐ Chills
☐ Exercise Intolerance
☐ Fatigue/Malaise/Lethargy
☐ Fever
☐ Generalized Pain
☐ New Lumps, Bumps, or Mass
☐ Night Sweats
☐ Swollen Glands/ Lymph Nodes
☐ Temperature Intolerance (Cold)
☐ Temperature Intolerance (Heat)
☐ Weight Loss
☐ Weight Gain
☐ NONE

---

Neurologic Symptoms:

☐ Brain Fog and/or Cognitive Changes
☐ Dizziness
☐ Fainting/Sudden Loss of Consciousness
☐ Feeling that head is too heavy for neck to support or like a "bobble head"
☐ Frequent Falling
☐ Headache
☐ Intense head pressure, feeling like "eyes are being pushed out of the skull"
☐ Memory Loss or Changes
☐ Numbness or Weakness
☐ Pins and Needles (Paresthesias)
☐ Poor Balance/ Feeling Unsteady
☐ Seizures
☐ Sensory Changes (increased/decreased sensitivity) in Hearing
☐ Sensory Changes (increased/decreased sensitivity) in Smell
☐ Sensory Changes (increased/decreased sensitivity) in Taste
☐ Sensory Changes (increased/decreased sensitivity) in Touch
☐ Tremor
☐ Trouble or Difficulty Speaking
☐ Trouble or Difficulty Walking
☐ Trouble Gripping
☐ NONE

---

For your headache, where specifically do you feel the pain?

☐ Base of Skull/Neck
☐ Behind Ear(s)
☐ Front of Head/Behind Eye(s)
☐ Temples
☐ Top of Head
☐ Other, please list ______

---

Is your headache worse or more severe when:

○ Head is Lower Than Body (Like Bending Over)
○ Lying Down/ Recumbent
○ Sitting
○ Standing Up/ Upright
○ Headache Severity Does Not Change With Position

---

Is your dizziness worse or more severe when:

- ☐ Head is Lower Than Body (Like Bending Over)
- ☐ Lying Down/ Recumbent
- ☐ Sitting
- ☐ Standing Up/ Upright
- ☐ Dizziness Severity Does Not Change With Position

---

Psychiatric Symptoms:

- ☐ Change in Work or School Performance
- ☐ Hallucinations (Visual or Auditory)
- ☐ Hypervigilance
- ☐ Lack of Interest in Activities You Previously Enjoyed
- ☐ Mania
- ☐ Mood Swings
- ☐ Paranoia
- ☐ NONE

---

Eye Symptoms:

- ☐ Abnormal Eye Movements
- ☐ Bleeding From the Eye
- ☐ Difficulty changing focus far to near or near to far
- ☐ Excessive Tearing
- ☐ Eye Discharge/ Crusting
- ☐ Eye Itching
- ☐ Eye Pain
- ☐ Eye Pressure
- ☐ Eye Redness
- ☐ Floaters
- ☐ Uneven Pupils
- ☐ Vision Change or Loss
- ☐ NONE

Ears, Nose, Throat (ENT) Symptoms:

- ☐ Bleeding or Discharge from the Ear(s)
- ☐ Diffiiculty differentiating sounds/ Sound mixes together
- ☐ Difficulty Speaking
- ☐ Difficulty Swallowing
- ☐ Ear Itching or Rash
- ☐ Ear Pain or Pressure
- ☐ Ear Ringing (Tinnitus)
- ☐ Gum Bleeding
- ☐ Loss of Smell or Taste
- ☐ Mouth Sores or Ulcers
- ☐ Mouth/Throat Itching
- ☐ Nasal Pain
- ☐ Nose Bleed (Epistaxis)
- ☐ Nose Itching
- ☐ Nose Running (Rhinitis)
- ☐ Numbness of Tongue
- ☐ Redness of Mouth/Tongue
- ☐ Redness of Nose
- ☐ Redness of Throat
- ☐ Pain in Mouth/Tooth/Teeth
- ☐ Pain or Clicking of Jaw with Chewing
- ☐ Sinus Pain/ Pressure/ Congestion
- ☐ Sore Throat
- ☐ NONE

| | None | Very Mild | Mild | Moderate | Severe |
| --- | --- | --- | --- | --- | --- |
| How much redness or inflammation of the gums do you have? | ○ | ○ | ○ | ○ | ○ |
| How much bleeding from the gums do you have with routine dental care or tooth brushing and flossing? | ○ | ○ | ○ | ○ | ○ |

Respiratory/ Lungs & Airway Symptoms:

- ☐ Cough (Dry)
- ☐ Coughing up Blood (Hemoptysis)
- ☐ Coughing up Mucous or Sputum
- ☐ Difficulty Breathing
- ☐ Lung Pain
- ☐ Pain with Breathing
- ☐ Wheezing
- ☐ NONE

---

Cardiovascular/ Heart & Circulation Symptoms:

- ☐ Cold Hands and Feet/ Poor Circulation
- ☐ Chest Pain
- ☐ Chest Pressure
- ☐ Easy Bruising
- ☐ Prolonged Bleeding Time
- ☐ Pounding/Fluttering heartbeat
- ☐ Rapid Heartbeat (Tachycardia)
- ☐ Slow Heartbeat (Bradycardia)
- ☐ Swelling or Edema
- ☐ NONE

---

Breast/Chest Symptoms:

- ☐ Breast or Nipple Tenderness/ Sensitivity
- ☐ Breast or Nipple Pain
- ☐ Breast or Nipple Itching
- ☐ Currently Lactating
- ☐ Nipple Discharge
- ☐ Redness of Breast(s) or Nipple
- ☐ Swelling of Breast(s) or Nipple
- ☐ NONE

---

Gastrointestinal/Abdominal Symptoms:

- ☐ Abdominal Bloating and Gas
- ☐ Abdominal Cramping
- ☐ Abdominal Pain
- ☐ Acid Reflux/Heartburn
- ☐ Blood in Bowel Movements
- ☐ Constipation
- ☐ Dark, Black, Tarry Bowel Movements
- ☐ Decreased Appetite or Loss of Appetite
- ☐ Diarrhea
- ☐ Dizziness or Brain Fog After Eating
- ☐ Dry Heaving
- ☐ Feeling More Full After Eating Than Before
- ☐ Foul Odor with Bowel Movements
- ☐ Increased Appetite
- ☐ Incomplete Digestion (Food in Bowel Movement)
- ☐ Indigestion
- ☐ Nausea
- ☐ New Food Sensitivities or Intolerance
- ☐ Pain with Bowel Movements
- ☐ Sensitivity or Intolerance to Alcohol
- ☐ Sensitivity or Intolerance to Caffeine
- ☐ Sensitivity or Intolerance to Sugar or Sweets
- ☐ Slow Digestion
- ☐ Vomiting
- ☐ Vomiting Blood
- ☐ NONE

---

Do you only tolerate a limited number of foods?

- ○ Yes
- ○ No

---

Urinary Symptoms:

☐ Blood in Urine
☐ Burning with Urination
☐ Cloudy Urine
☐ Difficulty With Starting Urine Stream
☐ Difficulty Emptying Bladder
☐ Frequent Urination (the need to urinate more often than what's normal for you)
☐ Foul Odor With Urination
☐ Pain With Urination
☐ Pain in Bladder
☐ Urine Leaking or Dribbling of Urine
☐ Urine Leaking with stress (I.e. cough, sneeze, jumping)
☐ Urinary Urgency (feels like you cannot make it to the bathroom in time)
☐ NONE

---

Genitourinary/Reproductive System Symptoms:

☐ Abnormal Uterine Bleeding
☐ Erectile Dysfunction
☐ Enlarged Ovary
☐ Enlarged Uterus
☐ Irregular Bleeding
☐ Loss of Libido or Sexual Arousal
☐ Orgasmic Dysfunction/ Lack of Orgasm
☐ Pain in Ovary
☐ Penile/Scrotal Bleeding
☐ Penile/Scrotal Discharge
☐ Penile/Scrotal Itching
☐ Penile/Scrotal Lesion or Lump
☐ Penile/Scrotal Odor
☐ Penile/Scrotal Pain or Tenderness
☐ Penile/Scrotal Redness or Rash
☐ Vaginal/Vulvar Bleeding
☐ Vaginal/Vulvar Discharge
☐ Vaginal/Vulvar Dryness
☐ Vaginal/Vulvar Itching
☐ Vaginal/Vulvar Lesion or Lump
☐ Vaginal/Vulvar Odor
☐ Vaginal/Vulvar Pain or Tenderness
☐ Vaginal/Vulvar Redness or Rash
☐ Uterine Cramping
☐ Uterine Pain
☐ NONE

---

Musculoskeletal Symptoms: (please specify joint/muscle, i.e. neck/spine, jaw, shoulder, elbow, wrist, hip, knee, ankle, etc.)

- ☐ A Need to Click Joints Back Into Place/ Subluxations
- ☐ Bone Pain
- ☐ "Coat Hanger Pain" - pain and tension that goes across your shoulders AND neck (often worse upright, better laying down)
- ☐ Clicking of Joint(s)
- ☐ Decreased Joint Range of Motion
- ☐ Decreased Joint Strength and Stability
- ☐ Hypermobility
- ☐ Joint Pain
- ☐ Joint Stiffness
- ☐ Joint Swelling
- ☐ Muscle Cramping
- ☐ Muscle Pain
- ☐ Muscle Spasms
- ☐ Muscle Stiffness
- ☐ Muscle Weakness
- ☐ Requires Use of Mobility Aid (i.e. Cane/ Walking Stick, Walker/ Rollator, Crutch, Wheelchair, etc.)
- ☐ Sensation of pulling/tension in spine that sometimes can radiate to neck and legs
- ☐ NONE

---

Please list joint/muscle impacted and side:

---

Dermatologic Symptoms:

- ☐ Acne
- ☐ Dark Spots (Hyperpigmentation)
- ☐ Excessive Dryness, Flaking, and/or Cracking
- ☐ Excessive Sweating
- ☐ Flushing
- ☐ Hair Changes or Loss
- ☐ Inability to Sweat or Reduced Sweating
- ☐ Itching
- ☐ Lesion or Wound
- ☐ Light Spots (Hypopigmentation)
- ☐ Nail Changes or Loss
- ☐ Poor Wound Healing
- ☐ Reduced Sweating
- ☐ Redness or Rash
- ☐ Scarring
- ☐ NONE

---

Please list any other symptoms you are currently experiencing that you would like to share:
