## Supplemental Document 2 for "MIT MAESTRO Study Protocol and Biobank Development: A High-Dimensional, Multimodal Observational Study of Long COVID and Lyme Disease with Cross-Sectional and Longitudinal Assessments"

### Biobanking Supplemental Document 2. MITM MAESTRO Biobanking protocol

##### = Sample tube code found in inventory software

#### ***Daily Preparation***

##### PPE

1. Pull hair back (if you have long hair)
2. Wear close-toed shoes & clothing that cover your full lower body
3. Put on a pair of nitrile gloves (do not use latex gloves as ethanol will ruin the barrier)
4. Put on lab coat
5. Double glove when working with Bb. Double glove by putting on a second pair of nitrile gloves (do not use latex gloves as ethanol will ruin the barrier).
6. Change gloves frequently throughout biobanking (as ethanol & PreEmpt will eventually deteriorate the barrier)

##### BSC

1. Turn on blower and fluorescent light
2. Lift glass sash to upper line
3. Turn on vacuum pump
4. Thoroughly spray down with Pre-Empt & let sit for 10 min
5. Thoroughly wipe down with alcohol wipe
7. Thoroughly spray down with 70% ethanol
8. Close glass sash to lower line
9. Turn on UV light. Let sit for >10 min, up to 1 hour. (Do not lift sash while UV is on)
    a. Can begin “**Labels**” part of protocol during this step
10. Turn off UV light & turn on fluorescent light
11. Lift glass sash to upper line
12. Fill ⅕ of bucket with bleach
13. Spray bucket into BSC for biohazard waste COVERED
14. Thoroughly spray down each individual item brought into BSC with 70% ethanol (Bring in items dripping with 70% ethanol. Do not dry off with paper towel)
15. Collect a bucket of normal ice and keep it near the BSC

##### Labels - Register with Inventory Software & Print (while waiting for BSC step #9)

1. Start up Biobanking Laptop
2. Log onto inventory software with personal login info
    a. Make sure to use your own login info as the software will track individual use of the system
    b. If another person is logged in - log them out & log back in with your own info
3. Open “MITM Codes & Labels” excel file
4. For each participant coming that day, add the date, participant ID number, & cohort ID into the “Biobanking Tubes 1” sheet on the excel file

5. Open the eLab Next inventory software & login using your <u>personal</u> login info
6. In the inventory software, under the “Inventory” section’s “Sample List”, select “Import Samples”
7. Enter the total number of biobanking tube lines on excel file under “Number of samples to import”
8. Select “Browse” under the “Location start position”, navigate to the location “Tal Research Group - MAESTRO Tubes - Biobanking Tubes”, and select “Store in Biobanking Tubes”
9. Select “MAESTRO” under “Sample type to import” and select “Start Import”
10. On the excel sheet, under “Biobanking Labels” select and copy the entire “Copy the following labels:” box of cells
11. On the inventory software, click into the first well (line #1, name) and paste what you copied from step #10
12. Double check that all of the lines from the excel transferred over to the inventory system
13. Select “Import”
14. Repeat steps #3-13 for each participant that day
15. Make sure that the Zebra printer is turned on and then connect the Zebra printer HDMI cord to the printer and the biobanking laptop
16. Under “Tal Research Group - MAESTRO Tubes - Biobanking Tubes”, check all of the boxes on the left of the sample lines
17. Select “Simple Actions” and then “Print Label”
18. Under “Label” select “MAESTRO”
19. Select “Print”
20. Double check that the labels are to be printed using the Zebra printer and then select “Ok”
21. The biobanking labels for all of the participants that day should then print

#### Open REDCap

1. Start up Biobanking Laptop & Biobanking Tablet if haven’t already
2. Log onto REDCap with <u>your</u> login info on both devices

#### Materials to spray into BSC (once prepped):

(all numbers are per 1 participant)

1. 50 mL falcon tubes: 3
2. 15 mL falcon tubes: 4
3. PCR tubes: 4
4. Eppendorf tubes: ~73
5. Cryovials: 6
6. Microscope slides: 3
7. DNA LoBind tubes: 1 (+ possibly 1 Protein LoBind if sweat reserves)
8. ~4 25 mL serological pipette tipsl
9. ~3 10 mL serological pipette tips
10. 2 aspirating pipette tips

11. Sterile PBS (4C fridge)
12. Bambanker (4C fridge)
13. PROT1 stabilizer (cabinet)
14. DNA/RNA shield stabilizer (cabinet)
15. All 3 pipettes (p1000, p200, p20)
16. Serological pipette aid
17. Bleach bucket (spray in COVERED - it is important that ethanol does not come into contact with the bleach)

#### Labeling

1. This can be done during “prep” before samples are collected, or it can be done as you go through the protocol, labeling tubes as you go
    a. All tubes should remain CLOSED when labeling or when they are not being actively filled to minimize risk of contamination
    b. Try to group tubes together in the eppendorf tube racks in a way that will make them easy to identify when biobanking
2. (**#0101**) is a 15 mL falcon tube
3. Label 2 microscope slides (**#0105S01**) and (**#0105S02**), putting the sticker at the frosted end of the slide
4. Label 3 eppendorf tubes (**#0105E01 - E03**)
5. Label 1 eppendorf tube (**#0105A01**)
6. Label 2 eppendorf tubes (**#0106E01 - E02**)
7. Label 2 PCR tubes (**#0101T01-#0101T02**)
    a. Put the sticker sideways with the “left” side of the label towards the top of the tube and wrap the sticker around the tube
    b. This will leave a bit of the sticker hanging off the bottom of the tube, stick the sticky sides of the sticker together to create a flap
    c. The QR code won’t be perfectly visible anymore (that’s ok), but this “flap” will prevent the PCR tube from getting stuck in the eppendorf tube rack
8. Label 15 eppendorf tubes (**#0101E01-#0101E15**)
    a. Save labels (**#0101E16-#0101ER3**) off to the side as many of these tubes will not be filled
    b. Label additional tubes as needed while biobanking, but doing it this way minimizes tube waste
9. Label 9 eppendorf tubes (**#0102E01&#0103E01-#0103ER2**)
10. (**#0201**) is a 15 mL falcon tube
11. (**#0204**) is a 50 mL falcon tube
12. Label 2 PCR tubes (**#0201T01-#0201T02**)
13. Label 14 eppendorf tubes (**#0201E01-#0201ER3**)
14. Label 2 cryovials (**#0204C01-#0204C02**)
15. Label 4 cryovials (**#1707C01-#1707C02**&**#1705C03-#1705C04**)
16. Label 10 eppendorf tubes (**#1701E01-#1701ER2**)
17. Label 1 DNA LoBind tube (**#1500D01**)
    a. Set aside the label for the PROTEIN LoBind tube (**#1500LR1**)

   b. Label this tube (note the difference between the tube types) as you biobank only if there are sweat reserves (to minimize waste)

18. Label 1 50 mL falcon tube (**#1200F01**)
    a. Set aside the labels for (**#1200F02**) and (**#1200FR1**) which are both 15 mL falcon tubes and label as you biobank to minimize tube waste in the event there is not enough sample to fill all tubes
19. Label 1 50 mL falcon tube with an ethanol resistant marker by hand “Pooled EDTA” and the participant identifier

#### ***Day 0 - Biobanking Workflow (5 spins total)***

*****Once you’ve began centrifuging, keep all #01, #02, & #17 products on ice throughout the biobanking procedure, during any down time*****

*****Do not let any centrifuged tubes sit for over 5-10 min before moving on to the next step. If they’ve sat for >5-10 min or look like they’re losing their layer separation, then re-centrifuge the tubes*****

1. Bank dry & +media vaginal swabs (**#08** & **#09**), Salivette collection tube (**#11**), throat swab (**#07**), and rectal swab (**#18**) in -80°C and update their locations in the inventory software
   a. Be sure to check which swabs were collected and which were not *before* updating their location in the inventory system as not all participants will consent to all of the swab collections
   b. Store in shelf 3 in the MAESTRO -80 in the inventory system
2. Store Orasure collection tube (**#10**), urine collection cup (**#12**) and (**#15**) in 4°C fridge and update their locations in the inventory software (Orasure collection tubes can be kept at 4°C for up to 2 weeks)
   a. *IF* you feel confident you will be able to complete the sweat and urine biobanking during spins 1 or 2, the (**#12**) and (**#15**) samples can stay in the travel cooler with ice packs for now, and do not need to be updated in the inventory system
3. Leave PAXgene DNA (**#05**) & RNA (**#06**) tubes to sit at room temperature for a minimum of 2 hours (up to 8 hours)
4. Gently invert CPT-Citrate collection tube (**#02**) 8-10 times to remix & centrifuge at 1500 RCF (g) x 20 min at room temperature ideally within 30 min of collection **(Spin 1)**
5. Gently invert both (**#01**) tubes 7-10 times and then pour into a 50 mL falcon tube and write “pooled EDTA” and the participant # on it
6. Aliquot EDTA whole blood
   a. 500 uL into 1 Eppendorf tube (**#0105E01**)
   b. 1 mL into 2 Eppendorf tubes (**#0105E02 - E03**)
   c. Store in self 4 > MITM actively filling boxes > 0105 box

7. Put 300 uL of whole blood from the pooled EDTA blood tube in eppendorf (**#0105A01**)
8. Bring the (**#0105A01**) tube, the p1000 pipette, blood smears (**#0105S01**) and (**#0105S02**) and the spreader slide out of the BSC and to the chemical hood
9. Aliquot whole blood and perform blood smear from EDTA collection tube (**#01**)
    a. Perform blood smear
        i. Place a small drop (5 ul) of blood on each pre-cleaned, labeled slide, near its end with label
        ii. Bring another slide at a 30-45° angle up to the drop, allowing the drop to spread along the contact line of the 2 slides
        iii. Quickly push **(do not pull)** the upper (spreader) slide toward the unfrosted end of the lower slide
            1. If you are having difficulty with this technique, position the slides so that the label is on the side of your dominant hand and place the drop of blood at the same end as the sticker (just above the edge of the sticker)
            2. With your dominant hand, take the spreader slide and place it on the slide you are performing the smear on with the drop of blood *behind* the spreader slide - gently pull the spreader slide backwards towards the end with the drop of blood and the sticker until the blood meets the edge of the spreader slide
            3. The drop of blood should spread along the edge of the spreader slide and form a line
            4. With the spreader slide still in contact with the smear slide and blood, *push* the spreader slide away from the sticker and towards your non-dominant hand, and use your wrist to slightly flick upwards at the end of the smear slide to create a feathered edge
        iv. Make sure that the smears have a good feathered edge. This is achieved by using the correct amount of blood and spreading technique
        v. Allow the thin smears to dry in the BSC, and position the spreader slide in a way that the blood at the end does not come into contact with anything else in the BSC
    b. Fix one of the smears (**#0105S01**) by dipping it 6 times slowly in absolute methanol in the chemical hood
        i. Cover the methanol container with a piece of parafilm when you are done
        ii. Leave slide to dry in chemical hood
    c. Perform TruDiagnostic test
        i. Open the TruDiagnostic kit. Throw away the finger stick kit in biohazard sharps container

      ii. Unfold the TruDiagnostic card in the chemical hood and lay it flat on top of 3 layers of folded paper towels (the blood will bleed through quite a bit, but this is ok)
      iii. Label the paper towel the TruDiagnostic card is sitting on with the participant number
      iv. Write down the barcode number (located on the biohazard bag) for this TruDiagnostic kit on the biobanking notes document **THIS IS VERY IMPORTANT!**
      v. In the chemical hood, pipette 300 uL of whole blood from (**#0105A01**). Aiming for the center of the spot, slowly dispense blood onto the spot card. The blood will spread out over the course of ~1 minute. 5-6 drops are usually sufficient to fill the spot
         1. Eject the pipette tip into the now empty (**#0105A01**) eppendorf tube
         2. You may need to tilt the blood spot card *while it is still wet* to get the blood to spread to the edges of the circle (this is crucial!)
      vi. Excess blood and the pipette tip may be discarded into biohazard
      vii. Allow the blood spot to dry overnight (see day 1 biobanking for mailing instructions)
      viii. Store blood smears (**#0105S01**) & (**#0105S02**) at room temperature in the MAESTRO blood smear slide box and update their locations in the inventory system. (Biobanking bench, drawer set 4, drawer 1 in appropriately labeled box)
      ix. Dispose of slide used for performing the smear into the biohazard sharps container
10. Spray the p1000 pipette back into the BSC (allow it to dry, you do not want ethanol dripping down into the pipette tips)
11. Aliquot 420 uL of PROT1 stabilizer into 2 cryovials (**#1707C01-C02**)
12. Gently invert Heparin collection tube (**#17**) several times to mix well
13. Transfer 300 uL of whole blood from (**#17**) to each cryovial (**#1707C01-C02**) and pipette each up and down 5x to mix well
14. Transfer 500 uL of whole blood from (**#17**) to 2 additional cryovials (**#1705C03-C04**)
15. Let (**#1707C01-C02**) incubate at room temp for 10 min
    a. Once (**#1707C01-C02**) have incubated for 10 min, immediately place all 4x cryovials on dry ice (**#1707C01-C02 and #1705C03-C04**)
    b. Store in self 4 > MITM actively filling boxes > 1707 box
16. Recap Heparin collection tube (**#17**)
17.
    a. **If still waiting on centrifuge do sweat banking now**

18. Centrifuge Heparin collection tube (**#17**) at 650 rcf x 10 minutes at RT with brake on (brake = 9) (**Spin 2**) **(good idea to remove urine from fridge now for biobanking if you think there will be time to do so during spin 3)**
19. During spin, prep for each CPT-EDTA combination:
    a. 50 mL falcon tube with 20 mL PBS for ‘CPT-Citrate PBMC’ (**#0204**)
20. For the CPT-Citrate collection tube - Separate CPT plasma (upper ⅔) and PBMC (lower ⅓) layers
    i. Move plasma layer to 15 mL ‘CPT-Citrate plasma (**#0201**)’ tube **(leave ~¼ inch plasma left as buffer for PBMC layer)**
    ii. Move PBMC layer to 50 mL ‘CPT-Citrate PBMC (**#0204**)’ tube
        - Be sure this tube has 20 mL of sterile PBS in it before adding PBMCs (see step 5)
    iii. Wash CPT tube & gel with 1 mL PBS & move to ‘CPT-Citrate PBMC (**#0204**)’ tube
    iv. Top up volume of ‘CPT-Citrate PBMC (**#0204**)’ tube to 50 mL with PBS (use a serological pipette) and gently invert tube 5 times to mix cells.
    v. Dispose of tube 02 in bleach waste
21. Transfer all 4x cryovials to -80C for storage (**#1707C01-C02** and **#1705C03-C04**) (shelf 4 in metal box rack)

22. Centrifuge ‘CPT PBMC (**#0204**)’ and the pooled EDTA collection tube (**#01**) at 300 RCF (g) x 15 minutes (**Spin 3**)
23. Aliquot plasma fraction of Heparin collection tube (**#17**)
    i. 1000 uL into 2 eppendorf tubes (**#1701E01 - E02**)
    ii. 200 uL into 2 eppendorf tubes (**#1701E03 - E04**)
    iii. 100 uL into 4 eppendorf tubes (**#1701E05 - E08**)
    iv. Remaining volume into 2 “Reserve” eppendorf tubes (**#1701ER1 - ER2**)
    v. Store in self 4 > MITM actively filling boxes > 1701 box
24. Toss the rest of the Heparin tube (#17)
    a. **Do urine biobanking now if still waiting on spin to finish**

25. Promptly after spin 3 is complete: Aspirate supernatant from ‘CPT PBMC’ (**#0204**) tube using aspirating pipette tip on opposite side of point of pellet. Do not bring the end of the aspirating pipette tip beyond where the tube begins to slope. Then, **loosen** pellet by gentle flicking. You can also *gently* drag the tube across the grate of the BSC to achieve this. Make sure pipette aid is on low speed & *GENTLY* resuspend each pellet in 10 mL PBS with a large (25 mL) serological pipette tip. Gently is KEY here to ensure cell viability. Gently mix cells by inverting the tube 5 times.

26. Centrifuge ‘CPT PBMC’ (**#0204**) tube at 300 RCF (g) x 10 min to reform pellet **(Spin 4)**

27. For each pooled EDTA collection tube - Making sure not to disturb the buffy layer above the pellet, move plasma from “pooled EDTA” 50 mL tube into ‘EDTA Plasma’ (**#0101**) tube
28. Aliquot EDTA Pre-Hard Spin Plasma from tube (**#0101**) to tubes (**#0106E01 - E02**)
    a. 100 uL into 2 Eppendorf tubes (**#0106E01 - E02**)
    b. Store in self 4 > MITM actively filling boxes > 0106 box
    c. ** you can complete **step 31** (aliquot EDTA pellet to 0102 and 0103) at any point after tubes (**#0106E01 - E02**) are filled, you will likely have time waiting for spins to complete and this can be done as long as all other sweat/urine/other completed samples are *complete and put away* **
29. Centrifuge the rest of the ‘EDTA plasma’ (**#0101**) and ‘CPT plasma’ (**#0201**) tubes at 1500 RCF (g) x 10 min **(Spin 5)**
30. Promptly aspirate as much supernatant as you can without disturbing the cell pellet from ‘CPT PBMC’ (**#0204**) tube **quickly** after spin 4 is complete, gently flick or drag tube along grate to loosen the pellet, and *GENTLY* resuspend in 1 mL of Bambanker to reduce viable cell death.
31. For ‘CPT PBMC’ tube - Aliquot PBMC + Bambanker solution from ‘CPT PBMC’ tube to parent aliquots

    **‘CPT-Citrate PBMC’ (0204) aliquots**
        i. 500 µL into 2 cryovials ($4x10^6$ cells/vial) (**#0204C01 - #0204C02**)
        ii. 500 uL into each cryovial
    **b.** ****DO NOT STORE CRYOVIALS 0204C01 AND 0204C02 ON DRY ICE - place these in a Mr. Frosty and place the Mr. Frosty directly into the -80****

    When spin 5 is complete:
        i. ***aliquot platelet-poor plasma from the top ¾ (being sure not to disturb the lower ¼) of the ‘CPT Plasma’ (**#0201**) and ‘EDTA Plasma’ (**#0101**) tubes to parent aliquots***
        ii. It is a good idea to note the starting volume in **#0201** and **#0101** and decide when your stop point will be ***before*** you begin to aliquot - ie: if there are 8mL of plasma in **#0101** note that you will stop at the 2mL mark before you begin

    **‘CPT-Citrate Plasma’ (#0201) aliquots (ONLY first 3/4ths of plasma)**
        iii. 250 uL into 2 PCR tubes (**#0201T01 - T02**)
        iv. 100 uL into 6 eppendorf tubes (**#0201E01 - E06**)
        v. 200 µL into 5 eppendorf tubes (**#0201E7 - E11**)

      vi. Remaining volume to 3 “Reserve” eppendorf tubes (**#0201ER1 - ER3**).
      vii. List Reserve volumes used in inventory software
      viii. Store in self 4 > MITM actively filling boxes > 0201 box

   **‘EDTA Plasma’ (#0101) aliquots (ONLY first 3/4ths of plasma)**

      ix. 250 uL into 2 PCR tubes (**#0101T01 - T02**)
      x. 500 uL into 1 eppendorf tube (**#0101E01**)
      xi. 300 uL into 8 eppendorf tubes (**#0101E02 - E09**)
      xii. 100 µL into 13 eppendorf tubes (**#0101E10 - E22**)
      xiii. 200 uL into 10 eppendorf tubes (**#0101E23 - E32**)
      xiv. Remaining volume to 3 “Reserve” eppendorf tubes (**#0101ER1 - ER3**). (~1200 µL in reserve)
      xv. List Reserve volumes used in inventory software
      xvi. Store in self 4 > MITM actively filling boxes > 0101 box

32. Aliquot red blood cell buffy + pellets from EDTA collection tube to parent aliquots

   **‘EDTA Buffy + Pellet’ (0102) aliquot**

      i. From the pooled EDTA collection tubes, aliquot top 1 mL of remaining plasma/buffy layer + pellet to eppendorf tube (**#0102E01**)

   **‘EDTA Pellet’ (0103) aliquots**

      ii. Pellet will be viscous, so be aware of bubbles when pipetting. Be sure to change pipette tips frequently, especially if the tip becomes clogged or if blood touches the white filter in the pipette tip. From the pooled EDTA collection tube above, taking from the top of what’s in the tube & moving down, aliquot
         1. 1 mL of remaining pellet to 6 eppendorf tubes (**#0103E01 - E06**)
         2. Up to 1.5 mL remaining volume of pellet to 2 Reserve eppendorf tubes (**#0103ER1 - ER2**)
      iii. List Reserve volume in inventory software
      iv. Store in self 4 > MITM actively filling boxes > 0102 and 0103 box

33. Centrifuge PPT tube (**#04**) at 1100 RCF (g) for 10 minutes **(spin 6)**
      a. Once spin is done, this tube will be banked as is to shelf 3 promptly after spin is complete

34. Bank all PAXgene DNA (**#05**) & RNA (**#06**) tubes in -20°C (shelf 4, labeled rack) and update their locations in the inventory software
      a. Store the tubes upright in a wire rack (do NOT store in styrofoam trays as it may cause the tubes to crack)
      b. Transferred on Day 1 to -80°C (in shelf 3)

35. Bank all CPT, EDTA, & PPT aliquots in -80°C and update their locations in the inventory software (shelf 4 metal box rack)
    a. Ensure all caps tightly secureCPT PBMC cryovial aliquots **#0204C01 - CR1** must be put in a Mr. Frosty before going into the -80°C (shelf 4 Mr. Frosty) & transferred on Day 1 to LN2 storage across the hall (door code 245)

*****MAKE SURE ALL SAMPLES #01, #02, #17, #04, #05, #06, #07, #08, #09, #10, & #11 HAVE BEEN FULLY BANKED <u>BEFORE</u> MOVING ON TO URINE & SWEAT SAMPLES**

**~ OPTIONAL BREAK ~**

36. Pull out urine collection cup (**#12**) from 4°C and let warm just to room temperature
37. Aliquot sweat samples (**#15**)
    ‘Sweat’
        i. Aliquot 60 uL DNA/RNA shield media into a DNA LoBind 0.5 mL tube (**#1500D01**)
        ii. Aliquot 20 uL of sweat sample into 60 uL DNA/RNA shield in DNA in LoBind 0.5 mL tube and mix by pipetting up & down 5x (**#1500D01**)
        iii. Aliquot remaining volume of sweat sample aliquot into a reserve protein fLoBind 0.5 mL tube (**#1500LR1**)
        iv. List reserve volume in inventory software
38. Keep all sweat samples on ice until banked in -80°C (**#1500D01-LR1**)
    a. **Important to ensure protein viability!**
    b. Store in self 4 > MITM actively filling boxes > 1500 box
39. Once urine has warmed just to room temp, resuspend urine in urine collection cup (**#12**) using a 25 mL serological pipette
40. Aliquot urine samples (each comes from the urine collection cup)
    a. 40 mL of urine to 50 mL ‘urine’ Falcon tube (**#1200F01**)
    b. 6 mL of urine to 15 mL ‘urine’ Falcon tube (**#1200F02**)
    c. Move up to 15 mL of remaining volume of urine in cup to Reserve 15 mL tube (**#1200FR1**)
        i. List Reserve volume in inventory software
41. Bank all sweat & urine sample parent aliquots in -80°C and update their locations in the inventory software (shelf 3, 1200 drawer 1 for urine, 1500 box for sweat)

#### CLEAN UP:

1. Place all samples on ice!
2. Remove bleach waste and top up with water, leave in sink
    a. This has to sit for at least 20 mins before it can be discarded, so it’s best to do this now

3. Remove all trash/unnecessary materials from BSC (including pipettes)
4. Pre-empt BSC
5. Turn off centrifuge
6. Put cold packs back in -20
7. Bank the samples at this point
    a. **Ensure there is congruence between where the samples are put in the -80 and where they are moved in the inventory system!**
    b. Delete #01, 02, 12, 13, 14, 15 and 17 from collection tubes in inventory system
    c. Delete #0101, 0201, 0204, 12 petri, any unfilled sample tubes from biobanking in inventory system
    d. Select samples by checking the box next to each sample in the inventory browser tab
    e. Move them by clicking “sample actions” > “move” and then navigating to the appropriate storage place
        i. If you cannot remember where a certain sample should be stored, go to the part of the protocol that discusses that sample and it should be listed there
    f. Making a new box:
        i. Get new cryobox from cabinet at the other end of lab
        ii. Click orange “add” button on appropriate storage container/shelf in the inventory browser tab > add box
        iii. Name the box “MITM XXXX Box #” for the appropriate sample series
            1. Ex: “MITM 0201 Box 23” for the 23rd box of 0201 aliquots
    g. Moving full boxes in the inventory system:
        i. After you have made a new box, move the full box from the “MITM actively filling boxes” rack in shelf 4 to the appropriate location on shelf 1 or 2 (do this for the actual box in the freezer and also in the inventory system)
        ii. Drag and drop full boxes to the appropriate place in the inventory browser side bar
8. Discard regular ice/return dry ice
9. Wipe/ethanol/UV BSC
10. Drain/biohazard bleached waste in sink after 20 mins has passed
11. Ensure all materials have been returned to their place
    a. PBS and Bambanker in 4C fridge
    b. Serological pipette aids back on chargers
    c. PROT1 stabilizer and DNA/RNA shield in the cabinet above the cell culture bench
    d. Laptop plugged into charger
12. **Ensure all sample coolers are empty before leaving (everything banked properly)**
13. **Ensure the BSC UV is turned off before leaving (after it has been on for at least 10 minutes)**

#### ***Day 1 - Move PAXgene DNA & RNA tubes to -80°C and Move CPT PBMC Cryovials to LN2, & Finish TruDiagnostic test***

1. Move all PAXgene DNA (**#05**) & RNA00 (**#06**) tubes from -20°C to -80°C and update their locations in the inventory software (shelf 3)
   a. Store the tubes upright in a wire rack (do NOT store in styrofoam trays as it may cause the tubes to crack)
2. Remove all cryovial aliquots from Mr. Frostys in -80°C and bank all of the CPT PBMC (Citrate) cryovial aliquots (**#0204C01 - CR1**) in LN2 storage in sleeve 5 across the hall (door code 245) and update their locations in the inventory software
3. Finish TruDiagnostic test (**#0105A01**)
   a. Once the spot is dry, fold the card over along the perforated edge to protect the blood spot (DO NOT FOLD THE BLOOD SPOT), and transfer the blood spot to the biohazard bag (provided in the kit). Seal the bag and place it inside the provided prepaid envelope (provided in the kit)
   b. Seal the envelope with tape
   c. Mail the blood spot card via any USPS dropbox (prefer the one in the lobby of 16/56 near the vending machines
   d. Update the google sheet titled “TruDiagnostic Barcodes Deidentified” with the catalog # **(that should have been added to the biobanking notes google doc for each participant!)**, sex, DOB **(FORMAT AS MM/01/YYYY, ONLY include the participant’s true month and year of birth, NOT day)**, date of sample collection and date the sample was mailed for each participant. Sex and DOB can be found for each participant from RedCap under the participants CCTR registration form. This information is required for TruDiagnostic to run their analysis.

#### ***Any Day 1-14 - Orasure Biobanking (1 spin total)***

1. Print off labels for the orasures
   a. Import samples from sample list in the inventory system
   b. Use the “orasure biobanking labels” tab of the MITM codes and labels sheet for each participant
2. Spray in biohazard bag, PCR tubes, orasure centrifuge tubes, labels, tube rack
3. Label Orasure centrifuge tubes with participant ID **(allow ~1 hour for tubes to dry!!)**
4. Collect Orasure collection tubes (**#10**) from the Orasure box in the 4°C fridge (Orasure collection tubes can be kept at 4°C for up to 2 weeks) - bring into the BSC hood sterile
5. In the BSC, turn Orasure collection tube (**#10**) upside down, and use your thumb mto break off the pointed tip away from you
6. Snugly connect centrifuge tube on top of collection tube (inverted) and then turn the connected tubes rightside up to allow specimen collection to flow into the larger tube
7. Centrifuge the OraSure collection tube (**#10**) at 1500 RCF (g) x 8 minutes

8. Aliquot ‘OraSure Saliva’
   a. ‘OraSure Saliva’ aliquots
      i. 100 µL into 2 PCR tubes (**#1000T01 - T02**)
      ii. 500 µL into 2 eppendorf tubes (**#1000E01 - E02**)
      iii. Up to 1.5 mL remaining volume to 1 Reserve eppendorf tube (**#1000ER1**)
      iv. List Reserve volume in inventory software
      v. Store in self 4 > MITM actively filling boxes > 1000 box
9. Bank all Orasure saliva sample parent aliquots in -80°C and update their locations in the inventory software

#### ***Any Day - Salivette Biobanking (1 spin total)***

1. Let Salivette thaw to 4°C
2. Centrifuge Salivette collection tube (**#11**) at 1500 RCF (g) x 8 min **(Spin 1)**
3. Aliquot saliva from Salivette collection tube to parent aliquots
      i. 100 µL into 2 PCR tubes (**#1100T01 - T02**)
      ii. 500 µL into 2 eppendorf tubes (**#1100E01 - E02**)
      iii. Up to 1.5 mL remaining volume to 1 Reserve eppendorf tube (**#1100ER1**)
      iv. List Reserve volume in inventory software
4. Bank all Salivette sample aliquots in -80°C and update their locations in the inventory software

#### ***SST (tube 13) day 0 Biobanking (1/21/2025)***

1. Leave SST tube for 2 hours at room temperature (allows clotting)
2. Aliquot serum from top down and avoid the clot
