## Supplemental Table for "MIT MAESTRO Study Protocol and Biobank Development: A High-Dimensional, Multimodal Observational Study of Long COVID and Lyme Disease with Cross-Sectional and Longitudinal Assessments"

### Supplemental Tables

#### Supplemental Table 1. Study Surveys and Patient-Reported Outcome Instruments

| Self-Reported Survey | Acronym | Area of Assessment | References |
| --- | --- | --- | --- |
| Patient-Reported Outcomes Measurement Information System Cognitive Function v2.0, Short Form 8a | PROMIS Cognitive Function v2.0 Short Form 8a | Self-reported cognitive function | Lai et al., 2014 [109]; Henneghan et al., 2023 [110] |
| Brain Injury Vision Symptom Survey | BIVSS | Visual and reading symptoms associated with neurological or brain injury | Laukkanen et al., 2017 [111] |
| Fatigue Severity Scale (9-item) | FSS-9 | Overall fatigue severity and functional interference | Krupp et al., 1989 [112]; Kleinman et al., 2000 [113]; Ottonello et al., 2016 [114] |
| Energy Index Point Score (adapted) | EIPS | Functional capacity and activity level | Lerner et al., 2008 [121] |
| Generalized Anxiety Disorder-7 | GAD-7 | Generalized anxiety symptom severity | Spitzer et al., 2006 [115] |
| Patient Health Questionnaire-2 | PHQ-2 | Depression screening | Kroenke et al., 2003 [116] |
| Functional Capacity Questionnaire-27[a] | FUNCAP-27 | Functional capacity across daily activities | Sommerfelt et al., 2024 [117] |
| Composite Autonomic Symptom Score-31[a] | COMPASS-31 | Autonomic nervous system symptom frequency and severity | Sletten et al., 2012 [118] |
| Core Thrive Items | Thrive | Health-related quality of life, mood, symptoms, and physical and emotional functioning | Wicks et al., 2019 [86] |
| DePaul Symptom Questionnaire-Post-Exertional Malaise | DSQ-PEM | Post-exertional malaise frequency, severity, and duration | Cotler et al., 2018 [119] |
| Medical Research Council Dyspnea Scale | MRC | Activity-related breathlessness (dyspnea) | Bestall et al., 1999 [120] |
| Five-Part Questionnaire[b] | 5PQ | Self-reported current and historical generalized joint hypermobility | Hakim and Grahame, 2003 [92] |
| Alden Scientific Day-of-Blood-Draw Questionnaire[b] | Day-of-Draw | Wake time, prior-night sleep hours, morning refreshment, 6-hour physical activity, 6-hour food intake, and draw timestamp | Adapted by Alden Scientific from DigitalMe (Okun and Wicks, 2018 [87]) |
| Current Symptoms and Review of Systems | N/A | Multisystem current symptoms, pain, fatigue, and daily function | Developed for MAESTRO* |
| Past Medical History | N/A | Medical, surgical, and social histories; allergies and environmental sensitivities | Developed for MAESTRO* |
| COVID-19 Vaccine, Exposure, and Illness Details | N/A | Vaccination, infection, treatment, and symptom histories | Developed for MAESTRO* |

| Self-Reported Survey | Acronym | Area of Assessment | References |
|---|---|---|---|
| Tick Exposure and Lyme Disease Details | N/A | Tick exposure, testing, diagnosis, treatment, and illness course | Developed for MAESTRO* |

a. Added via mid-study protocol amendment (see Table 4, Study Challenges and Limitations, for details).
b. Administered during in-person visits (baseline and repeat in-person subset).

*. Watermarked copies of MAESTRO questionnaires incorporating study-developed items alongside licensed instruments are provided in Supplemental Document 1, subject to permissions.

#### Supplemental Table 2.1. Illustrative Example Participant Samples (without cohort unblinding)*

| Example | Illustrative Visit Description | Sample Description | REDCap ID Format | Biobank ID Format | Illustrative Date | Sample Code |
|---|---|---|---|---|---|---|
| Example 1 | Participant #1, Visit 1 (Baseline) | Blood EDTA Plasma, Eppendorf Aliquot #1 | P001-[CC]1 | MITM[##]P001V1 | 03/27/2023 | 0101E01 |
| Example 2 | Participant #2, Visit 1 (Baseline) | Urine, Falcon Tube Aliquot #2 | P002-[CC]1 | MITM[##]P002V1 | 03/08/2023 | 1200F02 |
| Example 3 | Participant #3, Visit 2 (6-Month) | Blood PAXgene DNA Collection Tube | P003-[CC]1 | MITM[##]P003V2 | 09/15/2024 | 05 |
| Example 4 | Participant #5, Visit 1 (Baseline) | Daughter Eppendorf #2 from CPT-Citrate Plasma Aliquot #1 | P005-[CC]2 | MITM[##]P005V1 | 04/08/2023 | 0201E01AE02 |

* . To preserve blinding prior to outcome testing, specific internal cohort letter prefixes ([CC]) and two-digit numeric cohort codes ([##]) are withheld from this public protocol.

#### Supplemental Table 2.2. Sample Label Code Key (without cohort unblinding)

| Category | Code Dimension | Codes and Values |
|---|---|---|
| **Study** | Study Abbreviation | MITM = MIT MAESTRO |
| **Cohort** | Two-Digit Cohort Code ([##]) | Internal two-digit codes distinguish study arms, pilot/overlap flags, and plate batch-effect replicates during biobanking; the specific numeric-to-cohort key is withheld from this public protocol and stripped or recoded prior to blinded analytical release |
| **Participant & Visit** | Sequential ID & Visit | P001, P002, ...; V1 = Visit 1 (Baseline), V2 = Visit 2 (6-Month), V3 = Visit 3 (12-Month) |
| **Collected Sample Type** | Type Code (01-18) | 01 = Blood EDTA 10 mL (#1 and #2); 02 = Blood CPT-Citrate; 03 = Blood CPT-Na Heparin (early arm); 04 = Blood PPT; 05 = Blood PAXgene DNA; 06 = Blood PAXgene RNA; 07 = Throat Swab; 08 = Vaginal Swab (Dry); 09 = Vaginal Swab (+Media); 10 = Saliva OraSure; 11 = Saliva Salivette; 12 = Urine; 13 = SST; 14 = CBC + Diff; 15 = Sweat; 16 = Microneedle Patch (unused); 17 = Blood Li Heparin; 18 = Rectal Swab |
| **Blood Sample Subtype** | Subtype Code (00-08) | 00 = N/A (non-blood or unfractionated tube); 01 = Plasma; 02 = Buffy + Pellet; 03 = Pellet; 04 = PBMCs; 05 = Whole Blood; 06 = Pre-Hard-Spin Plasma; 07 = Whole Blood + PROT1 Stabilizer; 08 = Serum |
| **Parent Aliquot** | Container Letter & Number | E = Eppendorf; C = Cryovial; F = Falcon Tube; P = Plate; T = PCR Tube; S = Slide; D = DNA LoBind 0.5 mL; L = Protein LoBind 0.5 mL; A = Chemical Hood Aliquot; Y = Spot Card; numbered 00-99 or R1-R3 (Reserve) |

| Category | Code Dimension | Codes and Values |
| --- | --- | --- |
| **Daughter Aliquot** | Suffix Code | A + Container Letter (E, C, F, P, T) + Number (`00-99` or `R1`) appended to parent aliquot code |

**Supplemental Table 3. Day 0 Collection Tube Labels Per Participant**

For each participant, the following is completed. Entering information in section #1 will autopopulate section #2

| #1 | Enter the following information: | | | | |
|---|---|---|---|---|---|
| | Study | Cohort | Participant | Visit | Date |
| | MITM | 01 | P000 | V1 | 01/01/2025 |

| #2 | Copy the following columns & paste into inventory software: | | | |
|---|---|---|---|---|
| | Name | Participant Identifier | Sample | Date |
| | MITM01P000V1 01 | MITM01P000V1 | 01 | 01/01/2025 |
| | MITM01P000V1 01 | MITM01P000V1 | 01 | 01/01/2025 |
| | MITM01P000V1 02 | MITM01P000V1 | 02 | 01/01/2025 |
| | MITM01P000V1 17 | MITM01P000V1 | 17 | 01/01/2025 |
| | MITM01P000V1 04 | MITM01P000V1 | 04 | 01/01/2025 |
| | MITM01P000V1 05 | MITM01P000V1 | 05 | 01/01/2025 |
| | MITM01P000V1 06 | MITM01P000V1 | 06 | 01/01/2025 |
| | MITM01P000V1 07 | MITM01P000V1 | 07 | 01/01/2025 |
| | MITM01P000V1 08 | MITM01P000V1 | 08 | 01/01/2025 |
| | MITM01P000V1 09 | MITM01P000V1 | 09 | 01/01/2025 |
| | MITM01P000V1 10 | MITM01P000V1 | 10 | 01/01/2025 |
| | MITM01P000V1 11 | MITM01P000V1 | 11 | 01/01/2025 |
| | MITM01P000V1 12 | MITM01P000V1 | 12 | 01/01/2025 |
| | MITM01P000V1 13 | MITM01P000V1 | 13 | 01/01/2025 |
| | MITM01P000V1 14 | MITM01P000V1 | 14 | 01/01/2025 |
| | MITM01P000V1 15 | MITM01P000V1 | 15 | 01/01/2025 |
| | MITM01P000V1 18 | MITM01P000V1 | 18 | 01/01/2025 |

### Supplemental Table 4. Day 0 Biobanking Tube Labels Per Participant

For each participant, the following is completed. Entering information in section #1 will autopopulate section #2

| #1 | Enter the following information: | | | | |
|---|---|---|---|---|---|
| | Study | Cohort | Participant | Visit | Date |
| | MITM | 01 | P000 | V1 | 01/01/2025 |

| #2 | Copy the following columns & paste into inventory software: | | | |
|---|---|---|---|---|
| | Name | Participant Identifier | Sample | Date |
| | MITM01P000V1 0101 | MITM01P000V1 | 0101 | 01/01/2025 |
| | MITM01P000V1 0105S01 | MITM01P000V1 | 0105S01 | 01/01/2025 |
| | MITM01P000V1 0105S02 | MITM01P000V1 | 0105S02 | 01/01/2025 |
| | MITM01P000V1 0105E01 | MITM01P000V1 | 0105E01 | 01/01/2025 |
| | MITM01P000V1 0105E02 | MITM01P000V1 | 0105E02 | 01/01/2025 |
| | MITM01P000V1 0105E03 | MITM01P000V1 | 0105E03 | 01/01/2025 |
| | MITM01P000V1 0105A01 | MITM01P000V1 | 0105A01 | 01/01/2025 |
| | MITM01P000V1 0106E01 | MITM01P000V1 | 0106E01 | 01/01/2025 |
| | MITM01P000V1 0106E02 | MITM01P000V1 | 0106E02 | 01/01/2025 |
| | MITM01P000V1 0101T01 | MITM01P000V1 | 0101T01 | 01/01/2025 |
| | MITM01P000V1 0101T02 | MITM01P000V1 | 0101T02 | 01/01/2025 |
| | MITM01P000V1 0101E01 | MITM01P000V1 | 0101E01 | 01/01/2025 |
| | MITM01P000V1 0101E02 | MITM01P000V1 | 0101E02 | 01/01/2025 |
| | MITM01P000V1 0101E03 | MITM01P000V1 | 0101E03 | 01/01/2025 |
| | MITM01P000V1 0101E04 | MITM01P000V1 | 0101E04 | 01/01/2025 |
| | MITM01P000V1 0101E05 | MITM01P000V1 | 0101E05 | 01/01/2025 |
| | MITM01P000V1 0101E06 | MITM01P000V1 | 0101E06 | 01/01/2025 |
| | MITM01P000V1 0101E07 | MITM01P000V1 | 0101E07 | 01/01/2025 |
| | MITM01P000V1 0101E08 | MITM01P000V1 | 0101E08 | 01/01/2025 |
| | MITM01P000V1 0101E09 | MITM01P000V1 | 0101E09 | 01/01/2025 |
| | MITM01P000V1 0101E10 | MITM01P000V1 | 0101E10 | 01/01/2025 |
| | MITM01P000V1 0101E11 | MITM01P000V1 | 0101E11 | 01/01/2025 |
| | MITM01P000V1 0101E12 | MITM01P000V1 | 0101E12 | 01/01/2025 |

| | | | |
|---|---|---|---|
| MITM01P000V1 0101E13 | MITM01P000V1 | 0101E13 | 01/01/2025 |
| MITM01P000V1 0101E14 | MITM01P000V1 | 0101E14 | 01/01/2025 |
| MITM01P000V1 0101E15 | MITM01P000V1 | 0101E15 | 01/01/2025 |
| MITM01P000V1 0101E16 | MITM01P000V1 | 0101E16 | 01/01/2025 |
| MITM01P000V1 0101E17 | MITM01P000V1 | 0101E17 | 01/01/2025 |
| MITM01P000V1 0101E18 | MITM01P000V1 | 0101E18 | 01/01/2025 |
| MITM01P000V1 0101E19 | MITM01P000V1 | 0101E19 | 01/01/2025 |
| MITM01P000V1 0101E20 | MITM01P000V1 | 0101E20 | 01/01/2025 |
| MITM01P000V1 0101E21 | MITM01P000V1 | 0101E21 | 01/01/2025 |
| MITM01P000V1 0101E22 | MITM01P000V1 | 0101E22 | 01/01/2025 |
| MITM01P000V1 0101E23 | MITM01P000V1 | 0101E23 | 01/01/2025 |
| MITM01P000V1 0101E24 | MITM01P000V1 | 0101E24 | 01/01/2025 |
| MITM01P000V1 0101E25 | MITM01P000V1 | 0101E25 | 01/01/2025 |
| MITM01P000V1 0101E26 | MITM01P000V1 | 0101E26 | 01/01/2025 |
| MITM01P000V1 0101E27 | MITM01P000V1 | 0101E27 | 01/01/2025 |
| MITM01P000V1 0101E28 | MITM01P000V1 | 0101E28 | 01/01/2025 |
| MITM01P000V1 0101E29 | MITM01P000V1 | 0101E29 | 01/01/2025 |
| MITM01P000V1 0101E30 | MITM01P000V1 | 0101E30 | 01/01/2025 |
| MITM01P000V1 0101E31 | MITM01P000V1 | 0101E31 | 01/01/2025 |
| MITM01P000V1 0101E32 | MITM01P000V1 | 0101E32 | 01/01/2025 |
| MITM01P000V1 0101ER1 | MITM01P000V1 | 0101ER1 | 01/01/2025 |
| MITM01P000V1 0101ER2 | MITM01P000V1 | 0101ER2 | 01/01/2025 |
| MITM01P000V1 0101ER3 | MITM01P000V1 | 0101ER3 | 01/01/2025 |
| MITM01P000V1 0102E01 | MITM01P000V1 | 0102E01 | 01/01/2025 |
| MITM01P000V1 0103E01 | MITM01P000V1 | 0103E01 | 01/01/2025 |
| MITM01P000V1 0103E02 | MITM01P000V1 | 0103E02 | 01/01/2025 |
| MITM01P000V1 0103E03 | MITM01P000V1 | 0103E03 | 01/01/2025 |
| MITM01P000V1 0103E04 | MITM01P000V1 | 0103E04 | 01/01/2025 |
| MITM01P000V1 0103E05 | MITM01P000V1 | 0103E05 | 01/01/2025 |
| MITM01P000V1 0103E06 | MITM01P000V1 | 0103E06 | 01/01/2025 |
| MITM01P000V1 0103ER1 | MITM01P000V1 | 0103ER1 | 01/01/2025 |
| MITM01P000V1 0103ER2 | MITM01P000V1 | 0103ER2 | 01/01/2025 |
| MITM01P000V1 0201 | MITM01P000V1 | 0201 | 01/01/2025 |
| MITM01P000V1 0204 | MITM01P000V1 | 0204 | 01/01/2025 |
| MITM01P000V1 0201T01 | MITM01P000V1 | 0201T01 | 01/01/2025 |

| | | | |
| --- | --- | --- | --- |
| MITM01P000V1 0201T02 | MITM01P000V1 | 0201T02 | 01/01/2025 |
| MITM01P000V1 0201E01 | MITM01P000V1 | 0201E01 | 01/01/2025 |
| MITM01P000V1 0201E02 | MITM01P000V1 | 0201E02 | 01/01/2025 |
| MITM01P000V1 0201E03 | MITM01P000V1 | 0201E03 | 01/01/2025 |
| MITM01P000V1 0201E04 | MITM01P000V1 | 0201E04 | 01/01/2025 |
| MITM01P000V1 0201E05 | MITM01P000V1 | 0201E05 | 01/01/2025 |
| MITM01P000V1 0201E06 | MITM01P000V1 | 0201E06 | 01/01/2025 |
| MITM01P000V1 0201E07 | MITM01P000V1 | 0201E07 | 01/01/2025 |
| MITM01P000V1 0201E08 | MITM01P000V1 | 0201E08 | 01/01/2025 |
| MITM01P000V1 0201E09 | MITM01P000V1 | 0201E09 | 01/01/2025 |
| MITM01P000V1 0201E10 | MITM01P000V1 | 0201E10 | 01/01/2025 |
| MITM01P000V1 0201E11 | MITM01P000V1 | 0201E11 | 01/01/2025 |
| MITM01P000V1 0201ER1 | MITM01P000V1 | 0201ER1 | 01/01/2025 |
| MITM01P000V1 0201ER2 | MITM01P000V1 | 0201ER2 | 01/01/2025 |
| MITM01P000V1 0201ER3 | MITM01P000V1 | 0201ER3 | 01/01/2025 |
| MITM01P000V1 0204C01 | MITM01P000V1 | 0204C01 | 01/01/2025 |
| MITM01P000V1 0204C02 | MITM01P000V1 | 0204C02 | 01/01/2025 |
| MITM01P000V1 1707C01 | MITM01P000V1 | 1707C01 | 01/01/2025 |
| MITM01P000V1 1707C02 | MITM01P000V1 | 1707C02 | 01/01/2025 |
| MITM01P000V1 1705C03 | MITM01P000V1 | 1705C03 | 01/01/2025 |
| MITM01P000V1 1705C04 | MITM01P000V1 | 1705C04 | 01/01/2025 |
| MITM01P000V1 1701E01 | MITM01P000V1 | 1701E01 | 01/01/2025 |
| MITM01P000V1 1701E02 | MITM01P000V1 | 1701E02 | 01/01/2025 |
| MITM01P000V1 1701E03 | MITM01P000V1 | 1701E03 | 01/01/2025 |
| MITM01P000V1 1701E04 | MITM01P000V1 | 1701E04 | 01/01/2025 |
| MITM01P000V1 1701E05 | MITM01P000V1 | 1701E05 | 01/01/2025 |
| MITM01P000V1 1701E06 | MITM01P000V1 | 1701E06 | 01/01/2025 |
| MITM01P000V1 1701E07 | MITM01P000V1 | 1701E07 | 01/01/2025 |
| MITM01P000V1 1701E08 | MITM01P000V1 | 1701E08 | 01/01/2025 |
| MITM01P000V1 1701ER1 | MITM01P000V1 | 1701ER1 | 01/01/2025 |
| MITM01P000V1 1701ER2 | MITM01P000V1 | 1701ER2 | 01/01/2025 |
| MITM01P000V1 1500D01 | MITM01P000V1 | 1500D01 | 01/01/2025 |
| MITM01P000V1 1500LR1 | MITM01P000V1 | 1500LR1 | 01/01/2025 |
| MITM01P000V1 1200F01 | MITM01P000V1 | 1200F01 | 01/01/2025 |
| MITM01P000V1 1200F02 | MITM01P000V1 | 1200F02 | 01/01/2025 |

| | | | |
|---|---|---|---|
| MITM01P000V1 1200FR1 | MITM01P000V1 | 1200FR1 | 01/01/2025 |

### Supplemental table 5. Day 0-14 Orasure Biobanking Tube Labels Per Participant

For each participant, the following is completed. Entering information in section #1 will autopopulate section #2

| #1 | Enter the following information: | | | | |
| --- | --- | --- | --- | --- | --- |
| | Study | Cohort | Participant | Visit | Date |
| | MITM | 01 | P000 | V1 | 01/01/2025 |

| #2 | Copy the following columns & paste into inventory software: | | | |
| --- | --- | --- | --- | --- |
| | Name | Participant Identifier | Sample | Date |
| | MITM01P000V1 1000T01 | MITM01P000V1 | 1000T01 | 01/01/2025 |
| | MITM01P000V1 1000T02 | MITM01P000V1 | 1000T02 | 01/01/2025 |
| | MITM01P000V1 1000E01 | MITM01P000V1 | 1000E01 | 01/01/2025 |
| | MITM01P000V1 1000E02 | MITM01P000V1 | 1000E02 | 01/01/2025 |
| | MITM01P000V1 1000ER1 | MITM01P000V1 | 1000ER1 | 01/01/2025 |

### Supplemental Table 6. Additional Samples Banked

| **Additional Samples Banked** | | |
| --- | --- | --- |
| **Sample name** | **Sample type** | **Volume (mL)** |
| 0101E05 | EDTA plasma | 0.300 |
| 0101E07 | EDTA plasma | 0.300 |
| 0101E08 | EDTA plasma | 0.300 |
| 0101E09 | EDTA plasma | 0.300 |
| 0101E10 | EDTA plasma | 0.1 (previously 0.3) |
| 0101E17 | EDTA plasma | 0.100 |
| 0101E18 | EDTA plasma | 0.100 |
| 0101E19 | EDTA plasma | 0.100 |
| 0101E20 | EDTA plasma | 0.100 |
| 0101E23 | EDTA plasma | 0.200 |
| 0101E24 | EDTA plasma | 0.200 |
| 0101E25 | EDTA plasma | 0.200 |
| 0101E26 | EDTA plasma | 0.200 |
| 0101E27 | EDTA plasma | 0.200 |
| 0101E28 | EDTA plasma | 0.200 |
| 0101E29 | EDTA plasma | 0.200 |
| 0101E30 | EDTA plasma | 0.200 |
| 0101E31 | EDTA plasma | 0.200 |
| 0101E32 | EDTA plasma | 0.200 |
| 0101ER1 | EDTA plasma | n/a |
| 0101ER2 | EDTA plasma | n/a |
| 0101ER3 | EDTA plasma | n/a |
| 0103E04 | EDTA pellet | 1.000 |
| 0103E05 | EDTA pellet | 1.000 |
| 0103E06 | EDTA pellet | 1.000 |
| 0103ER1 | EDTA pellet | n/a |
| 0103ER2 | EDTA pellet | n/a |

| | | |
|---:|---:|---:|
| 0201E05 | CPT plasma | 0.100 |
| 0201E06 | CPT plasma | 0.100 |
| 0201E07 | CPT plasma | 0.200 |
| 0201E08 | CPT plasma | 0.200 |
| 0201E09 | CPT plasma | 0.200 |
| 0201E10 | CPT plasma | 0.200 |
| 0201E11 | CPT plasma | 0.200 |
| 0201ER1 | CPT plasma | n/a |
| 0201ER2 | CPT plasma | n/a |
| 0201ER3 | CPT plasma | n/a |
| 04 | Blood PPT | n/a |
| 1000E02 | Orasure | 0.500 |
| 1000ER1 | Orasure | n/a |
| 1200F02 | Urine | 6.000 |
| 1705C03 (1707C03) | Blood Li Heparin Whole blood | 0.500 |
| 1705C04 (1707C04) | Blood Li Heparin Whole blood | 0.500 |
| 1701E07 | Blood Li Heparin plasma | 0.100 |
| 1701E08 | Blood Li Heparin plasma | 0.100 |
| 1701ER1 | Blood Li Heparin plasma | n/a |
| 1701ER2 | Blood Li Heparin plasma | n/a |

**Abbreviations:** EDTA - ethylenediaminetetraacetic acid; CPT - cell preparation tube; PPT - plasma preparation tube; Li - Lithium.
